# Multimodal modC enabled plasma ctDNA detection of residual disease in early stage triple negative breast cancer

**DOI:** 10.64898/2026.12.18.26370666

**Authors:** Elena Zaikova, Armaghan Sarvar, Esther Kong, Benjamin Furman, Viviana Cerda, Matthew Cho, Jay Tan, Kaylee Li, Auden Hafezi, Kelly Zhang, Jenna Epp, Tina Hsu, Eric Lee, Daniel Lai, Avery McGuinness, Benoit Prevost-Potvin, Joseph Micla, Amelia Richter, Ciara O’Flanagan, Jenice Dumlao, Sanna Bhayana, Alissa Gama, Bita Mojtahedzadeh, Cristina Flores, Caroline Lohrisch, Christine Simmons, Tamara Shenkier, Amirrtha Srikanthan, Diego Villa, Anagha Gurjal, Jeffrey Sulpher, Sara Taylor, Sarah Roberts, Vanessa Bernstein, Angela Chan, Zahi Mitri, Wendie den Brok, B-PRECISE Clinical Investigators, Karen Gelmon, Samuel Aparicio

## Abstract

Accurate detection of minimal residual disease (MRD) in triple-negative breast cancer (TNBC) remains a critical clinical challenge due to low circulating tumour DNA (ctDNA) abundance in post-treatment plasma. Here, we integrate genomic and whole-genome 5-methylcytosine (5mC) and 5-hydroxymethylcytosine (5hmC) profiling across tumours and 247 longitudinal plasma samples from 106 early-stage TNBC participants receiving adjuvant or neoadjuvant therapy, developing MOD-SQUARES, a cohort-referenced, tumour-agnostic cell-free DNA deconvolution framework. Both 5mC and 5hmC demonstrated higher sensitivity than tumour-informed genomic methods, however, 5hmC signal showed smaller shifts and non-significant survival separation, while 5mC strongly predicted recurrence-free survival (*p* < 0.0001), detecting ctDNA down to a 0.006 estimated tumour fractions and extending mean matched-sample lead time up to threefold. Integrating high-specificity private mutations, copy-number allelic imbalance, and 5mC deconvolution outperformed single-modality approaches (F1 = 0.75; 0.73 sensitivity; 0.78 specificity) by capturing complementary subsets of participants and yielded a 9.4-month mean relapse lead time and strong recurrence-free survival association (*p* < 0.0001). Post-treatment ctDNA positivity was prognostic of recurrence regardless of pathologic complete response, and was restricted to immune-cold tumours. We conclude that while single-sample 5mC profiling outperformed individual comparators, optimal MRD detection to guide adjuvant intervention requires integrating multiple genome-wide modalities.

## Introduction

Triple-negative breast cancer (TNBC) accounts for approximately 10-20% of all breast cancers and carries a worse prognosis than other subtypes due to its aggressive biology, early recurrence risk, and lack of estrogen, progesterone, and HER2 receptors for targeted therapy^1,2^. As most TNBC recurrences occur within five years of completing primary treatment, identifying patients at high risk of relapse remains a critical clinical priority to guide post-treatment surveillance and adjuvant intervention. Recurrence is often driven by minimal residual disease (MRD) that persists after therapy below the detection limit of clinical imaging. Liquid biopsy offers a minimally invasive approach to monitor MRD, as circulating tumour DNA (ctDNA) captures the genomic and epigenomic landscape of originating tumour cells—including point mutations, indels, copy-number alterations, structural rearrangements, and DNA modifications. However, detecting ctDNA in plasma remains challenging because tumour-derived molecules represent a tiny fraction of total cell-free DNA (cfDNA) in the post-treatment setting. To overcome low ctDNA abundance, genome-wide signal integration via plasma whole-genome profiling has emerged as a powerful strategy to improve signal recovery. While tumour-informed tracking of individual-specific single-nucleotide variants (SNVs) offers high specificity^3^, sensitivity is constrained in low shedding tumours or cancers with modest SNV burdens. TNBC is driven by widespread chromosomal instability and aneuploidy rather than high SNV loads^4^, providing broad genomic regions of allelic imbalance that increase signal opportunities per cfDNA molecule. Within the machine-learning-guided WGS platform MRD-EDGE, the copy-number module (MRD-EDGE^CNV^) utilizes this biology using a B-allele frequency (BAF) allelic imbalance classifier to detect residual disease even at low aneuploidy burdens^5^.

Beyond genomic alterations, epigenomic cfDNA signatures reflect tissue of origin and provide an orthogonal, high-density feature space to distinguish tumour-derived DNA from the non-tumour background^6–9^. Specifically, 5-methylcytosine (5mC) and its oxidized derivative, 5-hydroxymethylcytosine (5hmC), which marks active DNA demethylation and distinct gene-regulatory states, exhibit widespread, cancer-specific distributions across thousands of loci^10,11^. Although tumour-agnostic methylation assays achieve high specificity for predicting breast cancer recurrence, sensitivity remains variable across subtypes^12^. Six-letter whole-genome sequencing (modC-WGS) simultaneously resolves genetic sequence, 5mC, and 5hmC from single DNA molecules across ∼28 million CpG sites without bisulfite degradation or separate conversion workflows^10,13–15^. Coupling genome-wide modification profiles with reference-based deconvolution—which infers cfDNA cellular composition from known reference atlases^6,16^—enables tumour-agnostic ctDNA quantification without matched patient tumour sequencing. While non-negative least-squares (NNLS) deconvolution has been established for cfDNA tissue-of-origin inference and tumour fraction estimation using methylation signatures^6,17^, the utility of independently resolved 5mC and 5hmC profiles for reference-based deconvolution and post-treatment residual disease detection remains largely unexplored.

Here, we systematically evaluated genomic and epigenomic MRD detection after first-line therapy in early-stage TNBC using tumour-guided and tumour-independent approaches. Aligning with broader precision oncology efforts such as the pan-Canadian Marathon of Hope Cancer Centres Network (MOHCCN) initiative to integrate comprehensive molecular profiling and standardized clinical-genomic data into cancer care^18^, we paired matched tissue with longitudinal plasma sequencing. Alongside tumour-guided ctDNA detection using individual-specific mutation and copy number alterations, we developed a base MODification non-negative least SQUARES deconvolution method (MOD-SQUARES) that uses cohort-derived tumour and germline profiles reference to estimate ctDNA fractions without matched tumour samples. We assessed its ability to resolve low tumour fractions, predict recurrence, extend clinical lead time, and complement genomic MRD detection. Finally, we used methylation-based evolutionary inference to link tumour growth rates and evolutionary age with clinical characteristics and relapse.

## Results

### MODTNBC cohort characteristics and clinical outcomes

We set out to define, using whole genome and CpG modification sequencing enabled plasma genomics, the residual disease (RD) characteristics of triple negative breast cancer (TNBC) participants being treated with curative intent in first line therapy. We recruited an observational cohort (herein referred to as MODTNBC) of 106 individuals with biopsy-confirmed TNBC referred to the BC Cancer hospital system from January 2016 to November 2020. We excluded participants who had metastatic disease at presentation, as well as those who did not receive both chemotherapy and surgery. For each participant, we collected a tumour sample (primary biopsy or surgical block) as well as a matched germline normal sample at time of study enrolment (Fig. 1a). The median interval between treatment end and first post-treatment sample was 2 months (Supplementary Fig. 1, Supplementary Table 1). The median follow-up time from diagnosis was 49 months for the entire cohort, with a shorter follow-up time of 40 months for participants with eventual recurrence, and 52 months for those without. This difference was due to the death of participants with recurrence.

**Fig. 1.**
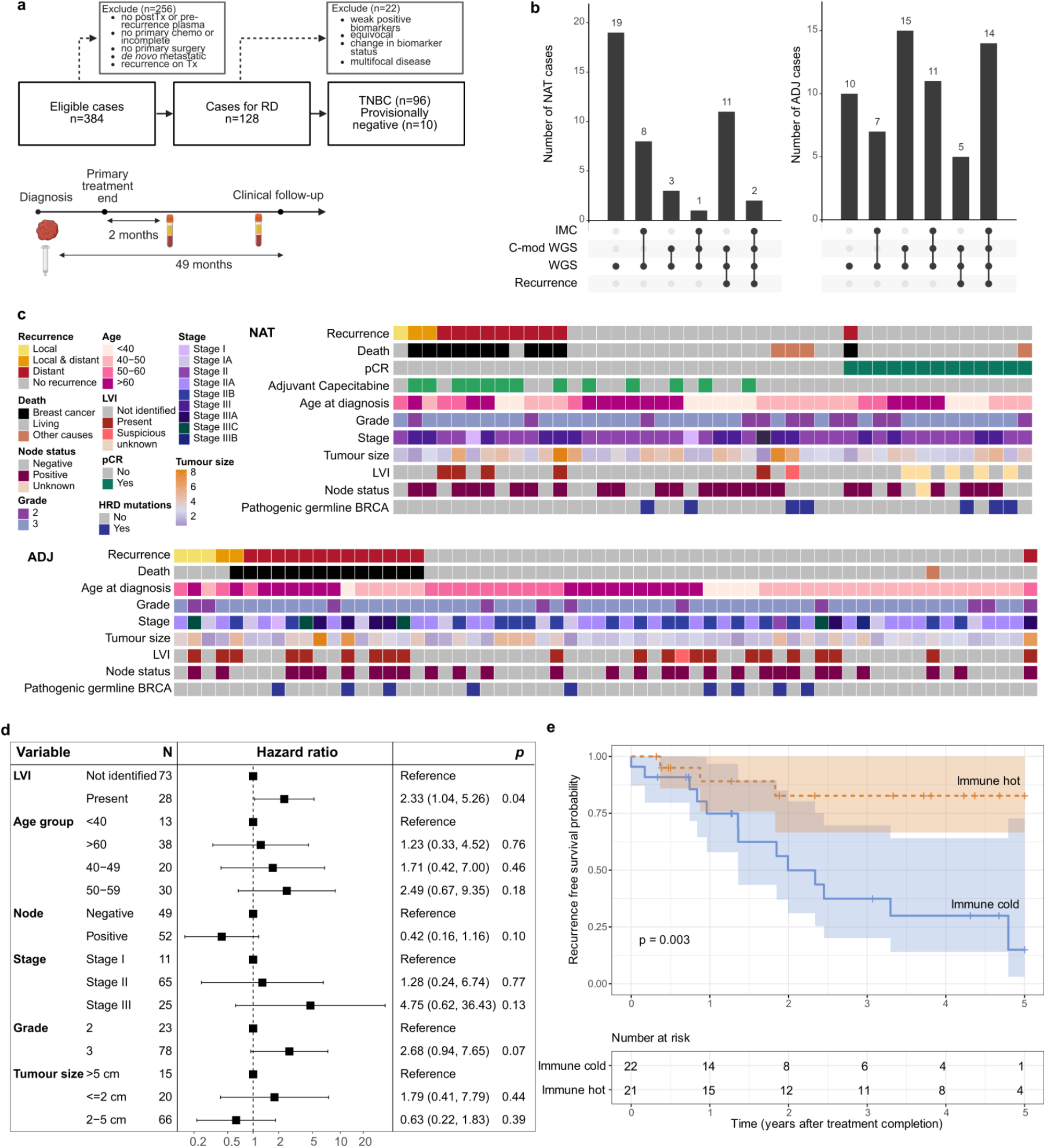
Clinical characteristics of the MODTNBC cohort. (a) Consort diagram and sample acquisition schema and length of follow-up for the cohort. (b) Distribution of sequencing and tumour characterization modalities of cohort samples from NAT and ADJ treatment arms. (c) Clinical characteristics of NAT and ADJ participant tumours. (d) Multivariable cox proportional hazards model of effect of clinical covariates on participant recurrence-free survival. (e) Immune hot tumour microenvironments are associated with better 5-year recurrence-free survival.

Treatment subgroups with the cohort comprised 44 individuals receiving neoadjuvant preoperative chemotherapy or in the perioperative setting (NAT), and 62 participants were treated with adjuvant chemotherapy (ADJ; Fig. 1b, Supplementary Table 2). We note that no participants received immunotherapy, as this was not standard of care at the time of cohort enrolment. The recurrence rate across the cohort was 30%, and did not differ between NAT and ADJ cases (Supplementary Fig. 2a, Supplementary Table 1). Among clinical characteristics, cancer stage and lymphatic vascular invasion (LVI) significantly differed between treatment arms, and cohort-wide analysis linked Stage I and III disease as well as LVI positivity to worse recurrence-free survival (RFS; Fig. 1d, Supplementary Fig. 2, Supplementary Note 1). Twenty-five of the 30 deaths in the cohort were attributed to breast cancer, and were all in participants with metastatic disease (Fig. 1c, Extended Fig. 1). The observation that 89% of participants with metastatic disease died highlights the need for early relapse and residual disease detection to identify participants with the highest risk of adverse outcomes who may benefit from further target directed therapy.

### Tumour subtypes and immune phenotypes

Clinical variables and tumour characteristics are important for both cancer progression and ctDNA shedding into the bloodstream. Consistent with TNBC rates, 57% of the total cohort (74% of evaluable tumours) were classified as basal or likely-basal (Fig. 1b), though this subtype was not associated with recurrence-free outcomes (Supplementary Fig. 2e). Additionally, while most MODTNBC tumours grouped into the TNBC-enriched METABRIC^19^ IntClust10 and IntClust4 subtypes, only 30% of basal tumours overlapped with IntClust10 (Extended Fig. 1, Supplementary Note 1). Pre-treatment biopsies from 43 participants—18 with recurrence and 25 without—were analyzed using imaging mass cytometry (IMC) to map the immune landscape (T-cells, B-cells, macrophages) and tumour proliferation markers (Ki-67). We defined the immune impact score (IIS) as the fraction of epithelial cells under direct spatial pressure from T-cells within a 30 μm distance, and dichotomized tumours into “immune-hot” or “immune-cold” based on the cohort median of this score. We found that an immune-cold microenvironment was strongly predictive of poor RFS (Fig. 1e) and encompassed 13 of 16 evaluated tumours that ultimately recurred (Supplementary Fig. 3). In alignment with standard of care, platinum-based therapy was given to 25% of NAT participants versus just one ADJ participant (Fig. 1c, Supplementary Table 1). For NAT participants, achieving a pathologic complete response (pCR) strongly improved RFS (Supplementary Fig. 2f), whereas subsequent adjuvant capecitabine provided no survival benefit for participants without pCR (Extended Fig. 1), with recurrences occurring in 5 of 7 basal and 2 of 4 non-basal IHC-subtyped tumours.

### The genomic landscape of MODTNBC tumours is dominated by HR deficiency signatures

We analyzed genomic alterations within MODTNBC by characterizing short (SNV and indels), copy number alterations (CNAs) and structural variant (SVs) and their associated mutational signatures. The mutational landscape mirrored that previously described in TNBC^19–21^. Briefly, the tumour mutational burden (TMB) was low across the cohort, with a mean of 1.75 and little difference in TMB and mutational distribution between recurrence and non-recurrence groups (Extended Fig. 2a, Supplementary Note 2). Focusing on the top 40 breast cancer “driver” genes^22^, and including ClinVar predicted pathogenic alterations in other genes, the most common alterations occurred within TP53 (73%), followed by mostly missense mutations in PIK3CA (10%) and KMT2C (8%), and RB1 (8%) with a mix of nonsense, splice site, and frameshift mutations (Fig. 2a). Mutational signature analysis revealed key background and DNA repair processes across the MODTNBC cohort (Extended Fig. 2, Supplementary Note 2).

**Fig. 2.**
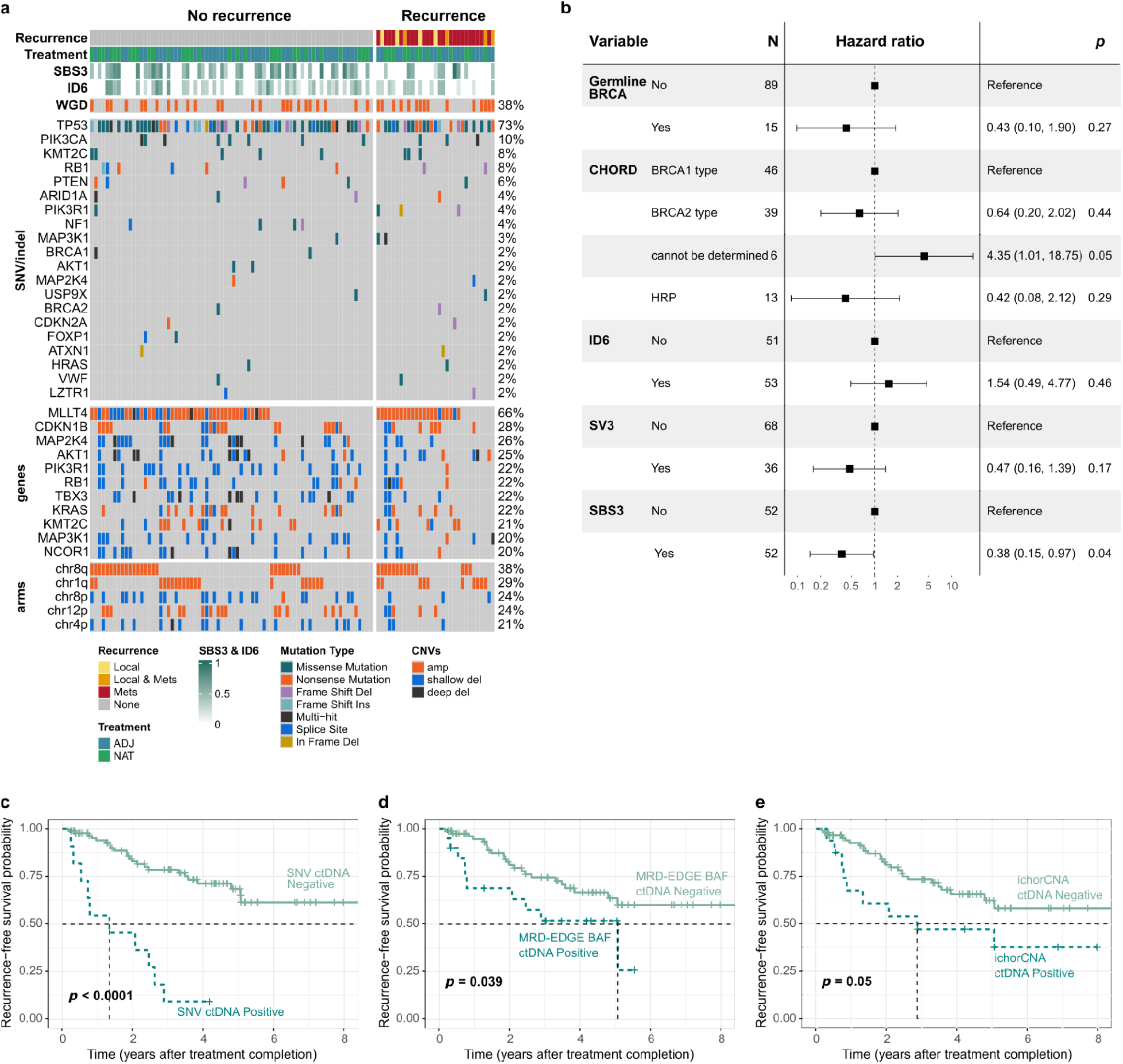
Genomic characteristics of participant tumours and ctDNA detection based on genomic features. (a) Oncoplot of somatic short and copy number variants in the TNBC cohort. (b) Risk plot showing associations (hazard ratio) between genomic and HRD-related features and recurrence-free survival. Recurrence-free survival of the MODTNBC cohort, faceted by ctDNA detection based on (c) SNV concordance with tumour samples, (d) MRD-EDGE^CNV^ BAF, and (e) ichorCNA.

As anticipated from the biology of TNBC^23–26^, homologous recombination deficiency (HRD) is a dominant genomic phenotype in this cohort. The HRD signature SBS3 showed the highest median non-zero exposure among SBS signatures (55%) and followed a clear bimodal distribution, with participants showing either 0% exposure (53/105) or a median exposure of 56% (52/105). The indel HRD signature ID6 appeared at a comparable prevalence (54/105; median non-zero exposure: 38%). Overall, 39 participants carried both signatures, whereas 15 had ID6 alone and 13 had SBS3 alone. Discrepancies between the two signatures occurred primarily in samples with lower variant counts, with mean variant loads of 5,245 (SBS3) and 478 (ID6) when both were present, compared to 1,326 variants when only SBS3 was detected and 354 variants when only ID6 was detected (Supplementary Fig. 4a). Further, HRD signatures were enriched in the non-recurrence cohort (Extended Fig. 2). Compared to participants with recurrence, non-recurrence participants showed significantly higher SBS3 mean exposure (38% and. 17%; Mann-Whitney U test, *p* < 0.013) and distribution (57% and 32%; proportion test, *p* < 0.04; Extended Fig. 2f). ID6 followed a similar, less pronounced trend, with higher mean exposure (22% and 15%) and slightly higher prevalence (54% and 45%) in the non-recurrence group.

To further evaluate HRD beyond individual mutational signatures, filtered somatic SNVs, indels, and SVs were analysed using CHORD^26^. A majority of tumours 87 (83%) were classified as HRD by CHORD, comprising 46 BRCA1-type, 40 BRCA2-type, and 1 undetermined subtype (<30 SVs), and 13 as HR-proficient. HR status could not be determined for five samples (Supplementary Fig. 4b). Unlike the SBS3 signature, CHORD-defined HRD prevalence did not differ significantly between recurrence and non-recurrence groups (89% versus 86%; Fisher’s exact test, *p* > 0.05). Generally, tumours with a high-confidence HRD call (95% CI entirely above the 0.5 probability threshold) also had active SBS3 and/or ID6 signatures (73%), although concordance was not universal (Supplementary Fig. 4c).

Tumour CNA profiles indicated that 38% of samples had undergone at least one WGD event (Fig. 2a). Chromosome arm amplifications of 8q and 1q were the most common (38% and 29%), and were largely mutually exclusive (*p* = 0.015, odds ratio = 0.30). Among CN mutations in breast cancer associated genes, CNAs in MLLT4 were the most frequent, being present in 66% of participants, followed by deletions in MAP2K4, AKT1, PIK3R1, and CN gains in KRAS and KMT2C in >20% of participants (Fig. 2a). While the HRD-associated copy number signature CN17 was identified in only a single tumour, half of the tumours exhibited one of chromothripsis-associated signatures, CN5 or CN6 (Supplementary Fig. 5; Supplementary Note 2). The HRD-associated SV signature SV3 was detected in 36 tumours, 35 of which showed additional evidence of HRD (Supplementary Fig. 6, Supplementary Note 2). Chromosome-level evaluation using ShatterSeek and PCAWG criteria revealed chromothripsis events in 63% of MODTNBC tumours. All BRCA1-type HRD tumours in the recurrence group exhibited chromothripsis, and BRCA1-type tumours showed similar numbers of high-confidence (HC) and low-confidence (LC) events per tumour (Supplementary Fig. 7). In contrast, nearly 30% of BRCA2-type tumours lacked detectable chromothripsis, and those with events harboured fewer HC events per tumour. Tumours with undetermined HRD status showed almost exclusively LC or absent chromothripsis (Supplementary Fig. 7).

### Genome-wide mutational and alteration profiles identify residual disease

We and others have previously shown that whole-genome plasma sequencing outperforms targeted SNV panels in sensitivity^5^ because it gains statistical power by analyzing variations across the entire genome rather than focusing only on a small set of predefined mutations. We therefore evaluated MRD using participant-specific genome-wide variants alongside CNA analysis. Across 246/247 plasma samples, a median of 195 variants passed filters (13.8% median AF), showing no correlation with total tumour variant counts (Spearman’s ρ = 0.04, *p* = 0.53). While pre-surgery plasma samples (n = 5 from 4 participants) shared a median of 71 variants (range: 1 – 1617, IQR: 38 – 159) with matched tumours, 45% (110/247) of post-surgery samples shared at least one tumour variant (median: 1, median AF: 17.2%; Extended Fig. 3), correlating weakly with TMB (Spearman’s ρ: 0.19, *p* < 0.003). Low-level shared variants (1–3) appeared regardless of treatment timing in both non-recurrence (58/146) and recurrence (31/86) post-surgery samples (Extended Fig. 3). These variants displayed slightly higher plasma AFs than corresponding tumours (AF emmean: 20.5% vs. 18.1%, *p* = 0.069,) consistent with clonal hematopoiesis. Conversely, samples sharing ≥5 tumour variants exhibited significantly lower plasma AFs than matched tumours (AF emmean: 17.1% and 34.2%, *p* < 0.001; Extended Fig. 3b). We therefore established a threshold of ≥5 shared variants to define ctDNA positivity, identifying 20/86 ctDNA-positive post-surgery samples in the recurrence cohort (median: 46 shared variants, median AF: 17.2%) and 1/146 in the non-recurrence cohort (18 shared variants at 49 days post-surgery in a non-pCR NAT participant who later received radiotherapy; Extended Fig. 3c). One outlier sample collected two weeks before death from a participant with aggressive metastatic recurrence, shared 860 variants at elevated AFs (median: 47.5%, IQR: 33.7–57.6%; ichorCNA TF: 50%), and was excluded from these analyses, though including it does not alter the main results (Extended Fig. 3a).

Using a threshold of a minimum of 5 tumour-concordant SNVs, ctDNA detection was highly predictive of recurrence, with the Kaplan-Meier RFS curves stratified by ctDNA status showing a highly significant difference (*p* < 0.0001, Fig. 2c). Given that TNBCs are highly chromosomally unstable—as evidenced by the high prevalence of WGD and chromothripsis in MODTNBC—we compared two CNA-based methods for ctDNA detection. We contrasted ichorCNA^27^ with MRD-EDGE^CNV^ BAF^5^, which was thresholded using held-out non-recurrence cases. We observed that MRD-EDGE^CNV^ BAF was more sensitive and identified MRD in a higher proportion of participants who experienced recurrence, and was more predictive of recurrence outcomes (*p* = 0.039 compared with *p* = 0.05, Fig. 2d,e).

### Overall CpG modification proportions vary by tissue of origin and tumour covariates

As a prelude to evaluation of cytosine methylation and hydroxymethylation (modC) in detection of residual disease we first defined the modC landscape of the sampled tissues. We used modC-WGS^15^ to profile buffy coat, cfDNA and FFPE tumour samples. Technical performance was well within performance bounds, analysis of spike-in controls revealed that all samples had very high lambda DNA genetic accuracy (> 99.9%) and a mean 5mC and 5hmC specificity of 99.8%, indicating accurate sequencing and base calling for all sample types (Supplementary Note 3). Additionally, ichorCNA copy number profiles and estimated TFs in plasma samples sequenced with modC-WGS and conventional WGS were highly similar between the two sequencing methods (r^2^ = 0.96, *p* < 0.01, Supplementary Fig. 1e). Genome-wide 5mC profiles were highly concordant between matched fresh-frozen (FF) and FFPE tumours (Pearson r range: 0.93-1.00; median r = 0.97; Supplementary Fig. 1f), confirming FFPE tissue as a valid reference for plasma modC analysis. Global 5mC and 5hmC percentages, calculated as the proportion of 5mC or 5hmC calls relative to all resolved cytosines across quality-controlled reference CpG sites, showed a strong sample-type-specific distribution. Tumour samples exhibited the highest variance (5mC range: 51.7-72.9% and 5hmC range: 1.9-11.6%) and were generally hypomethylated and hyperhydroxymethylated relative to buffy coat samples, and cfDNA samples had intermediate distributions (Fig. 3a). The mean 5mC percentage in buffy coats was 81.3% (range: 78.5-82.9%), and cfDNA was 77.4% (range: 62.5-80.7%) and tumour was 62.5%. The mean global 5hmC percentage was 3.6% in tumour samples, 3.2% in cfDNA (range: 2.2-4.2%) and 2.1% in buffy coats (Fig. 3a, Supplementary Table 3).

**Fig. 3.**
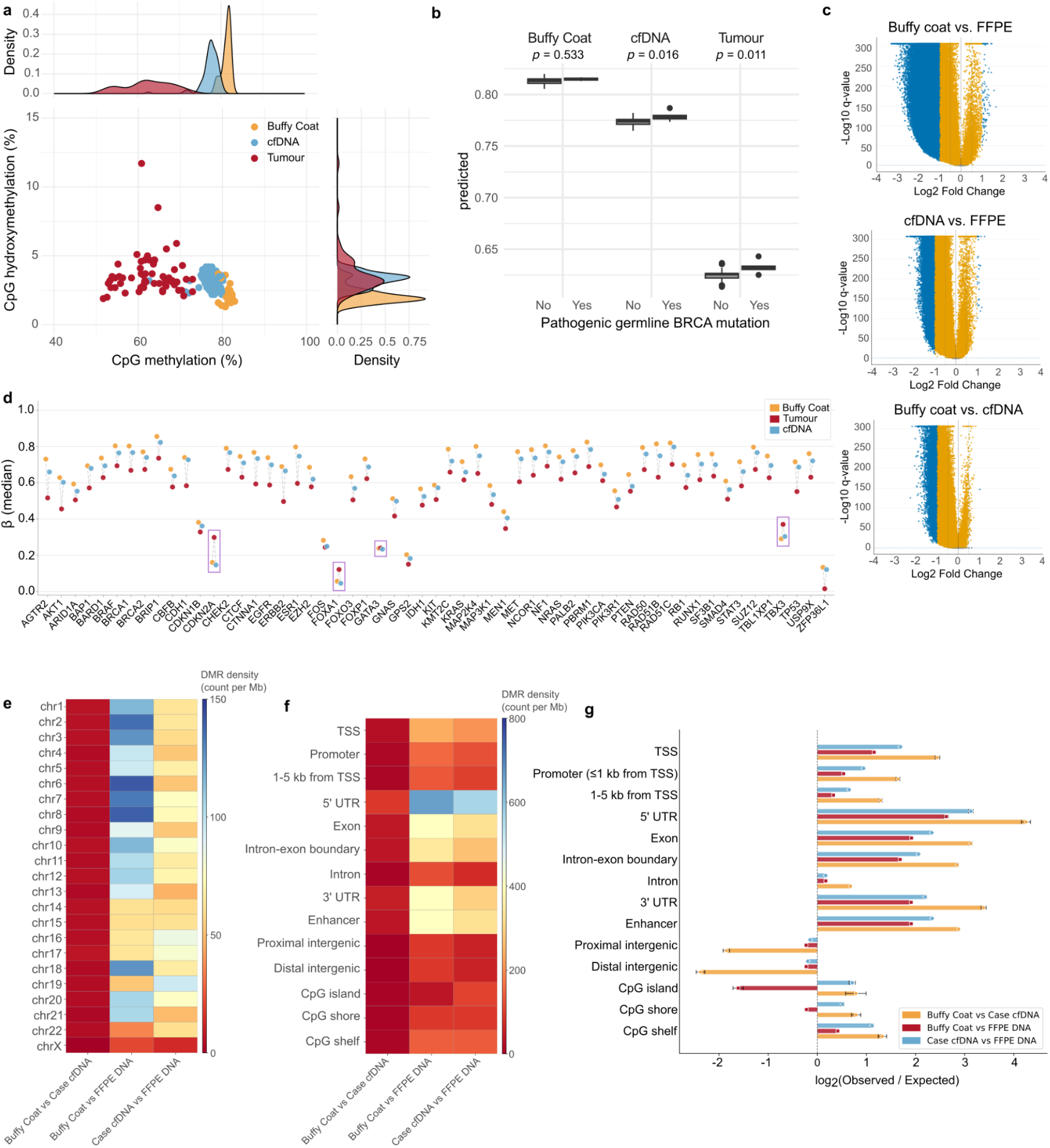
Distribution of methylation and hydroxymethylation features across the TNBC cohort. (a) Genome-wide CpG methylation and hydroxymethylation levels across buffy coat, cfDNA, and tumour samples. (b) Comparison of beta-regression predicted methylation rates by pathogenic germline BRCA mutation status across sample types. Statistical significance across groups was evaluated using a non-parametric Kruskal-Wallis test. (c) Volcano plots showing differential methylation between sample types. (d) Median methylation β values across breast cancer-associated genes. (e) Chromosome-level densities of differentially methylated regions (DMRs) across pairwise sample-type comparisons. (f) Distribution of DMR densities across regulatory elements, genomic regions, and CpG features. (g) Enrichment and depletion of DMRs across genomic annotations for each pairwise sample-type comparison.

We next asked how clinical variables and tumour characteristics influenced CpG modification percentage across different sample types. In both cfDNA and tumour samples, model-fitted (linear mixed effects, Methods) 5mC proportion were significantly higher in pathogenic germline BRCA mutation carriers (*p* = 0.016 and *p* = 0.011), whereas no significant differences emerged in the buffy coat (*p* = 0.53, Fig. 3b). Overall, 5mC profiles across all sample types were primarily driven by tissue origin rather than clinical factors, with the sole exception of LVI, which correlated with higher methylation (Extended Fig. 4). However, stratified analyses within individual sample types revealed distinct clinical correlations. In both cfDNA and tumour tissue, Stage I disease exhibited moderately lower global methylation compared to Stages II and III (*p* = 0.027 and *p* = 0.048, Extended Fig. 4e). Similarly, positive lymph node status was weakly associated with marginally elevated 5mC levels relative to node-negative cases in tumour (*p* = 0.047) and cfDNA (*p* = 0.034). Neither stage nor nodal status impacted global 5mC profiles in buffy coat samples, and no other clinical variables showed meaningful associations. In parallel, 5hmC levels differed by sample type and tumour stage, where stage II and III tumours exhibited higher 5hmC levels across all sample types (Supplementary Fig. 8).

Tumour genomic features, particularly HRD and chromothripsis, strongly influenced global epigenetic modification proportion (Extended Fig. 5, Supplementary Fig. 9). Beyond the elevated 5mC proportions in germline BRCA mutation carriers, CHORD HRP tumours exhibited the lowest 5mC levels, while BRCA2-type tumours displayed the highest. This pattern was consistent across all three sample types, tumour (*p* = 0.00014), cfDNA (*p* = 1.3 x 10^-6^), and buffy coat (*p* = 0.00238, Extended Fig. 5c,f). The activities of HRD signatures SBS3 and SV3 were marginally associated with higher 5mC proportions; however, the SBS3 effect was only significant in tumour and cfDNA samples. Furthermore, tumours without chromothripsis consistently displayed higher 5mC levels than those with chromothripsis events (Extended Fig. 5g). The HRD features similarly altered global 5hmC levels across sample types, though often in opposing directions. While HR-proficient tumours generally featured higher 5hmC levels, tumours with pathogenic BRCA mutations (*p* = 0.013) or CHORD-defined HRD (*p* = 7 x 10^-5^) showed significantly lower 5hmC levels, with BRCA2 mutants displaying the lowest global 5hmC levels overall (Supplementary Fig. 9). Mirroring the 5mC data, the absence of chromothripsis tended to correspond with higher 5hmC percentages across all sample types. While tumour stage and chromothripsis exerted parallel effects on both 5mC and 5hmC, HRD status and germline BRCA mutations demonstrated opposite trends between the two modifications.

### 5mC and hmC landscapes define informative features for residual tumour burden detection

We identified and annotated differentially methylated regions (DMRs; 5mC) and differentially hydroxymethylated regions (DHMRs; 5hmC) between the three sample types, with differential 5mC widespread across all pairwise comparisons (Fig. 3c, Supplementary Fig. 10). Across all comparisons >98% of the 447,000 to 637,000 tested regions were significant (*q* < 0.05). Large methylation shifts (|log2 FC| > 1) were frequent between buffy coat and tumour (308,629 regions) and cfDNA and tumour (187,120 regions), but fewer between buffy coat and cfDNA (14,154 regions). Consistent with its lower biological abundance, typically 10- to 100-fold lower than 5mC in peripheral tissues^28–30,^ 5hmC showed a distinct, lower-amplitude profile (Extended Fig. 7a). Although 381,818 to 493,588 regions reached *q* < 0.05, none exceeded |log_2_ FC| > 1, indicating subtler differences between sample types. Directionality differed noticeably between the two modifications. Among significant DMRs, buffy coat exhibited higher 5mC levels than tumour and cfDNA in 98.4% and 98.6% of regions, respectively, while cfDNA exhibited higher 5mC levels than tumour in 98.3% of regions. Conversely, tumour exhibited higher 5hmC levels than buffy coat and cfDNA in 99.2% and 86.7% of significant DHMRs, respectively, while cfDNA exhibited higher 5hmC levels than buffy coat in 91.4% of significant DHMRs. Together, 5mC and 5hmC capture distinct, directionally opposite CpG landscapes across these tissues. These robust differences between tumour and haematopoietic DNA provide the biological foundation and candidate features for reference-based deconvolution of tumour-derived cfDNA.

Gene-level 5mC summaries across selected loci showed broadly consistent sample-type patterns, with buffy coat generally displaying higher median β values than FFPE tumour and cfDNA often falling between compartments or closer to buffy coat (Fig. 3d). However, methylation direction was locus-specific rather than uniform. CDKN2A, FOXA1, TBX3 and, more subtly, GATA3 were highlighted as examples of the inverse pattern, showing higher tumour methylation relative to buffy coat and/or cfDNA. These observations illustrate locus-specific CpG modification signals rather than a single global shift. Next, to characterize the genomic distribution of significant 5mC differences, defined as DMRs with *q* < 0.05 and |log_2_ FC| > 1, we calculated DMR density across chromosomes (Fig. 3e). Buffy coat versus tumour showed the highest overall DMR density (102 DMRs/Mb, compared with 62 DMRs/Mb for cfDNA versus tumour and 4.7 DMRs/Mb for buffy coat versus cfDNA), with elevated density on chr2, chr3, chr6, chr7, chr8 and chr18 (127–142 DMRs/Mb), whereas buffy coat versus cfDNA showed low genome-wide density (2.6–6.7 DMRs/Mb across autosomes). We next examined DMR density across genomic annotations (Fig. 3f). DMR density was highest in 5′ UTRs (565–656 DMRs/Mb in tumour-involving comparisons), with additional high-density signal in exons, intron–exon boundaries, 3′ UTRs and enhancers (270–403 DMRs/Mb), particularly in tumour-involving comparisons. These results indicate that significant DMRs are non-uniformly distributed and preferentially occur in gene-associated and regulatory regions.

To determine whether these distributions exceeded expectations based on genomic feature size, we calculated log_2_(Observed/Expected) enrichment for significant DMRs across the same annotations (Fig. 3g). DMRs were enriched in gene-associated and regulatory categories, including TSSs, promoters, 5′ UTRs, exons, intron–exon boundaries, 3′ UTRs and enhancers (log2 enrichment ranging from 0.54 to 4.25), with strongest enrichment at 5′ UTRs (2.62-4.25 across comparisons). Proximal and distal intergenic regions were consistently depleted, most strongly in buffy coat versus cfDNA (-1.85 and -2.38, respectively, compared with -0.15 to -0.23 in tumour-involving comparisons). CpG shelves were enriched across all comparisons (0.42 - 1.33), whereas CpG islands were enriched in comparisons involving cfDNA (0.71 - 0.79) but depleted in buffy coat versus tumour (-1.61).

Contrasting with the more chromosome-restricted pattern of DMRs, significant 5hmC differences (DHMR, *q* < 0.05) were widely distributed across the genome (Extended Fig. 7b, Supplementary Note 3). Across genomic features, DHMR density and enrichment concentrated in gene-associated and regulatory regions (Extended Fig. 7c). DHMRs showed positive log2 observed/expected enrichment at TSSs (1.72–2.36), promoters (0.94–1.51), 5′ UTRs (3.66–4.40), exons (2.30–2.82), intron–exon boundaries (2.04–2.54), 3′ UTRs (2.14–2.80) and enhancers (2.42–2.87), with peak enrichment at 5′ UTRs reaching approximately +4.5, while intergenic regions were depleted. Unlike DMRs, which were depleted at CpG islands in buffy coat versus tumour, DHMRs were positively enriched at CpG islands across all three comparisons.

### Methylation-based inference of tumour age from evolutionary dynamics

Beyond intrinsic tumour features such as histological grade, lymphovascular invasion, it has been postulated that tumour age may be an indicator of relapse potential. Replication-linked DNA methylation loss has previously been demonstrated in breast cancer^31^, providing a biological basis for methylation-based inference of tumour evolutionary history. To estimate tumour age, we therefore applied EVOFLUx^32^ to sufficiently depth sampled 5mC sites from FFPE tumour samples to estimate tumour growth rates and evolutionary ages. We first identified fluctuating CpG sites with informative potential with the approach previously described^32^. Specifically, we selected autosomal CpGs covered by at least five reads in all 42 high-purity tumours, with mean 5mC β values between 0.40 and 0.60, and ranked them by across-tumour standard deviation. We compared panels of 100–1,000 fluctuating CpGs (fCpGs) and selected an initial 500-site panel based on posterior precision and computational cost (Supplementary Fig. 12a,b). Before balanced-diploid filtering, cohort median tumour ages remained relatively stable across panel sizes (6.1–6.8 years), while increasing the panel size from 100 to 1,000 fCpGs reduced median 90% posterior credible-interval widths by approximately 22% for growth rate and 42% for tumour age (Supplementary Fig. 12a,b). Due to the extensive CNAs observed in TNBC, we restricted these sites to tumour-specific balanced-diploid regions. Of 42 high-purity tumours, 20 retained at least 100 eligible fCpGs (median 238, range 104–379) and were included in the final analysis (Supplementary Fig. 12c). EVOFLUx estimates for all 42 high-purity tumours, obtained before balanced-diploid filtering using panels of 100, 250, 500 and 1,000 fCpGs, are provided in Supplementary Table 5.

Across these 20 tumours, posterior median growth rates ranged from 0.99 to 2.96 yr^-1^ (cohort median, 2.06 yr^-1^), while inferred tumour ages ranged from 4.6 to 13.0 years (cohort median, 6.11 years), although some tumours had relatively wide credible intervals (Extended Fig. 6a,b). To assess model fit, we compared observed methylation distributions with posterior predictive simulations in representative tumours spanning a range of growth rates, tumour ages and purities (Extended Fig. 6c). The simulated distributions broadly reproduced the observed methylation patterns across the four representative tumours. Next, we examined whether these methylation-derived evolutionary parameters correlate with clinical features within this 20-tumour sub-cohort, which comprised 11 non-recurrent and 9 recurrent cases and included both ctDNA-detectable and ctDNA-negative samples (Supplementary Table 6). Node-positive tumours exhibited significantly greater estimated ages than node-negative tumours (*p* = 0.025), alongside a non-significant trend toward lower growth rates (Extended Fig. 6d). Similarly, tumours from participants who later experienced recurrence tended to be older (*p* = 0.05) with non-significant trend toward slower growth (Extended Fig. 6e). These results suggest that methylation-based estimates of tumour age reflect clinically relevant disease features.

### Analytical validation of MOD-SQUARES tumour fraction estimation

An implementation objective for ctDNA MRD analysis is to avoid the need for creation of private mutational or epimutational maps, as this increases the cost and complexity of real-world deployment. Thus we developed MOD-SQUARES, a non-negative least-squares deconvolution framework that models plasma cfDNA as a mixture of blood- and tumour-derived DNA using pre-established reference profiles (Fig. 4a). Informative mod-CpG sites were selected from differentially methylated 5mC and 5hmC regions across MODTNBC. Min–max normalized reference profiles were constructed from 45 matched buffy coat and FFPE tumour pairs (90 specimens), utilizing the top 10,000 ranked regions for 5mC and 40,000 for 5hmC. For each plasma sample, MOD-SQUARES fit the normalized cfDNA profile as a non-negative combination of reference profiles to estimate a tumour-reference weight. Background weight distributions from 32 healthy donor plasma samples from 12 donors established the ctDNA detection threshold.

**Fig. 4.**
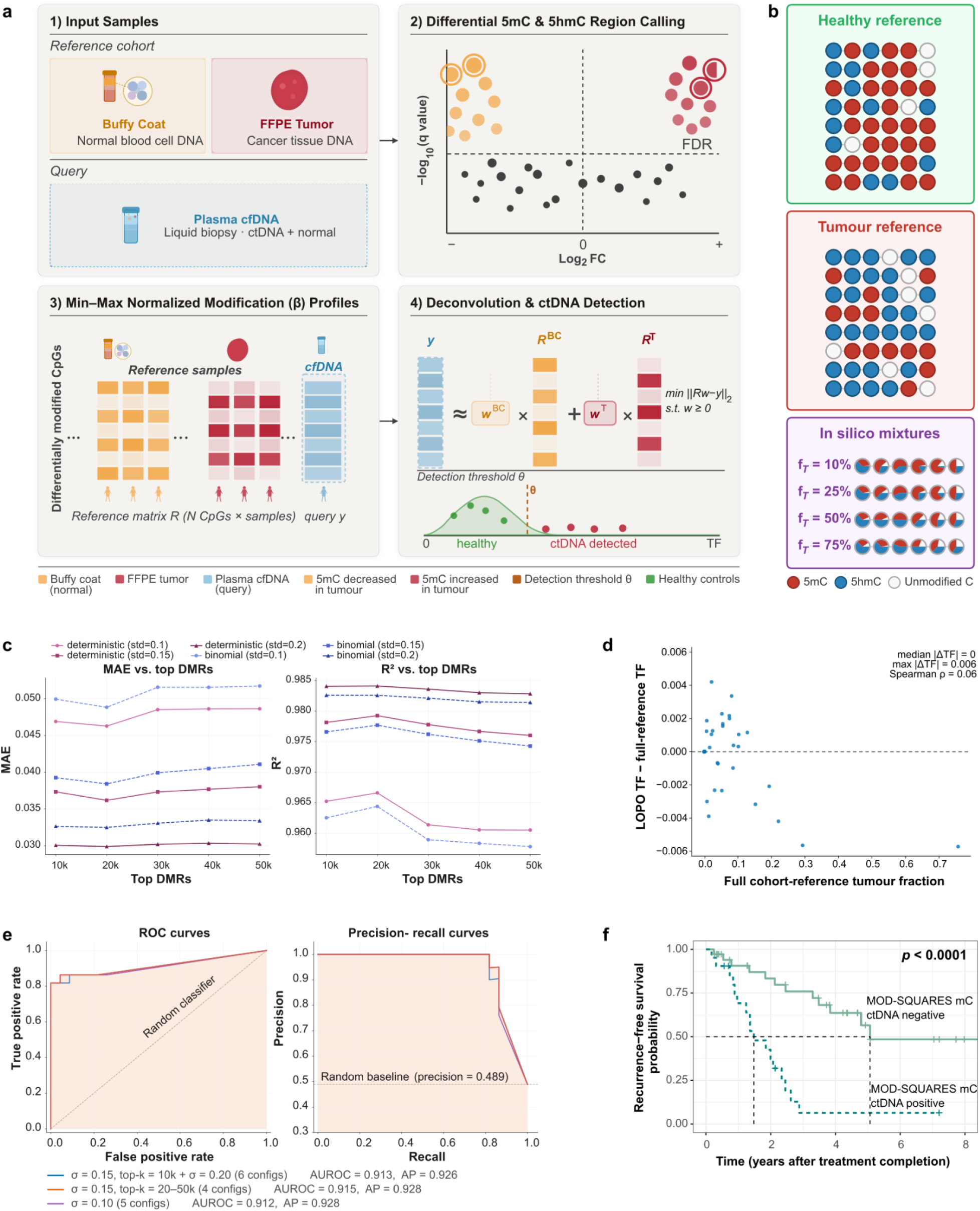
Overview and performance of the MOD-SQUARES deconvolution framework. (a) Schematic of the MOD-SQUARES workflow. Differentially modified regions identified from tumour and buffy coat samples are used to construct reference matrices for plasma cfDNA deconvolution and ctDNA detection. (b) Schematic of healthy and tumour reference profiles and their in silico mixtures. (c) Comparison of deterministic and binomial in silico mixture-generation methods across DMR counts and variability thresholds, showing 5mC-based tumour-fraction estimation performance measured by mean absolute error (MAE) and coefficient of determination (R²). (d) Leave-one-individual-out analysis comparing tumour-fraction estimates using the full cohort reference and references reconstructed after excluding each individual’s tumour and buffy coat samples. (e) Receiver operating characteristic and precision–recall curves evaluating discrimination between healthy controls (n = 23) and recurrent or metastatic disease (n = 22). Shading indicates the best-performing configuration; dashed lines indicate random-classifier performance. Step-like curves reflect training-test cohort sizes. (f) Recurrence-free survival stratified by MOD-SQUARES 5mC-based ctDNA detection status in post-treatment, pre-recurrence plasma samples.

When tested on in silico mixtures, MOD-SQUARES consistently recovered known TFs across all evaluated 5mC mixture strategies and parameter settings (Fig. 4b). Across deterministic and binomial mixtures, mean absolute error (MAE) remained low (0.030 - 0.052) and *R²* remained high (0.958–0.984). Performance was generally stable across 10,000 - 50,000 DMR feature sets, improving at more permissive within-group variability thresholds (mean deterministic MAE improved from 0.048 at σ = 0.10 to 0.030 at σ = 0.20), with optimal recovery using the top 10,000 DMRs at σ = 0.20 (Fig. 4c). Binomial mixtures showed slightly higher error than deterministic mixtures (MAE higher by ∼0.002 - 0.003; *R*^2^ lower by ∼0.001 - 0.003), due to stochastic count noise, confirming robustness across feature-selection and mixture assumptions. For 5hmC, TF recovery was detectable but more sensitive to DHMR selection (MAE ranged from 0.067 to 0.151 and *R*^2^ from 0.591 to 0.893, Extended Fig. 7d), peaking at σ = 0.20 using the top 40,000 - 50,000 DHMRs, with nearly overlapping results for deterministic and binomial mixtures.

Comparing individual-specific and cohort-derived 5mC references across 77 cfDNA samples revealed moderate Pearson correlation (r = 0.52), weak rank concordance (Spearman ρ = 0.21), and broad 95% limits of agreement (-0.187 to 0.314; Supplementary Fig. 11a,b). Unlike individual-specific references, which lacked the biological replication needed to estimate within-class CpG methylation variability and reliably filter unstable sites, the cohort-derived reference enabled within-class variability filtering, retaining 35.9% of candidate CpGs (Supplementary Fig. 11c). This cohort reference proved highly robust, as leave-one-individual-out cross-validation yielded negligible changes in TF estimates (median absolute difference = 0; maximum = 0.006; Fig. 4d, Supplementary Table 4), while 150 bootstrap resamplings yielded a median sample-wise 95th-percentile absolute change of 0.009 (maximum = 0.073; Supplementary Fig. 11d,e). Thus, the shared reference tolerates shifts in cohort composition and eliminates the need for matched tumour specimens.

In an independent positive-versus-control evaluation, MOD-SQUARES TF estimates effectively distinguished healthy donor plasma from plasma collected from participants with recurrent or metastatic disease (Fig. 4e). Using estimated TF as a continuous classifier score, 5mC models achieved high discriminative performance across parameter settings (AUROC 0.912 - 0.915; average precision 0.926 - 0.928). Average precision was substantially higher than the prevalence-based random baseline of 0.489, and performance varied minimally across variability thresholds and top-ranked feature sets. Despite weaker quantitative mixture recovery, 5hmC models achieved comparable classification accuracy (AUROC 0.911–0.918; average precision 0.923–0.928, Extended Fig. 7e), though 5mC remained more stable for quantitative tumour-fraction estimation.

MOD-SQUARES 5mC ctDNA positivity was strongly associated with RFS (log-rank test *p* < 0.0001, Fig. 4f). Participants classified as 5mC ctDNA positive had markedly shorter recurrence-free survival than ctDNA-negative participants, with most positive cases recurring within the first few years after treatment completion. While 5hmC ctDNA positivity showed a similar trend toward shorter RFS, it did not reach significance (log-rank *p* = 0.13; Extended Fig. 7f), underscoring stronger clinical stratification with 5mC.

### Integrated ctDNA detection improves overall residual disease detection cohort-wide

Having obtained sensitive MRD detection with single sample modC sequencing, we next asked how different WGS methods performed individually and jointly. Head-to-head performance evaluations were conducted to compare single and integrated ctDNA profiling modalities using matched plasma samples subjected to WGS and modC-WGS. To this end, we assessed 54 post-treatment plasma specimens from 51 participants, including 25 individuals who experienced eventual relapse (14 within the ADJ cohort, and 11 NAT recurrence cases, Extended Fig. 1). Overall, ctDNA was identified in post-primary treatment plasma across 30 participants, comprising 18 ADJ arm participants (8 with recurrence) and 12 NAT arm cases (11 with recurrence; Fig. 5a).

**Fig. 5.**
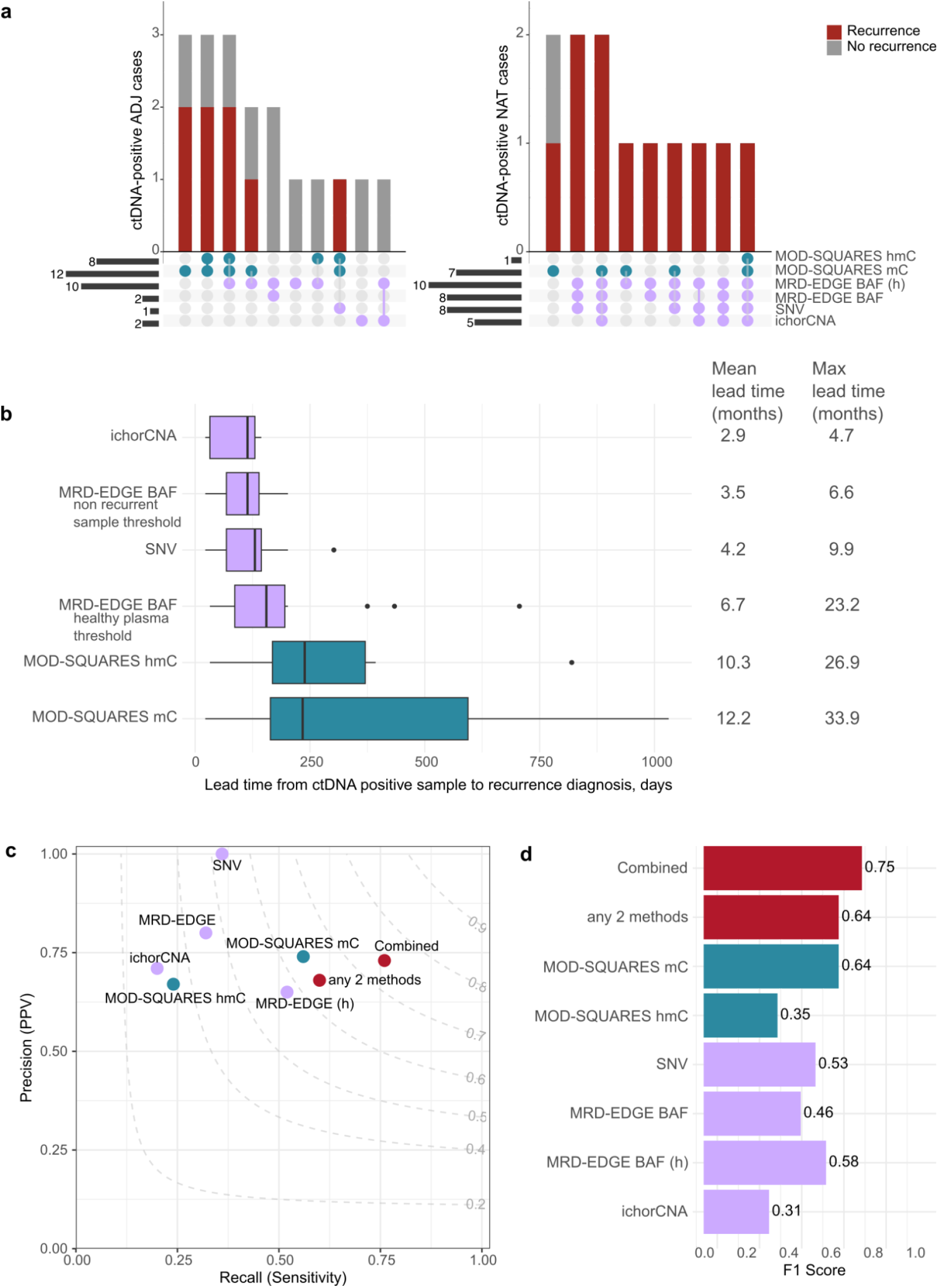
Comparison of ctDNA detection methods in matched plasma samples. (a) Concordance of participant-specific ctDNA detection using mutation-based detection methods (purple) or MOD-SQUARES (teal) from 54 post-treatment samples from 51 participants. The number of cases detected by different methods and whether those cases had subsequent recurrence is indicated by the UpSet plot bars. (b) Lead times for each method from the earliest post-treatment ctDNA detection to recurrence diagnosis, including the mean and maximum values for participants with disease recurrence. (c) Precision-Recall performance across different model configurations. The background curves represent F1-score isocontours, ranging from 0.2 to 0.9, tracking the harmonic mean boundaries of precision and recall. Each individual data point represents the performance of each ctDNA detection method, any 2 methods or combined detection, i.e. the union of SNV, MOD-SQUARES 5mC and MRD-EDGE^CNV^. (d) Comparison of F1 scores for subcohort with matched WGS and modC-WGS, for each ctDNA detection method.

Analytical sensitivity and specificity varied by therapeutic setting: 5mC-based deconvolution demonstrated superior performance in over tumour-informed detection within the ADJ cohort (n=36), where MOD-SQUARES mC demonstrated the highest sensitivity for recurrence at 0.57 (8/14) with 0.82 specificity (4/22 false positives), outperforming both SNV (0.07 sensitivity [1/14], 1.00 specificity [0/22]) and MRD-EDGE^CNV^ (0.21 sensitivity [3/14], 0.68 specificity [7/22]). Conversely, tumour-guided strategies yielded better sensitivity and specificity among NAT participants (n=15) and stratified post-treatment outcomes between pCR and non-pCR groups (Extended Fig. 8 a-d). Specifically, MRD-EDGE^CNV^ achieved the highest performance with 0.91 sensitivity (10/11) and 1.00 specificity (0/4 false positives), outperforming SNV (0.73 sensitivity [8/11], 1.00 specificity [0/4]) and MOD-SQUARES mC (0.55 sensitivity [6/11], 0.75 specificity [1/4]; Extended Fig. 8, Supplementary Table 4).

Notably, epigenomic strategies facilitated earlier residual disease detection relative to standard clinical imaging, extending lead times by 50 days to 2.75 years, with ctDNA detected in samples with estimated TFs as low as 0.006 (Fig. 5b). Although 5hmC-based profiling exhibited somewhat reduced lead times relative to 5mC, it consistently surpassed genomic variant-based detection (Fig. 5b), achieving lead times exceeding 2 years. Tumour-informed private SNV analysis achieved absolute positive predictive value (1.00), as every participant classified as ctDNA-positive subsequently experienced disease recurrence across both NAT and ADJ cohorts (Fig. 5). However, this absolute precision was counterbalanced by limited analytical sensitivity, particularly in the ADJ group. The choice of reference baseline used to calibrate the MRD-EDGE^CNV^ threshold directly influenced both diagnostic accuracy and lead times. Applying a cutoff derived from healthy donor control plasma increased sensitivity (0.52 and 0.32) and extended detection lead times (up to 23 months) at the cost of specificity (0.73 and 0.92), when compared to utilizing a hold-out reference set of post-treatment plasma from non-recurrent breast cancer cases, which yielded superior positive predictive value (Fig. 5c, Extended Fig. 8f,g). This trade-off between sensitivity (0.52 and 0.31) and specificity (0.85 and 0.64) between the reference baselines was consistent cohort-wide (Supplementary Table 4).

An integrated classifier combining private SNVs, non-recurrent baseline-calibrated MRD-EDGE^CNV^, and 5mC deconvolution achieved the highest overall harmonic mean performance (F1 score = 0.75). Among individual detection modalities, 5mC-based deconvolution achieved the highest F1 score (0.64), exceeding private SNV detection (0.53), both MRD-EDGE^CNV^ BAF configurations (0.46 - 0.58), 5hmC deconvolution (0.35), and ichorCNA (0.31) (Fig. 5c,d). Furthermore, 5mC-based deconvolution identified ctDNA-positive samples missed by genomic approaches, highlighting the complementary detection capabilities of genomic and epigenomic profiling. These complementary signals motivated the selection of the integrated classifier for full cohort-wide evaluation.

### Presence of ctDNA in post-treatment plasma is strongly prognostic of recurrence

Residual disease detection enables the early identification of participants at high risk of recurrence following curative-intent treatment for non-metastatic TNBC by leveraging sensitive ctDNA profiling across genomic and 5mC signals. Across the full cohort, combining integrated multi-modal detection (modC-WGS and WGS) with single-modality methods (SNV, MRD-EDGE^CNV^, or MOD-SQUARES, when only one assay was available) achieved a sensitivity of 0.73 and a specificity of 0.78 (Fig. 6a). This performance matches real-world MRD benchmarks and effectively prioritizes relapse capture in an observational setting. Given the low ctDNA shedding typical of early stage breast malignancies, these results demonstrate strong diagnostic utility within a clinical observational framework. Post-treatment ctDNA positivity was restricted to participants with an immune-cold primary tumour microenvironment, comprising 10 participants who experienced recurrence and 5 who did not (Fig. 6b, Supplementary Table 7). While a higher proportion of basal-like intrinsic subtype tumours (46%) tested positive for post-treatment ctDNA, ctDNA was also detected in 33% of participants with non-basal subtypes (Fig. 6b). Tumour age and growth rate inferred from methylation clocks did not differ significantly by post-treatment ctDNA detectability (*p* = 0.99 and *p* = 0.96, Supplementary Table 6). Similarly, HRD status and other examined clinical variables did not co-segregate with ctDNA detection; although mean tumour size was larger in ctDNA-positive cases, this difference was not statistically significant (Supplementary Table 7). Five-year RFS analysis confirmed that multi-modal post-treatment ctDNA detection is strongly prognostic of disease relapse (Fig. 6c). Furthermore, integrated ctDNA profiling stratified outcomes among NAT participants, revealing worse RFS for non-pCR participants with detectable post-treatment ctDNA compared to non-pCR participants who were ctDNA-negative. Notably, ctDNA was also detected in a participant who achieved pCR and subsequently relapsed, suggesting that post-treatment ctDNA profiling provides valuable prognostic information alongside standard clinical metrics (Fig. 6d). Among participants who relapsed, the mean lead time from post-treatment sampling to clinical recurrence diagnosis was 9.4 months, with a maximum lead time of 33.3 months. Residual disease was detected in a higher proportion of NAT participants (9/11) than ADJ participants (11/17). Finally, ctDNA remained detectable in longitudinal plasma samples collected from participants undergoing salvage systemic therapy for recurrent disease (Fig. 6e).

**Fig. 6.**
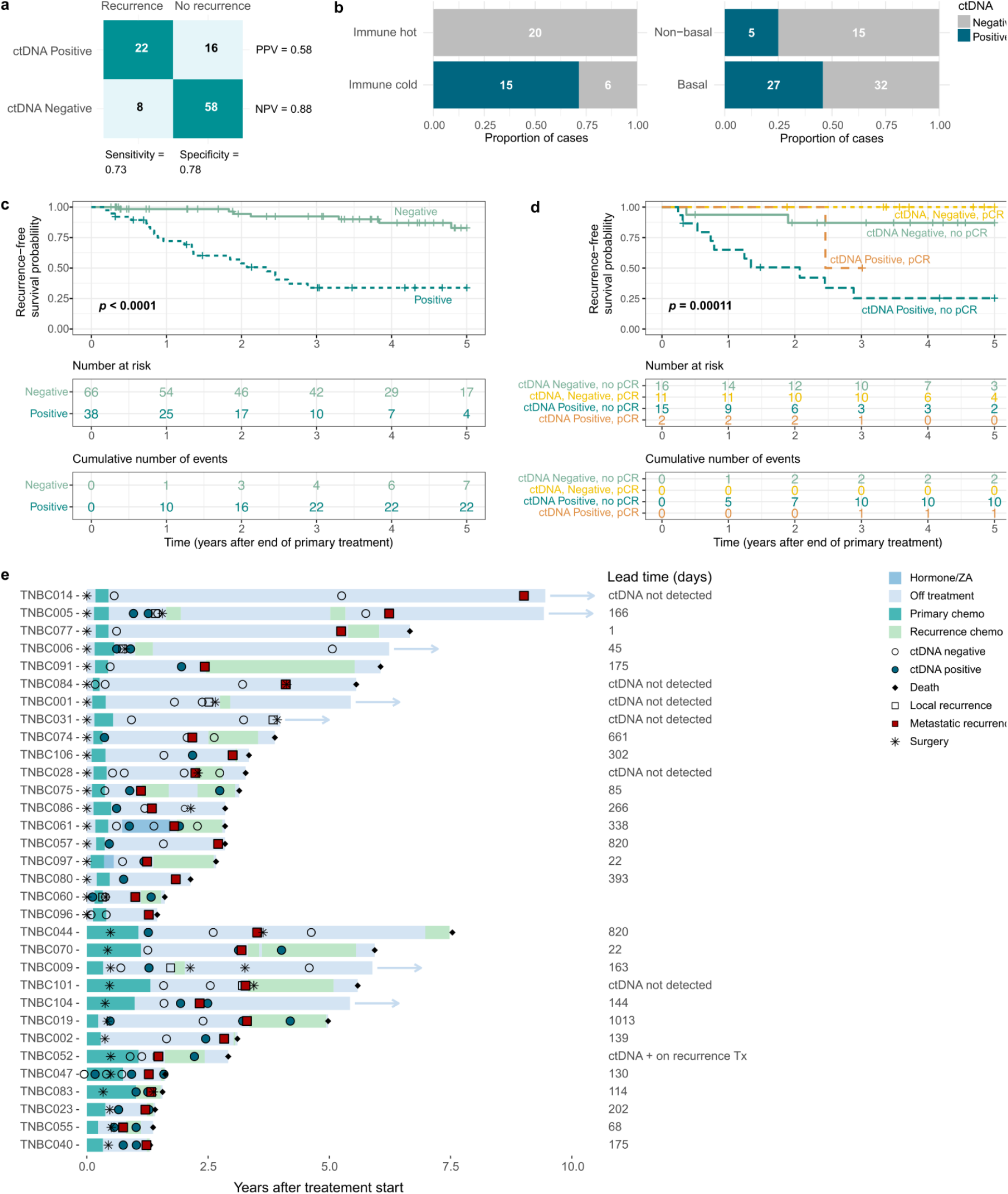
Combined ctDNA detection in post-treatment samples across the entire MODTNBC cohort. For cases with disease recurrence, only samples collected after treatment and at least 21 days before clinical recurrence diagnosis were considered. (a) Confusion matrix of ctDNA status in samples from participants with and without recurrence. (b) Relative proportion of cases with positive ctDNA status, across TME immune status and tumour subtypes. Recurrence-free survival analysis by ctDNA status of (c) the entire cohort and (d) NAT participants only, faceted by ctDNA status and pathologic complete response. (e) Participant treatment and clinical timelines, with integrated ctDNA detection relative to clinical events for participants with recurrence.

## Discussion

Our findings highlight the complementary strengths of genomic and epigenomic approaches for detecting MRD in TNBC. Although this cohort was not treated with current standard-of-care chemo-immunotherapy regimens—which may have yielded higher pCR rates^33–35^—our results remain clinically relevant. While adjuvant capecitabine is standardly given for non-pCR TNBC^36^, it provided no survival benefit for participants without pCR in our cohort, underscoring the need for better adjuvant triage. Identifying MRD earlier addresses this gap, highlighted by the c-TRAK TN trial, where delayed ctDNA surveillance frequently coincided with already-established metastatic relapse^37^, by helping pinpoint treatment-resistant tumours that could benefit from escalated, targeted adjuvant therapies. Indeed, among participants who experienced relapse, recurrence occurred rapidly at a median of 1.4 years after completing primary treatment (Supplementary Fig. 1). In line with I-SPY 2 findings showing that non-pCR patients with ctDNA clearance achieve better survival than those with persistent ctDNA^38,39^, ctDNA positivity was consistently associated with worse clinical outcomes across our cohort, regardless of pCR status. Integrating both mutation- and methylation-based assays proved essential, as each modality captured distinct subsets of patients, extending the complementarity observed between personalized multiplex-PCR and cfMeDIP-seq methylome profiling^40^ within a unified genome-wide approach. Point mutation tracking demonstrated high specificity but suffered from limited sensitivity at low circulating tumour fractions. Copy-number-based MRD-EDGE^CNV^ BAF outperformed ichorCNA in both sensitivity and specificity across participants receiving either preoperative or perioperative chemotherapy, by incorporating B-allele frequency phasing to enable sub-percent MRD detection and overcome the read-depth noise that limits coverage-only shallow WGS tools^27,41^. When interpreting plasma variants, allele frequencies comparable to or exceeding those in matched tumour tissue are atypical of ctDNA due to generally low plasma TFs. However, high-shedding disease states can serve as an exception to this rule, as evidenced by a single high-burden recurrence sample in our cohort.

Epigenomic profiling provided a particularly robust signal for residual disease detection. In patient plasma, 5mC analysis identified residual disease at estimated tumour fractions as low as 0.006, offering extended lead times for recurrence and addressing the variable sensitivity reported for breast cancer using targeted tumour agnostic methylation assays^12^. While 5mC and 5hmC distributions capture distinct regulatory landscapes^10,11^, 5mC yielded the stronger MRD signal. Although solid tumours retain higher global 5hmC than the hematopoietic background that dominates cfDNA, 5hmC is far less abundant than 5mC, and is progressively depleted during tumourigenesis^10^, resulting in low absolute abundance and lower signal-to-noise ratio in low TF plasma. Building on reference-based deconvolution^6,16^, MOD-SQUARES eliminates the need for patient-specific tumour sequencing and overcomes a major logistical bottleneck of personalized MRD assays. This tumour-agnostic capability reflects single-cell chromatin evidence of conserved epigenetic states of non-malignant stromal populations across breast cancer patients despite inter-tumour heterogeneity^42^. Consequently, this strategy is particularly crucial when tissue blocks yield insufficient tumour DNA for WGS, as seen in TNBC097, or exhibit low tumour cellularity that can confound tumour-based detection methods^5^. Extending prior tumour-agnostic cfDNA methylation classifiers and breast cancer-specific frameworks^9,43,44^, our individual-agnostic strategy provides prognostic information as well as a window for earlier therapeutic interventions. Given that mutation-based detection provides complementary information to 5mC-based tissue-of-origin deconvolution, future work could utilize deep modC-WGS on treatment-naive plasma at diagnosis as a liquid biopsy proxy to define patient-specific mutations without tissue blocks. Because modC-WGS preserves native DNA integrity without bisulfite degradation, such a single-assay workflow could simultaneously capture fragmentation features^45,46^, which are directly shaped by underlying DNA methylation states ^47^.

Beyond residual disease detection, tumour methylomes offered valuable insights into tumour evolutionary history. Applying EVOFLUx to MODTNBC identified greater inferred tumour ages in node-positive tumours and a trend towards greater age in tumours from participants who subsequently recurred, suggesting that prolonged subclinical clonal expansion increases the probability of lymphatic dissemination and relapse^32^. While these exploratory associations in 20 tumours warrant validation in larger cohorts, CpG modification profiles also correlated with genomic instability, HRD and chromothripsis. These observations complement previous findings of widespread epigenomic instability in breast cancer ^31^. Together with established links between epigenetic silencing and HRD in TNBC^23,48,49^ and broader basal-like epigenetic states tied to genomic instability and relapse risk^42,50^, our findings motivate investigating methylation signatures as predictive biomarkers for PARP inhibitors or platinum agents. Evaluating the TME further underscored the interplay between tumour biology and ctDNA shedding. While immune-hot tumours generally exhibit more favourable treatment responses^51^, we observed a notable absence of ctDNA in immune-hot cases, even among participants with recurrence. Conversely, immune-cold tumours may contain distinct genomic features, warranting further investigation into how immune exclusion and specific driver alterations govern ctDNA release.

Several limitations of this study should be considered. First, this was a retrospective, exploratory analysis rather than a formally powered hypothesis-testing cohort. Second, discrepancies in diagnostic sensitivity across platforms likely stem from a combination of biological tumour heterogeneity, extremely low plasma TF, and technical assay constraints. In addition, among patients with post-recurrence samples, ctDNA was intermittently detected during active recurrence therapy, a pattern consistent with therapy-induced reduction in ctDNA burden followed by resistant subclonal expansion^52,53^; further work is needed to elucidate the clonal dynamics and biological characteristics driving this variability. Reliance on a cohort-derived reference matrix introduced the possibility of overfitting, however leave-one-individual-out reference reconstruction and bootstrap resampling demonstrated that MOD-SQUARES TF estimates were largely insensitive to reference composition. Moreover, controlled mixtures and plasma case-control comparisons confirmed accurate TF recovery and strong disease-versus-control discrimination, supporting the analytical performance of deconvolution across complementary validation settings. Finally, in accordance with analytical validation guidelines^54,55^, the lowest estimated tumour fraction observed in a ctDNA-positive clinical sample (0.006) should not be interpreted as a formally established analytical limit of detection. Future prospective studies incorporating standardized, treatment-aligned blood collection intervals^55^ will be essential to validate these findings and translate integrated MRD monitoring into routine clinical practice. Emerging multi-omic serial liquid biopsy frameworks that simultaneously analyze genomic and epigenomic features, combining fragment-level characteristics and deeper modC-WGS with tissue-of-origin deconvolution, SNVs, and CNAs.

In summary, combining complementary genomic and epigenomic liquid biopsy profiling substantially advances MRD detection and prognostic stratification in TNBC, identifying patients at high risk of relapse independent of pCR status. Pairing high-specificity mutation, copy-number tracking with tumour-agnostic 5mC deconvolution overcomes sensitivity bottlenecks at low ctDNA fractions and extends lead times prior to clinical recurrence diagnosis even when tumour tissue is limiting. Beyond residual disease surveillance, tumour methylomes offer insight into evolutionary history and correlate with genomic instability, while spatial microenvironment profiling highlights how immune contexture constrains DNA shedding. Ultimately, this work establishes a unified multi-omic framework that paves the way for prospective validation in contemporary chemo-immunotherapy cohorts to guide early, biomarker-driven adjuvant escalation.

## Materials and methods

### Clinical study design and cohort accrual

Samples analysed in this study were obtained as previously described^56^. Briefly, participants with early stage primary TNBC were recruited into the IRB approved TNBC exploratory study (BC Cancer REB approval H15-01764, H22-02061). Participants provided written informed consent for the serial blood collections at multiple time points for up to 5 years, a saliva sample, access to archival and future tissues, and access to medical records relating to their breast cancer. The study design and sample handling followed good clinical research practices outlined by the Office of Biobank Education and Research (OBER) and the International Council for Harmonisation (ICH) E6 Good Clinical Practice guidelines, and all procedures were carried out in accordance with the Declaration of Helsinki. A subset of MODTNBC participants was profiled as part of MOHCCN, a pan-Canadian precision oncology effort^18^. All participant data and related clinical information were de-identified, and sequencing and analysis results were stored as coded data only.

Medical oncologists and trained clinical research staff at participating BC Cancer sites identified eligible participants and obtained informed consent. To be eligible, participants had to be 18 years or older and diagnosed with TNBC. Participants with a history of previous invasive or in situ breast cancer were included. Individuals were excluded if they had known blood disorders or a history of other solid or hematologic malignancy within the preceding 5 years, with the exception of those who were previously diagnosed with Stage I uterine cancer, CIS of the cervix, or non-melanoma skin carcinoma.

### Sample collection and processing

Where possible, we used saliva samples (n=87) as the matched normal, and buffy coat (n=19) samples where a saliva sample was unavailable or had insufficient DNA. Saliva samples were collected in Oragene saliva collection kits by participants after receiving instructions from clinical research staff. Participants were followed with collection of blood for ctDNA assessment every 3 months for the first 3 years following diagnosis, and every 6 months in years 4 and 5, or until death (Fig. 1a). At each time point, 16 - 18 mL of peripheral blood was collected in Streck Cell-Free DNA Blood Collection tubes (BCTs), accessioned, anonymised, and processed within 10 days of phlebotomy as previously described^57^. Briefly, whole blood was centrifuged at 1600 RCF for 15 minutes to separate plasma from buffy coat. Buffy coat cell pellets were washed with a red blood cell lysis solution then 1x PBS to minimize red blood cell contamination prior to storage. Archival FFPE tissues were requested from regional hospitals and fresh frozen tumour tissue retrieved from the B-PRECISE, TTR biobank (BC Cancer REB approval H16-01625).

### Immunohistochemistry tumour subtype classification

Tissue microarray cores were sectioned and stained for the following markers: PR, ER, HER2, Ki-67, EGFR, CK5/6, Nestin and INPP4B. A total of 111 cores from 95 tumours were evaluated, and each core was examined in duplicate. A tumour was assigned as “basal” where (1) ER, PR and HER2+ staining was negative, (2) EGFR and CK 5/6 staining was positive, and (3) Ki-67 was positive in at least 14% of tumour cells. In cases where any of the 3 hormone markers were missing for both replicates, the core was removed from analysis. Additionally, if insufficient tumour cells were present in the core, the core was dropped from analysis. The mean score for duplicates of each section was used to assign the tumour subtype. Corresponding H&E slides were reviewed by a pathologist to identify invasive tumour for DNA extraction. Core biopsy samples were sectioned at 4×10 μm thickness, while surgery samples had two 1-mm cores punched in pathologist-circled regions.

### Tumour microenvironment using imaging mass cytometry

To identify the immune phenotypes within cohort tumours, we characterized the cellular composition of pre-treatment primary tumour biopsies using 16-plex imaging mass cytometry (IMC)^58^ (Supplementary Table 8). Tumour microarrays were constructed using 1-mm cores from tumour biopsies collected prior to chemotherapy exposure for 49 participants (Extended Fig. 1). IMC was performed using the Standard Biotools Hyperion+ Imaging System to characterize proteins at in situ subcellular resolution. Briefly, 5 µm sections were prepared from TMA blocks and subsequent tissue staining was performed using heavy metal-conjugated antibodies following IMC protocols as previously described^59^. Stained tissues were then set for multiplex imaging where tissues were ablated and protein intensities were quantified. Quality control on antibody stains (specificity, signal-to-noise ratio) and concentrations (intensity) were performed by inspecting IMC outputs from several tonsil and breast tissue blocks.

MCD output files were acquired from the IMC machine and all post-hoc analysis was performed using Sakura^60^. Following single-cell segmentation and unsupervised clustering, we identified 10 distinct cell phenotypes from a total of 488,526 cells. These included malignant epithelial cells (CK5+ Basal, CK7+ Luminal, CK8/18+ Luminal, CK+ Epithelial), stromal components (SMA+ stromal cells, CD31+ endothelial cells and general stromal cells), and key immune lineages (CD3+ T-cells, CD20+ B-cells, CD68+ macrophages). We then quantified the engagement between malignant cells and the immune cell populations using a novel graph-based metric, the immune impact score (IIS). Unlike traditional count-based methods for quantifying tumour-infiltrating lymphocytes (TILs), the IIS measures the proportion of the cancer epithelium under direct spatial pressure from T-cells. Spatial pressure was defined as the fraction of epithelial cells within a 30 μm radius to CD3+ T-cells. Complete methodological details and secondary analyses are provided elsewhere ^61^.

### DNA extraction and sequencing

DNA extraction was done using commercially available DNA extraction kits in accordance with manufacturer protocols. For saliva DNA, the entire volume in the Oragene saliva collection tube was used for DNA extraction with the Oragene saliva extraction kit, eluting saliva DNA in ∼200 μL of TE buffer. To separate whole blood into its constituent layers, samples were centrifuged in a free-bucket centrifuge at 1,600 x g for 15 minutes. The top plasma layer was aspirated and aliquoted for long-term storage in vapour phase nitrogen tanks. The buffy coat layer was collected and further purified through erythrocyte lysis and phosphate-buffered saline washes, and resuspended in cell freezing media (50% RPM1, 40 % FBS, 1 0% DMSO) for storage at -80 °C. Cell-free DNA was extracted from 2-4 mL of plasma using either the column vacuum-based QIAGEN Circulating Nucleic Acid kit or the magnetic bead-based cfDNA extraction kit, eluting DNA in 50-60 μL of AVE buffer or dH_2_0 respectively. Tumour FFPE DNA was extracted with the QIAGEN FFPE Extraction Kit, using the recommended QIAGEN deparaffinization solution and eluting DNA in 30 μL of TAE buffer. All extracted DNA samples were quantified with the Qubit dsDNA assay (ThermoFisher Scientific), and temporarily stored at -20 °C prior to sequencing and at -80 °C for long term storage. Libraries were constructed using the Illumina PCR-Free Genome Library Protocol and sequenced to an average depth of 40X genome coverage (Supplementary Fig. 1a).

To identify the CpG modification features for ctDNA detection in TNBC plasma samples, we used modC-WGS to simultaneously profile the genomic and epigenomic landscapes in the cohort. We selected buffy coat, plasma and tumour samples for 31 cases with recurrence, and tumour and plasma samples from a matched number of randomly-selected participants with no recurrence. Following DNA extraction, sequencing libraries were constructed using the evoC 6L sequencing kits versions (biomodal, Cambridge, UK) following the manufacturer protocol. The following input amounts were used for library construction: an average of 18 ng of cfDNA, 67ng tumour DNA and 72 ng buffy coat DNA. Validated controls provided with the library preparation kits were spiked into each sample. These controls consisted of methylated lambda DNA, synthetic oligonucleotides and an unmethylated pUC19 construct, and were used to: (1) verify that the conversion reaction worked as expected on both modified and unmodified C, (2) measure the accuracy of genomic and epigenomic base calling, and (3) normalise data to correct for technical variations between samples. We sequenced a total of 31 buffy coat samples, 88 plasma, and 62 tumour libraries, to a mean genome depth of 7.3X, and additional samples from breast cancer participants that did not meet the cohort inclusion criteria, which were used for building reference matrices for methylation-based ctDNA detection (Supplementary Fig. 1 c,d). Buffy coat samples were sequenced to an average mean depth of 8.4X, tumour samples sequenced to 7.2X and plasma samples had the lowest depth, at 7.0X (Supplementary Fig. 1d and Supplementary Table 3). Cytosine specificity was determined by calculating the fraction of correctly called unmodified Cs of the total expected unmodified Cs in the controls. Sensitivity of C modification detection was calculated as the fraction of total observed C modification of the total expected modified Cs.

### Whole genome sequence processing and genomic analysis

Whole genome sequencing data were processed using GATK best practices workflows (version 4.1.3.0). First, reads were aligned to the hg38 reference genome using bwa-mem 0.7.15-r1140^62^, duplicates were marked and base scores were re-calibrated^63,64^. Somatic short variants, including SNVs and indels, were called using Mutect2 (version 2.2) in matched normal mode^65^. Candidate variants were subsequently filtered to remove likely germline variants, contamination and artifacts using FilterMutectCall and FilterAlignmentArtifacts (version 4.1.3.0). Variant calls were annotated with VEP and additional filtering was applied to data from tumour samples (FFPE or FF) to generate individual-specific profiles of high confidence somatic variants. These filtering criteria included having an overall site read depth of 20, an alternative allele read depth of 7, and minimum allele frequency of 5%. Plasma samples were not subjected to similar variant threshold filters to maximize sensitivity, and analysis-specific filters are discussed below in appropriate sections. For all samples, putative variants needed a minimum depth of 25 reads in the corresponding site of the matched normal with no variant present, and were filtered if they appeared in the 1000 genomes v3 database (https://www.internationalgenome.org/), or gnomAD (https://gnomad.broadinstitute.org/), unless they were annotated as possibly pathogenic by VEP using CLINVAR. From the filtered VCFs of the tumour samples, tumour mutational burden (TMB) was calculated using nonsynonymous variants that appeared in coding sequence defined by MANE transcripts (GRCh38, v1.3^66^), and excluding variants annotated as ‘synonymous_variant’ or ‘coding_sequence_variant’. The TMB value is the number of variants meeting criteria divided by the span of the MANE transcripts coding sequence per 1 MB.

### Copy number alterations in tumours

Total and allele-specific copy number profiles were calculated for each participant-matched tumour-normal pair using Sequenza v3.0.0^67^ and ASCAT 3.1.3^68^, allowing for the identification of LOH, amplification, and loss events. Additionally, tumour ploidy and purity were estimated using both of these tools. Prior to binning and segmentation, bedtools was used to exclude regions overlapping with the ENCODE blacklist (hg38-blacklist.v2.bed.gz^69^) to improve the signal-to-noise ratio. As the mean WGS coverage for tumour samples was 53X (Supplementary Fig. 1a), the recommended window size of 50 bp was used for genome binning for Sequenza CN analysis. For ASCAT, no binning was applied, and segments were identified using the Allele-Specific Piecewise Constant Fitting algorithm applied to the coverage for each SNP used^68^. Sequenza results were then used for CN mutational signature, tumour growth dynamics, and BAF-based ctDNA detection. Copy number profiles from Sequenza were also used to establish if a tumour had undergone a whole genome duplication (WGD) event. A sample was labelled as WGD if Sequenza estimated a ploidy ≥ 4 and if the copy number of the major allele had a weighted (by segment size) mean copy number ≥ 2 for at least half of the chromosomes. For each participant tumour sample, significant amplification of arms was determined using Z-scores (excluding p-arms or acrocentric chromosomes 13, 14, 15, 21, 22), where the Z-score of an arm was calculated as its weighted (by segment size) mean CN minus the total weighted CN of all arms divided by the weighted SD. A similar approach was used to determine significantly amplified genes for a list of 40 breast cancer associated genes, where a Z-score for each gene was calculated from its weighted CN minus the total weighted CN of all target genes divided by a weighted standard deviation. Arms or genes with a Z-score ≥ 1.96 were considered amplified, whereas those with a weighted CN between 0.5 - 1.5 were considered a “shallow deletion”, and those with a weighted CN < 0.5 a “deep deletion”.

### Structural variant calling

Genomic rearrangements in participant tumour samples were detected using consensus calls by at least two of three somatic structural variant (SV) callers—Manta v1.1.0^70,71^, LUMPY v0.2.13^70^, and GRIDSS v2.13.2^72,73^ using participant-matched tumour-normal pairs using the best practices settings for each caller. Predicted variants for each caller were then subset to include only the variants passing each caller’s filter somatic and call quality criteria. Since different SV callers use different specifications of SV positions, we used Viola^74^ to standardize the SV candidates passing filters from each of the callers into a single, defined specification. To further improve the accuracy of the call set, the standardized variants >30 bp were merged using SURVIVOR v1.0.6^72,75^. Merging criteria included a maximum pairwise distance between breakpoints of 100 bp with strand agreement. The merged set was then used for downstream mutational signature and chromothripsis detection analyses.

### Mutational signatures and HRD status of participant tumours

Genomic variants (filtered SNVs, indels, and SVs) were used to run the CHORD algorithm to evaluate tumour homologous repair deficiency (HRD) status^26^. We first used the default parameters for the command ‘extractSigsChord’, and a reference genome setting of ‘BSgenome.Hsapiens.UCSC.hg38’, followed by the command ‘chordPredict’ with default values and 200 bootstrap replicates.

Breast cancer tumours can be further classified into subtypes, called integrative clusters, IntClusts, based on their genomic driver events, as well as copy number and transcriptomic profiles^19,76^. A recent tool, CopyClust, has been developed for improved IntClust assignment based on copy number alterations alone^77^. We utilized Sequenza-derived copy number profiles as inputs for CopyClust, allowing us to assign IntClust groups and classify the cohort tumours into molecular subtypes.

SigProfilerExtractor^78^ was used to extract single base substitution (SBS) and indel (ID) signatures using the filtered variant calls. All tumour samples were processed together with the following settings: minimum of 1 signature, maximum of 10 signatures, hg38 reference genome, 1,000 NMF replicates, a minimum of 100,000 NMF iterations, average stability threshold set to 0.9, and a minimum stability threshold of 0.5. Similarly, somatic filtered CN and filtered consensus SV calls from cohort tumour samples were grouped and formatted into COSMIC mutation matrices using SigProfilerMatrixGenerator v1.3.5. The resulting matrices were then used for assignment of tumour SV and CN patterns to known COSMIC v3.4 CN and SV signatures using SigProfilerAssignment v1.0.1. Finally, signatures were extracted *de novo* using SigProfilerExtractor v1.2.4, and decomposed to known signatures using the following NMF settings: minimum of 1 signature and a maximum of 12, 100 NMF replicates with a minimum of 10,000 iterations and maximum of 1,000,000 iterations. Matching to known signatures was implemented using an NNLS. All tumour samples were processed together.

Combining SV and CNA calls, we used ShatterSeek^79^ to detect chromothripsis events in cohort tumours. Following PCAWG criteria, we categorized the predicted chromothripsis events by high and low confidence. Events were assigned as high confidence where there were ≥ 7 contiguous oscillating CN segments, fragment joins test *p*-value < 0.2, and (i) events with ≥ 3 interleaved intrachromosomal SVs and ≥ 4 or interchromosomal SVs or (ii) ≥ 6 interleaved intrachromosomal SVs. Low confidence chromothripsis events were events with 4, 5 or 6 adjacent oscillating CN segments and fragment joins test *p-*value < 0.2 and ≥ 6 interleaved intrachromosomal SVs. Other events were not included as likely chromothripsis events.

### Survival, lead-time and statistical analysis

We tested for significant differences in baseline clinical covariate and tumour characteristics between ADJ and NAT treatment arms. Continuous variables were assessed using the Mann-Whitney U test and categorical values were evaluated using the chi-square test. All the statistical tests were two-sided, unless otherwise specified. Differences between groups were considered statistically significant if *p* < 0.05, and analyses were performed using R. No statistical method was used to predetermine sample size.

We used Cox proportional hazards models to evaluate the effect of predicator variables, including clinical covariates, genomic tumour characteristics and ctDNA detection status, on recurrence-free survival and cancer-specific survival. We focused our residual disease analysis on the first plasma sample collected after primary treatment end, as well as the latest available sample for participants without cancer recurrence, and the latest available sample collected prior to clinical recurrence diagnosis for participants with eventual metastatic or local recurrence. For RFS, the time interval used was the number of days between the date of the last primary chemotherapy or surgery and date of local or distal recurrence diagnosis or last medical oncology clinical visit. For cancer-specific survival, the time interval used was the number of days between the date of primary cancer diagnosis and date of death where the cause of death was cancer or the date of the last medical oncology clinical visit. For survival analyses using ctDNA detection as a predictor variable, in cases where multiple samples were collected following primary treatment completion and prior to recurrence diagnosis, a case was considered to be ctDNA positive if at least one of these samples was above the detection threshold. Time intervals in KM plots are expressed in years for ease of interpretation. Survival analysis and hazards models were performed and visualized using the forestmodel, survminor and survival packages in R.

We used the lme4 package in R to fit a linear mixed effects model (LMM) to investigate whether genome-wide CpG hydroxymethylation percentage differed based on sample type and participant clinical covariates or tumour genomic characteristics. To account for multiple samples sequenced per participant, we included random intercepts for each participant. We used a log(hmC_percentage + 1) transformation for model fitting. Diagnostic plots were used to check model assumptions (Supplementary Fig. 8 e-f). The Q-Q plot revealed minor deviations at tails, which suggests departure from strict normality. However, given the larger sample size, this deviation is generally acceptable. To examine the effect of sample type and clinical covariates or tumour characteristics on the overall genome-wide CpG methylation proportion, we fit a Beta GLMM with a logit link function using the glmmTMB package in R. The methylation proportions were first converted from a percentage to a proportion on 0-1 scale. We allowed the dispersion parameter to vary by sample type to account for heteroskedasticity across different tissues of origin. Additionally, we included random intercepts for each participant, as multiple samples were included for each participant. Diagnostic plots were used to assess goodness-of-fit of the models (Extended Fig. 4a, Extended Fig. 5a). Model validity was evaluated using the DHARMa package in R. Model interpretation and visualization was done using the marginaleffects, ggstats and ggplot2 packages in R.

### ctDNA signal detection and tumour fraction estimation in plasma

#### Tumour signal detection in plasma samples using participant-specific mutations

SNV and indel variants in tumour samples were used as a basis to look for signals of ctDNA in participant plasma. Variants detected in plasma cfDNA using Mutect2 were filtered to a minimum depth of 20 reads and an alternative allele depth minimum of five reads. Additionally, variants were retained if they appeared in the filtered list of variants of the corresponding tumour. Next, to minimize false positives, variants in low complexity regions (based on low sequence entropy and kmer diversity 10 bp up/downstream surrounding a variant and homopolymers runs of at least four bases) were removed. Lastly, to confidently infer that a plasma sample contained ctDNA signal, we employed a threshold that a plasma sample must have at least five variants in common with a tumour to be considered ctDNA positive (Extended Fig. 3b,c). Tumour and plasma allele frequencies of variants in samples above and below this threshold were compared with a linear mixed effect model, using a random effect to account for the paired sampling of variants in both tissues within participants.

#### ctDNA detection using the MRD-EDGE-CNV BAF module

The CNV module of MRD-EDGE has been successfully used to detect ctDNA in plasma samples from participants with breast cancer^5^. Particularly, the MRD-EDGE BAF classifier exhibits strong performance independently of other CNV classifier modules (read depth and fragment length entropy) in breast cancer, colorectal cancer and admixture samples^5^. We therefore applied the MRD-EDGE BAF classifier on serially-collected plasma samples to detect residual disease in our TNBC cohort by estimating allelic imbalance at genome-wide SNPs. As we used a tumour-informed approach for ctDNA detection, we used tumour CN segments as the participant-specific CNA map. To this end, segments from autosomal regions of the genome that were at least 1.5 Mb in size and were >5 Mb away from the centromere. Segments with B allele CN of 0 were assigned as LOH, segments with depth ratios between 0.8 and 1.2 were defined as neutral, those with depth ratios > 1.2 were labelled as amplifications, and segments with depth ratios < 0.8 were defined as deletions. The corresponding germline SNPs identified in each participant’s normal samples were filtered to exclude variants within the ENCODE blacklist regions and remove outliers as previously described^5^. The resulting BAF score for each participant’s plasma sample was converted to a Z-score, and a Z-score > 95% specificity threshold of the control distribution was set as the threshold for ctDNA detection. We used two control distributions to establish ctDNA positivity: (i) healthy control plasma from individuals without cancer and (ii) post-treatment plasma samples from breast cancer participants without recurrence and excluded from the main analysis cohort. Since the healthy control plasma samples did not have a matched normal or tumour, germline SNPs were called on the plasma samples and major allele profile was randomly selected.

#### Estimating tumour fraction in plasma using ichorCNA

For all plasma samples sequenced with WGS and modC-WGS, tumour fractions were estimated using ichorCNA^27^. Briefly, readCounter was used to generate the tumour fraction was calculated using ichorCNA, readCounter was used to estimate copy number by calculating the read depth in non-overlapping 1 Mb windows across autosomal chromosomes. The minimum read mapping quality was set to 20. The resulting read counts were then GC and mappability corrected using HMMcopy, and subsequently used to estimate TF, segment the genome, and identify large CNAs using ichorCNA. A hg38 panel of normals was used as a reference to establish a noise baseline.

### CpG modification-based tumour fraction estimation in plasma cfDNA using MOD-SQUARES

#### Differential methylation and hydroxymethylation region calling

We identified differentially modified regions using a region-based framework in which CpG sites were aggregated within candidate genomic segments and tested for between-condition differences using logistic regression^80^. We pre-segmented the genome by merging adjacent CpG sites that were closer together than a maximum distance threshold. When a gap exceeded this threshold, it defined the boundary of a new candidate region. The Presegmentation threshold was 1000 bp for 5-methylcytosine (5mC) region calling and 2000 bp for 5-hydroxymethylcytosine (5hmC) region calling.

For each sample and candidate segment, read counts were aggregated across CpG sites. Modified counts were defined as the number of sequencing reads covering each CpG site whose cytosine call was assigned to the 5mC state for 5mC analyses, or to the 5hmC state for 5hmC analyses. Total cytosine counts were defined as the number of reads at the same CpG site that yielded a cytosine-state assignment. The counts were summed across CpG sites within each candidate region for testing. Differential modification was tested per segment using a binomial logistic regression model of aggregated modified counts out of aggregated total cytosine counts, with group as the primary effect. Statistical significance of the group effect was assessed using a Wald test to obtain *p*-values, followed by Benjamini–Hochberg correction to obtain FDR-adjusted *q*-values. Regional log2 fold changes were calculated from the ratio of pseudocount-adjusted modification fractions between sample types. Median signed log2 fold changes and directional proportions were calculated across significant regions (*q < 0.05*). Downstream analyses were performed on regions in the autosomal and X chromosomes. The MOD-SQUARES analysis workflow, including reference construction, CpG feature selection, tumour fraction estimation, and validation procedures, is available at https://github.com/molonc/mod-squares.

#### CpG-level modification quantification

At each CpG site, cytosine modification was quantified as a beta value (β), defined as the ratio of reads with a modified cytosine call (modC, referring to either 5mC or 5hmC) to the total number of reads yielding a cytosine-state assignment at that position:

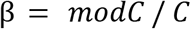

where *C* is the total cytosine read count at that site. CpG sites with zero coverage were assigned β = 0. This quantification was performed independently for 5mC and 5hmC, producing β matrices for both modification types across all sample types. We assessed CpG retention across coverage thresholds of 1×, 2×, 3×, 5×, 10×, 15× and 20× (Supplementary Fig. 10). After removing sites with <5× coverage, approximately 12–14 million CpGs were retained across buffy coat, tumour and plasma samples (Supplementary Fig. 10). CpG retention decreased substantially at higher coverage thresholds, particularly between 5× and 10×. We therefore selected a minimum coverage of 5× for downstream analyses to retain a sufficient number of informative CpG sites while limiting the effect of low read coverage.

#### Gene-level CpG modification summaries

The CpG-level β values within each gene were averaged to obtain one gene-level β value per sample. When multiple samples were available for the same individual, values were first averaged per participant ID to avoid overweighting participants with multiple samples. For each sample type, the final per-gene value was calculated as the median across all participant IDs and used to visualize sample-type-specific methylation patterns across selected genes.

#### Selection of informative differentially modified regions

DMRs identified between buffy coat and FFPE tumour samples were ranked to prioritize those with the greatest discriminative power for deconvolution. For each DMR, a combined score *S* was computed as the product of its negative log*₁₀*-transformed FDR-adjusted *q*-value and the absolute difference in mean modification level between conditions:

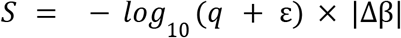

where *q* is the Benjamini–Hochberg-adjusted q-value for the DMR, ε = 10^-10^is a small constant for numerical stability, and |Δβ| is the absolute difference in mean beta value between the reference groups (buffy coat and tumour). Regions were ranked by *S* in descending order and the top *n* were kept, to penalize regions with weak statistical support or small modification differences, and reward significant regions with strong between-group separation. The primary deconvolution analyses used the top 10,000 ranked regions for 5mC and 40,000 for 5hmC.

#### CpG site extraction and stability filtering

CpG sites falling within the selected DMRs were identified by intersecting the genomic coordinates of each CpG site against the DMR boundaries. This was performed chromosome by chromosome such that all CpG positions were tested for overlap with any selected DMR on that chromosome, and sites falling within at least one DMR boundary were kept. This produced a set of DMR-associated CpG sites.

To select CpG sites with stable modification signals within each reference group, a within-condition variability filter was applied. The standard deviation of β values across samples was computed separately within the buffy coat group and within the tumour group at each candidate CpG site. Sites with a standard deviation above σ_thresh within a given group were excluded from that group’s reference profile, since high within-group variability is more likely to reflect technical noise or biological heterogeneity than a reproducible modification signal characteristic of that sample type. The final set of informative CpG sites was taken as the union of sites that passed the filter in either group, so we retained loci that were stable in at least one reference group even if the other group was more heterogeneous.

#### Construction of the reference modification matrix

For each reference group, mean β values were calculated across all samples at each of the N informative CpG sites, yielding mean modification vectors μ*^BC^* and μ*^T^* for the buffy coat and tumour groups, respectively. Each vector was independently min-max normalized to the [0, 1] interval:

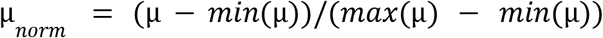

Since buffy coat and tumour tissue exhibit systematically different absolute modification levels, this normalization ensures that deconvolution is driven by the spatial pattern of modification across CpG sites rather than global amplitude differences, meaning, it removes global differences in absolute modification level between sample types while preserving the relative modification pattern across CpG sites. The two normalized vectors were concatenated column-wise to form the reference matrix *R* of dimensions *N* x 2, where each row corresponds to one informative CpG site and the two columns represent the reference profiles.

For each plasma cfDNA sample, β values were computed at the same *N* informative CpG sites and min-max normalized, yielding a normalized cfDNA modification vector *y* of length *N*.

#### Tumour fraction estimation by non-negative least squares

Tumour fraction was estimated for each plasma cfDNA sample by non-negative least squares (NNLS) regression, an approach well suited to mixture problems in which all component contributions must be non-negative. For each sample with normalized modification vector *y*, we solved:

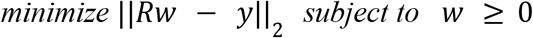

where *w* = (*w^BC^*, *w^T^*)ᵀ are non-negative scalar weights on the buffy coat and tumour reference profiles, respectively. Raw weights were then normalized by their sum to yield estimated fractional contributions. The normalized weight *w^T^_norm_* was taken as the raw estimated tumour fraction for that sample.

#### Calibration of the tumour fraction detection threshold

Non-negative least squares regression can produce non-zero tumour fraction estimates in plasma from individuals without cancer as (i) buffy coat does not perfectly represent healthy plasma cfDNA, which includes minor contributions from multiple tissue types and varies between individuals, and (ii) FFPE samples have variable tumour purity (Supplementary Table 2), where low tumour purity samples shift the reference toward non-malignant methylation patterns that overlap with healthy cells. Therefore, used a detection threshold that was derived empirically to define the noise floor of the framework, following the approach used in the MRD-EDGE^CNV^ plasma whole-genome sequencing-based ctDNA detection^5^. The full MOD-SQUARES pipeline was applied to 32 healthy donor plasma samples from 12 donors. The distribution of raw estimated tumour reference weights in this set was used to define a threshold *θ* at the 95^th^ percentile, ensuring that fewer than 5% of healthy control samples exceed the detection threshold.

#### In silico mixture generation for validation

To assess the sensitivity and accuracy of MOD-SQUARES across a range of tumour fractions, in silico mixture samples were generated from the reference profiles at known mixing proportions, providing a ground-truth benchmark against which deconvolution estimates could be evaluated. This approach is consistent with established practice in ctDNA assay validation, where performance is benchmarked using in silico admixtures or dilution series at known tumour fractions^5,6,27^.

For a known tumour fraction *f^T^* ∈ [0, 1] and healthy fraction *f^H^*= 1 − *f^T^*, the mixture raw counts at each CpG site were computed as weighted combinations of the reference counts:

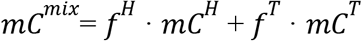

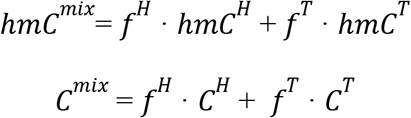

The mixture beta values were then computed as:

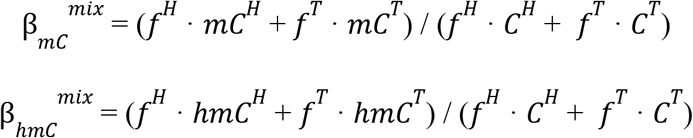

with β = 0 at sites with zero coverage. This deterministic mode produces noise-free expected modification profiles representing the ground truth for a mixture proportion. To simulate the stochastic nature of sequencing data, a binomial sampling mode was also implemented. The expected modification probabilities were first computed from the deterministic mixture counts:

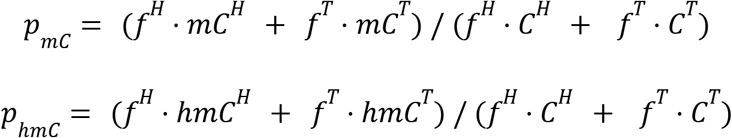

Read counts were then sampled from binomial distributions, using the expected mixture coverage and the corresponding probabilities as parameters:

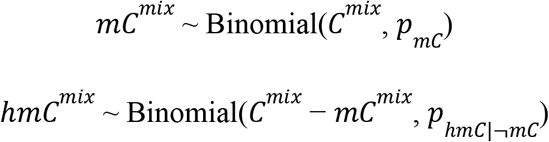

where *p_hmC|¬mC_ = p_hmC_ /* (1 - *p_mC_*) is the conditional probability of hydroxymethylation given the absence of methylation. Observed beta values were computed from the sampled counts:

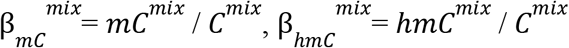

This binomial mode introduces realistic count-level noise reflecting the stochastic sampling inherent to sequencing. Mixture samples were generated at tumour fractions spanning 0-100%, with fine resolution at clinically relevant lower tumour fractions. To evaluate the effects of feature selection and within-group variability filtering on tumour-fraction recovery, we assessed five sets of top-ranked regions (10,000, 20,000, 30,000, 40,000 and 50,000) across three within-group standard deviation thresholds (σ = 0.10, 0.15 and 0.20). These settings were evaluated independently for 5mC and 5hmC using both deterministic and binomial mixture-generation approaches, yielding 30 parameter combinations per modification type. Performance was assessed using mean absolute error (MAE) and the coefficient of determination (R²) between estimated and known tumour fractions.

#### Genomic annotation of differentially methylated regions

Genomic feature BED tracks for hg38 were generated from three sources: Ensembl GRCh38 gene annotations (release 112 GTF) for gene features (exons, introns, UTRs, TSS, promoter and upstream windows, and intergenic complements), UCSC hg38 cpgIslandExt for CpG islands and derived shores (0-2 kb) and shelves (2-4 kb), and ENCODE GRCh38 cCREs by retaining enhancer-like signature (ELS) elements as enhancers. All tracks were restricted to canonical chromosomes (chr1-22, chrX), converted to BED 0-based coordinates, and sorted and merged to non-overlapping intervals using BEDTools.

#### Discriminative performance evaluation of tumour fraction estimates

To test whether MOD-SQUARES tumour fraction estimates distinguish plasma cfDNA from individuals without cancer from cfDNA from individuals with recurrent or metastatic disease, we evaluated deconvolution-derived tumour fraction as a continuous discriminative score in controls with no cancer (n = 23) and participants with recurrent or metastatic disease (n = 22). Performance was assessed using AUROC and average precision across the main parameter settings, including within-condition variability filters and the number of top-ranked regions retained.

#### Reference construction and robustness assessment

We compared 5mC-based tumour-fraction estimates from individual-specific and cohort-derived references across 77 cfDNA samples from 42 participants. Individual-specific references were constructed using each participant’s matched tumour and buffy coat specimens, with the top DMRs selected independently for each participant. Both approaches used the MOD-SQUARES framework. Within-class CpG variability was estimated across samples in the cohort-derived reference, whereas individual-specific references contained one tumour and one buffy coat sample per participant.

The robustness of the cohort-derived reference was evaluated using leave-one-individual-out and bootstrap analyses. For leave-one-individual-out analysis, each participant’s matched tumour and buffy coat samples were excluded, and the reference was reconstructed, including DMR selection and CpG variability filtering, before re-estimating tumour fractions for their cfDNA samples. For bootstrap analysis, reference participants were sampled with replacement 150 times, and all cfDNA samples were deconvolved against each resampled reference.

#### Methylation-based inference of tumour evolutionary dynamics

Tumour evolutionary dynamics were inferred using EVOFLUx^32^, a Bayesian framework estimating tumour growth rates and evolutionary age from fluctuating DNA methylation. We applied the neutral model to 5mC profiles from FFPE TNBC generated by biomodal six-letter sequencing. Input parameters for the EVOFLUx run included the participant age at diagnosis for the age estimate and Sequenza-defined cellularity for tumour purity. Sequenza estimates tumour cellularity (purity) and ploidy simultaneously using a maximum a posteriori probabilistic model, based on BAF and depth ratio of tumour-normal pairs. Out of 60 samples with available methylation data, 42 met the purity threshold of > 40% and were selected for downstream inference.

Candidate fluctuating CpGs (fCpGs) were defined as autosomal sites with ≥ 5 reads in all 42 tumours and a mean methylation fraction (β) of 0.40 - 0.60. Sites were ranked by across-tumour standard deviation, and panels of the top 100, 250, 500 and 1,000 fCpGs were evaluated. The top 500 were selected based on posterior precision and computational cost (Supplementary Fig. 12). To minimize copy-number and allelic-imbalance confounding, the selected panel was intersected with balanced-diploid segments for each tumour. Balanced-diploid segments were defined as Sequenza segments with a total copy number of 2 and an equal representation of alleles A and B (1 copy each) to exclude regions with copy-neutral gains, losses, or loss of heterozygosity (cn-LOH). Tumours meeting the threshold of ≥100 retained fCpGs were included. Methylation fractions were clipped to [0.10, 0.90] to avoid numerical instability.

The EVOFLUx model was fitted independently to each tumour using dynesty v1.0.1 nested sampling (100 live points, random-walk sampling, multi-ellipsoid bounds, stopping tolerance dlogz = 5), default priors and 500 simulated loci per likelihood evaluation. Growth rate (θ) and tumour age were summarized as posterior medians and 90% credible intervals (5th–95th percentiles). For posterior predictive checks, 1,000 parameter sets per tumour were used to simulate methylation profiles matching the observed locus count. Observed and simulated methylation distributions were compared across 15 equally spaced bins, with predictive intervals defined by the 5th–95th percentiles of simulated histogram densities.

## Data Availability

Whole genome and CpG modification whole genome sequencing data as well as short variant files have been deposited at the EGA under the accession number EGAS50000002139.

## Code Availability

The Python scripts used for MOD-SQUARES methylation-based tumour fraction estimation and associated analyses are publicly available at https://github.com/molonc/mod-squares.

## Acknowledgements

The authors are deeply grateful to patients, their families and caregivers for their invaluable participation, without which this work would not be possible. We thank Trevor A. Graham for reviewing our implementation of EVOFLUx and providing helpful suggestions on its usage. This project was supported by the BC Cancer Foundation, the Terry Fox Research Institute’s Marathon of Hope Cancer Centres Network (MOHCCN), the Breast Cancer Research Foundation (BCRF-24-180, BCRF-25-180, BCRF-26-180), and the University of British Columbia. S.A. holds the Nan and Lorraine Robertson Chair in Breast Cancer and is a Tier 1 Canada Research Chair in Molecular Oncology (CRC-2021-00205). Additional funding was provided by the Susan G. Komen Leadership Grant (SAB180007), the Carolyn Baker Triple Negative Breast Cancer Fund (0BRRG004). Computing resources were funded in part by Microsoft Azure credits from the Cascadia Data Alliance.

## Author contributions

K.G., S.A. designed the overall research project and oversaw the execution. E.Z and S.A. designed the analytical framework and E.Z. led the overall data analyses. A. Sarvar designed, developed and validated MOD-SQUARES, performed the epigenomic analyses, and conducted methylation-based inference of tumour evolutionary dynamics. E.K. oversaw patient consenting, coordinated and performed clinical sample retrieval and clinical data retrieval coordination. E.Z., B.F., M.C., J.T., A.H., K.L., K.Z., J.E., A.M. and D.L. performed genomic and statistical analyses. T.H. conducted IMC data analysis and E.L provided supervision on IMC data interpretation. V.C., E.K., J.D., S.B., A. Gama, B.M., C.F. and A.R. processed and analyzed biological samples, and V.C, E.K. and C.O. carried out sequencing experiments. K.G., W.dB., N.L., C.L., C.S., T.S., A. Srikanthan, D.V., A. Gurjal, J.S., S.T., S.R., V.B. and A.C. and members of the B-PRECISE Clinical Investigators contributed to participant accrual and E.K., K.G., W.dB., N.L., B.P.-P., J.M. and Z.M. curated clinical information and provided clinical interpretation. S.A., E.Z., A. Sarvar, B.F., and E.K. prepared the manuscript with input from all co-authors. All authors reviewed and approved the manuscript.

## Conflict of interest

S.A. is a co-founder and director of Genome Therapeutics Ltd. All other authors declare no potential conflicts of interest. Microsoft had no role in study design, data analysis, or the decision to publish.

## B-PRECISE Clinical Investigators

Simon Baxter^1^, Sylvie Bourque^2^, Theresa Chan^2^, Stephen Chia^3^, Kaethe Clarke^1^, David W. Fenton^4^, Leathia Fiorino^4^, Suzana Gilmour^3^, Edward Hardy^1^, Daniel Khalaf^3^, Doran Ksienski^4^, Feng Xiao Lan^4^, Nathalie Levasseur^3^, Lee Ann Martin^2^, Thao Nguyen^5^, Gary Pansegrau^3^, Zia Poonja^4^, Moira Rushton^3^, Wen Wen Shan^5^, Marianne Taylor^6^, Delilah Topic^1^, Dorothy Uhlman^5^, Joanna Vergidis^4^, Tamana Walia^5^, Dante Wan^6^, Alison Weppler^3^, Frances Wong^2^

1. Medical Oncology, BC Cancer - Kelowna, 399 Royal Ave, Kelowna
2. Medical Oncology, BC Cancer - Surrey, 13750 96 Ave, Surrey
3. Medical Oncology, BC Cancer - Vancouver, 600 W10th Avenue, Vancouver
4. Medical Oncology, BC Cancer - Victoria, 2410 Lee Ave, Victoria
5. Medical Oncology, BC Cancer - Abbotsford, 32900 Marshall Rd, Abbotsford
6. Medical Oncology, BC Cancer - Prince George, 1215 Lethbridge St, Prince George

biomodal Ltd. 2025. “API reference, modality 0.16.1 documentation.” https://modality-docs.biomodal.com/modality.html

## Extended Data Figures

**Extended Data Fig. 1.**
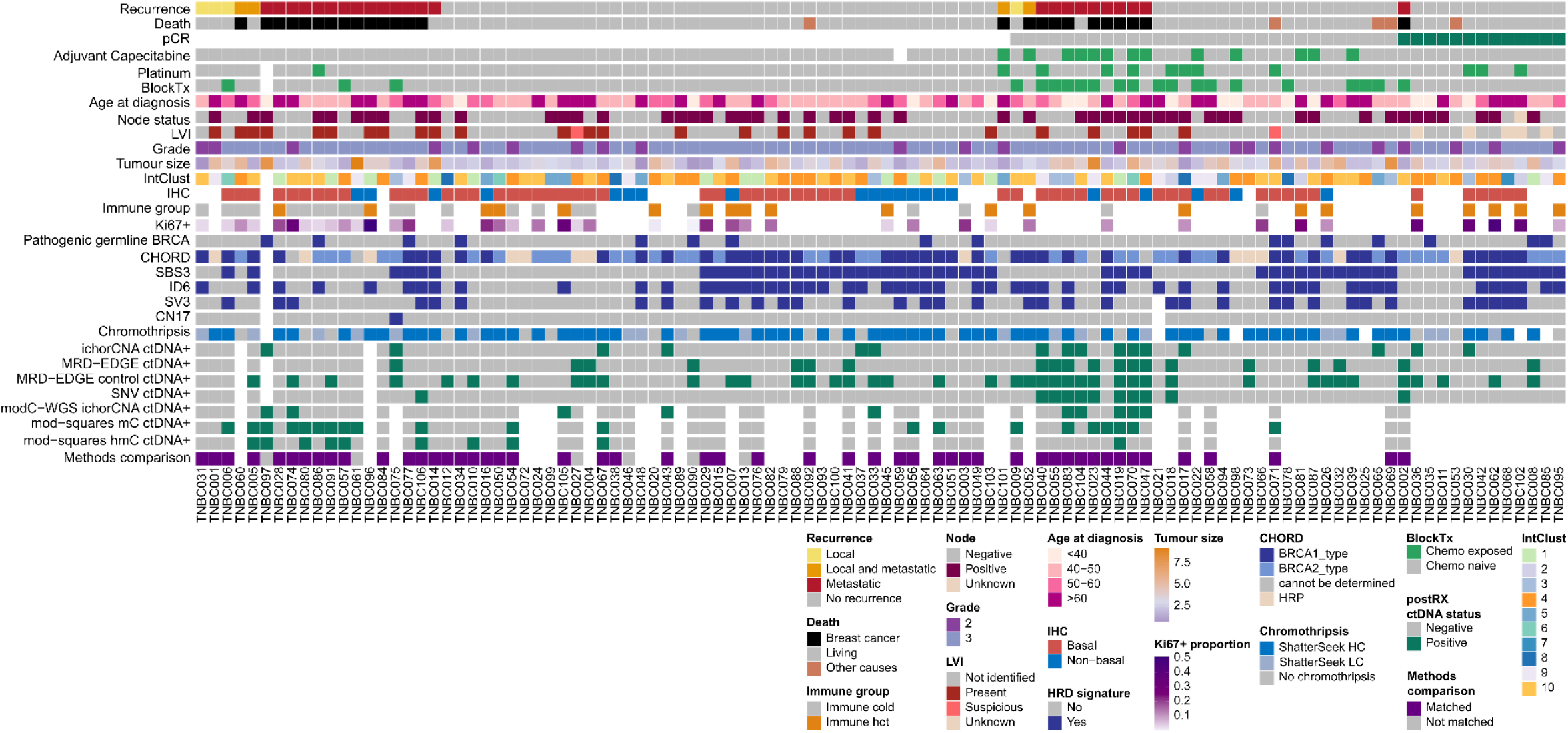
Summary of TNBC cohort clinical attributes, genomic characteristics of the and primary tumour, as well as ctDNA detection status in samples collected for MRD assessment.

**Extended Data Fig. 2.**
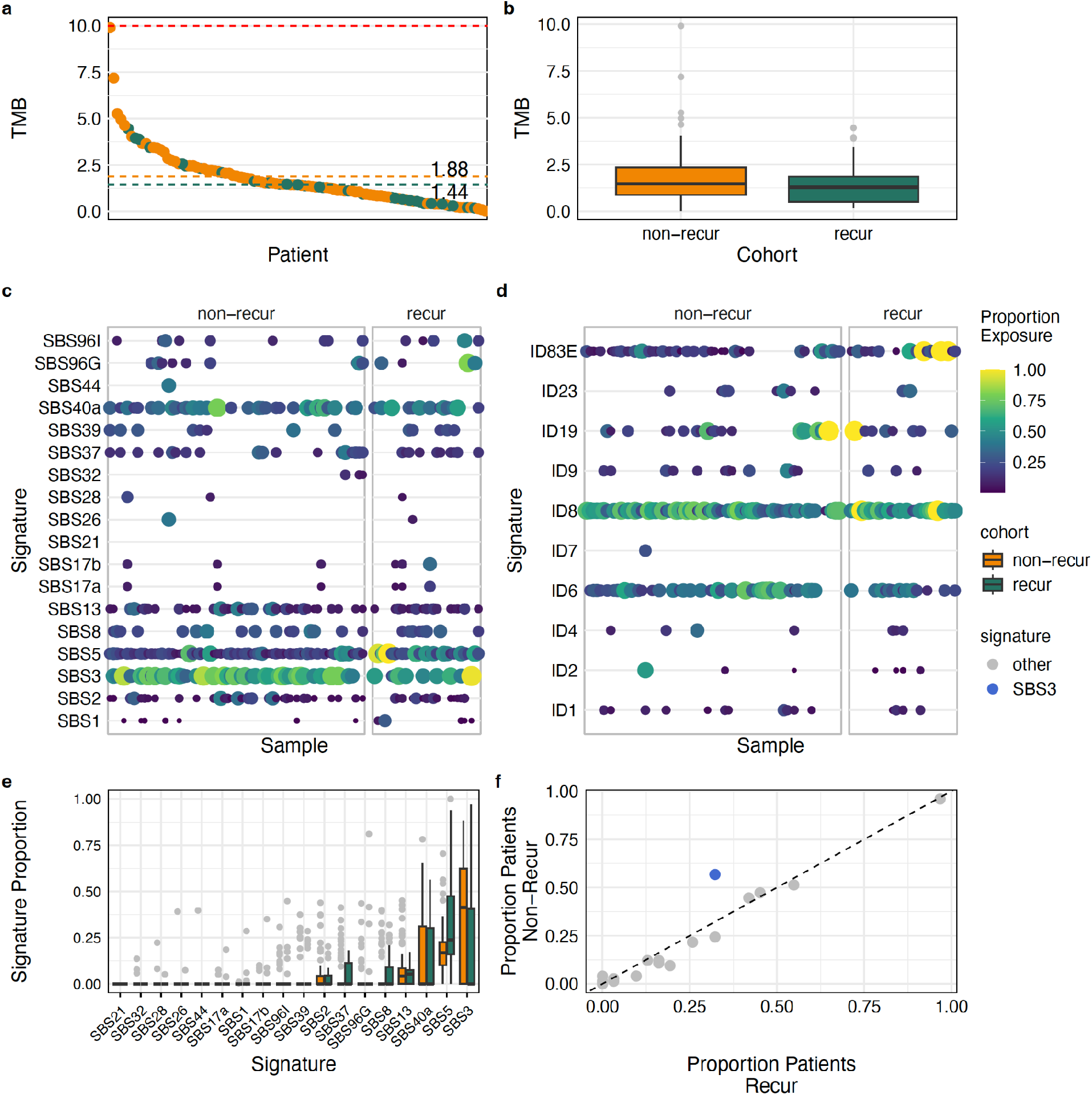
Tumour mutational burden and mutational signatures in recurrence and non-recurrence cohorts. (a) Tumour mutational burden (TMB) across individual participants, ordered by decreasing TMB and coloured by recurrence status. Dashed lines indicate mean TMB for recurrence and non-recurrence groups, and the red dashed line indicates a TMB of 10 mutations/Mb. (b) Distribution of TMB in recurrence and non-recurrence cohorts. Proportional contributions of (c) single-base substitution (SBS) and (d) insertion/deletion (ID) mutational signatures across tumour samples. (e) Distribution of SBS signature exposures in recurrence and non-recurrence cohorts. (f) Proportion of participants with non-zero signature exposure in each cohort, with SBS3 highlighted in blue. The dashed line indicates equal proportions between cohorts.

**Extended Data Fig. 3.**
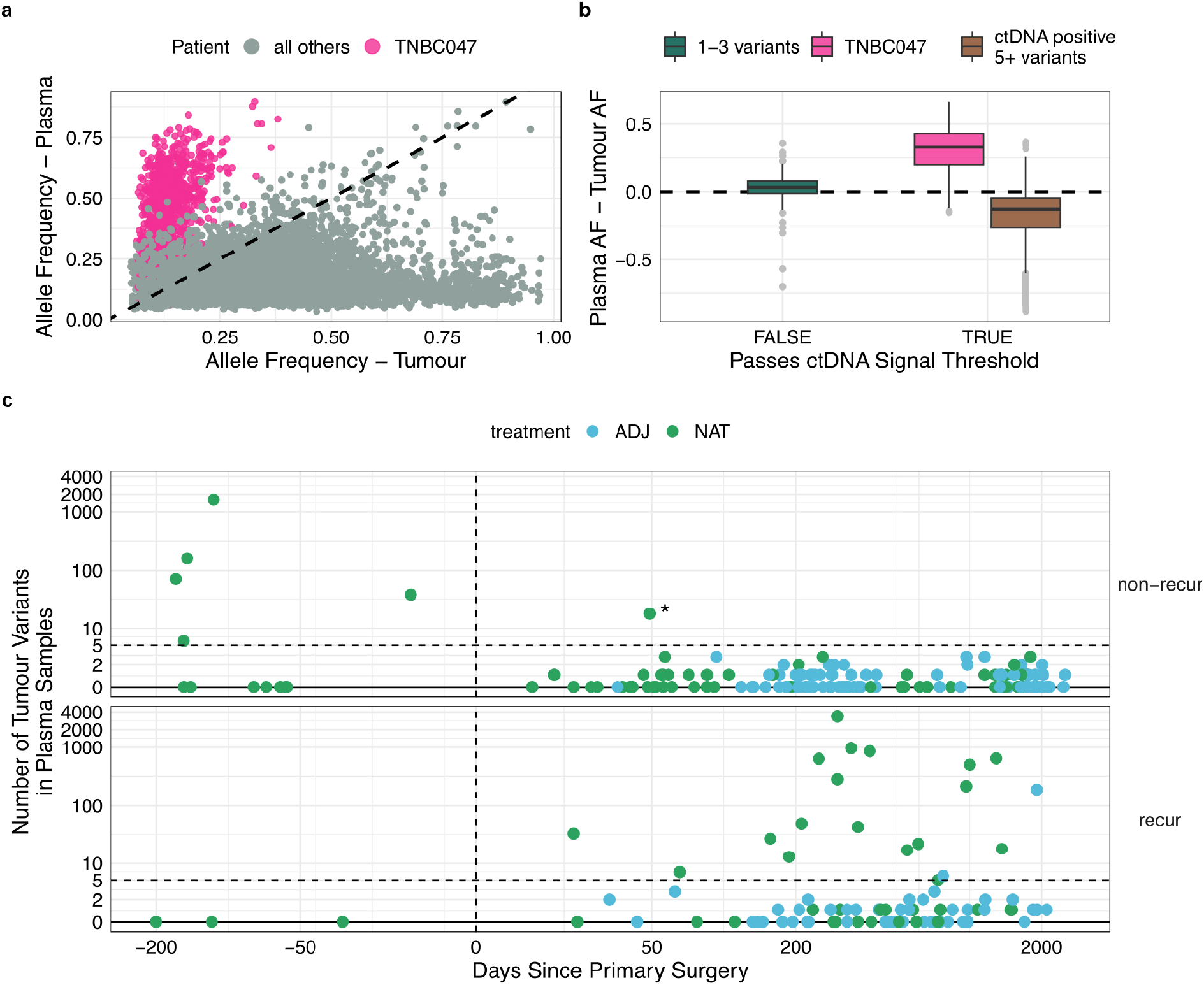
Tumour variants detected in plasma samples. (a) Comparisons of observed allele frequencies (AF) between shared variants, in plasma and corresponding participant tumour samples. TNBC047 is an outlier, with one plasma sample showing many variants in common with the tumour sample, generally at higher AFs. This participant had visceral and skeletal disease recurrence. (b) The difference in allele frequencies of variants in-common between plasma and corresponding tumour samples, distinguishing plasma samples meeting the 5 variant threshold of a positive ctDNA signal, and those below that threshold (with 1–3 variants only). (c) Numbers of tumour variants detected in plasma samples for the recurrence (recur) and non-recurrence (non-recur) cohorts. The datapoint with the adjacent * is a non-recurrence participant that, post-surgery, received radiation therapy for lesions still present, and this plasma sample was collected during that treatment interval.

**Extended Data Fig. 4.**
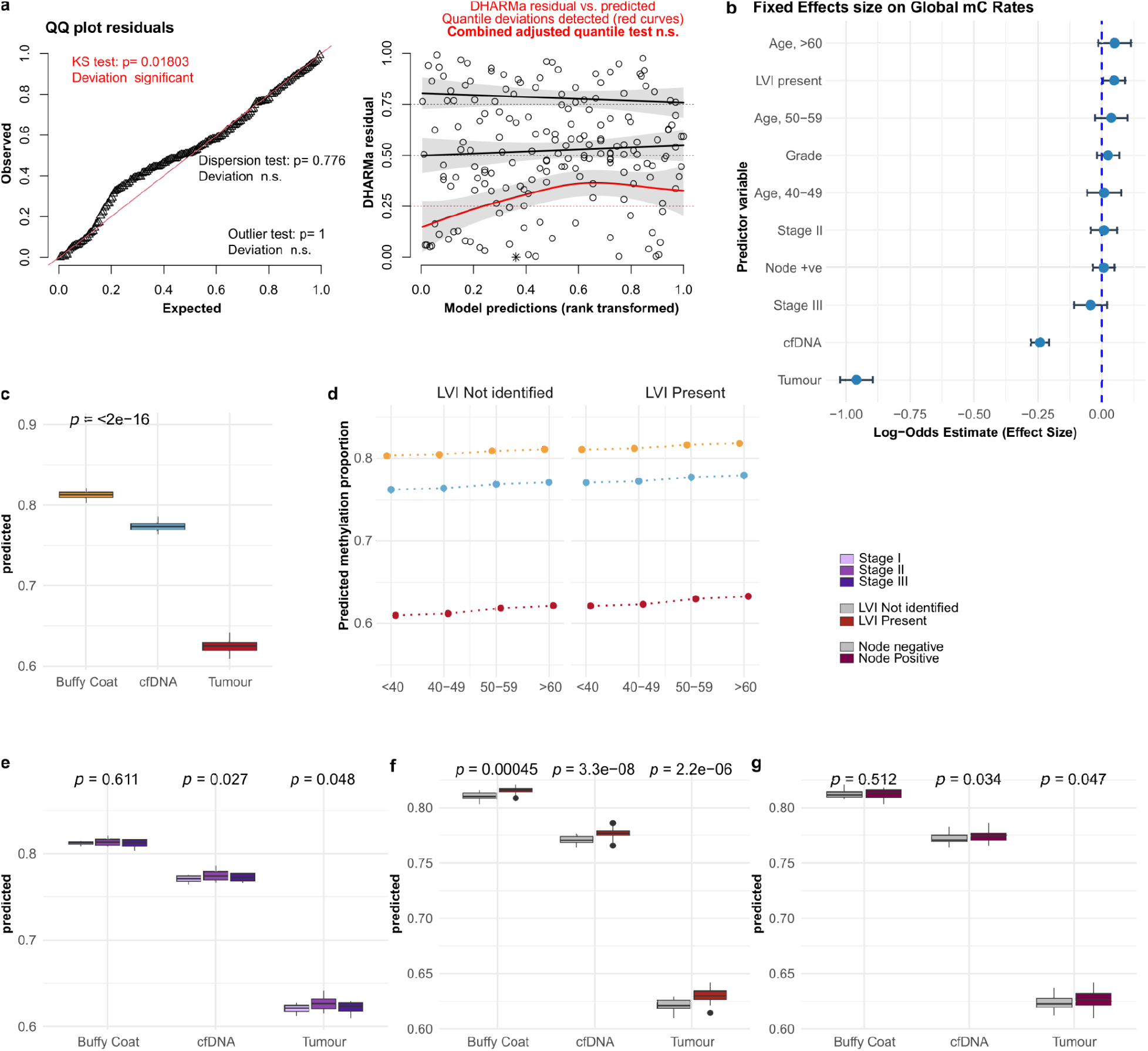
Effects of clinical variables on global 5mC rates across sample types. (a) Residual variance scaled appropriately with the mean (dispersion test, *p* = 0.776), and no outliers were detected (outlier test, *p* = 1.0). While a highly sensitive Kolmogorov-Smirnov test detected a minor quantile deviation at the lower bound (*p* = 0.01803), the overall combined adjusted quantile test remained non-significant, indicating that the fitted mixed-effects beta regression model accurately captures the underlying data structure. (b) Fixed-effect estimates for the final mixed-effects beta regression model. Points represent the conditional point estimates (log-odds) for each predictor, and error bars denote the 95% confidence intervals. (c) The fitted model overall 5mC predictions demonstrate a significant shift in the expected proportion based on sample type. (d) Predicted 5mC rates within different sample types, by LVI status and by age at diagnosis. Within-sample type differences in predicted 5mC by (e) tumour stage, (f) LVI status and (g) node status. The *p*-values indicate the result of a global non-parametric Kruskal-Wallis test, evaluating overall differences across groups within each sample type.

**Extended Data Fig. 5.**
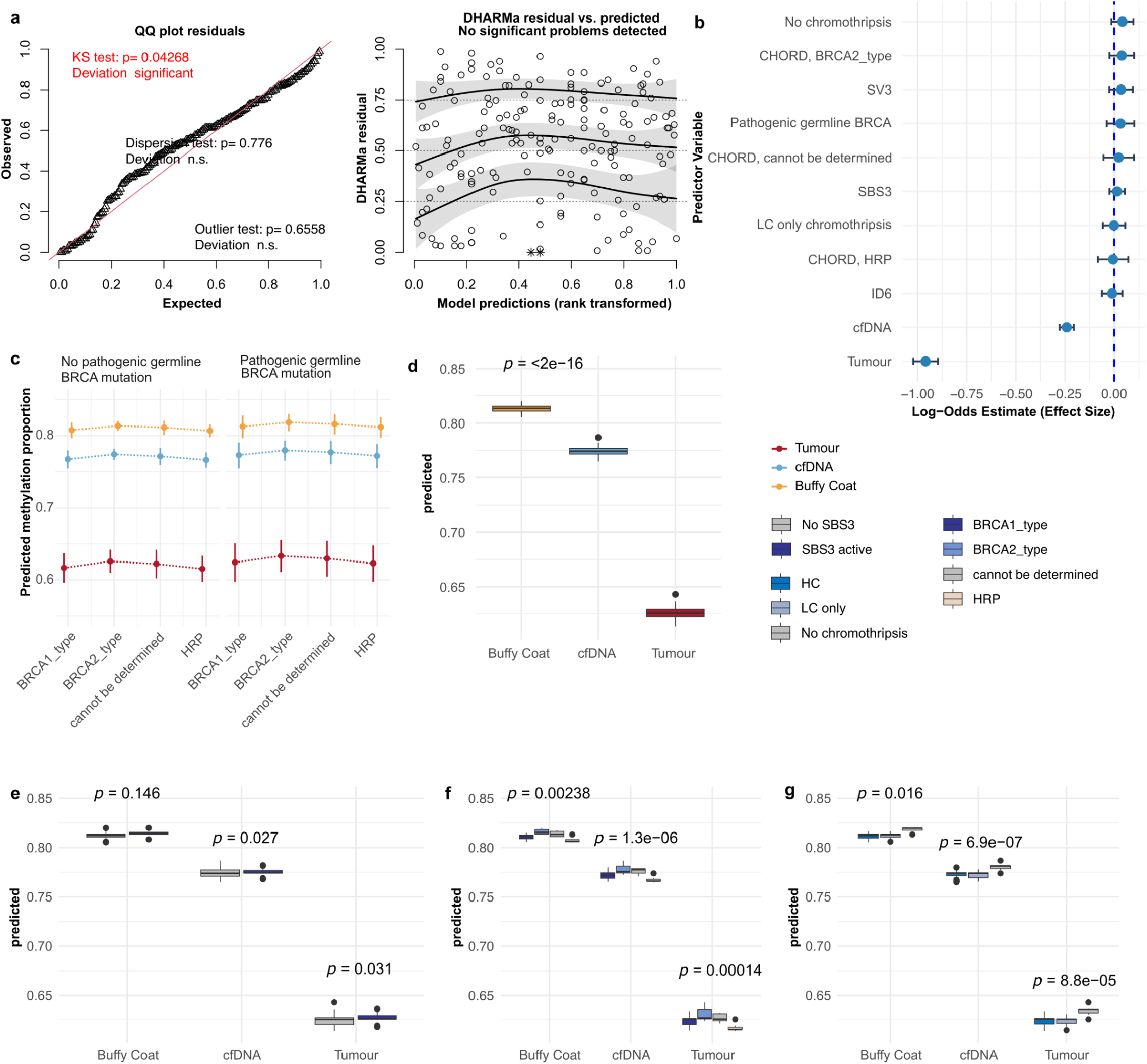
Effects of genomic tumour characteristics on global 5mC rates across sample types. (a) Beta-regression model diagnostics using simulated conditional residuals indicated that the fitted mixed-effects beta regression model accurately captures the underlying data structure. (b) Effect size of each genomic predictor variable for the mixed-effects model, showing the conditional point estimates and 95% confidence intervals. (c) Predicted 5mC proportions within each sample type, faceted by CHORD classification and presence of a pathogenic germline BRCA mutation. (d) Model-predicted 5mC proportions among buffy coat, cfDNA and tumour samples. Within-sample-type comparisons of predicted 5mC proportions by (e) the presence of SBS3 mutational signature, (f) CHORD classification, and (g) chromothripsis grouping. Statistical significance across groups was evaluated using the Kruskal-Wallis test.

**Extended Data Fig. 6.**
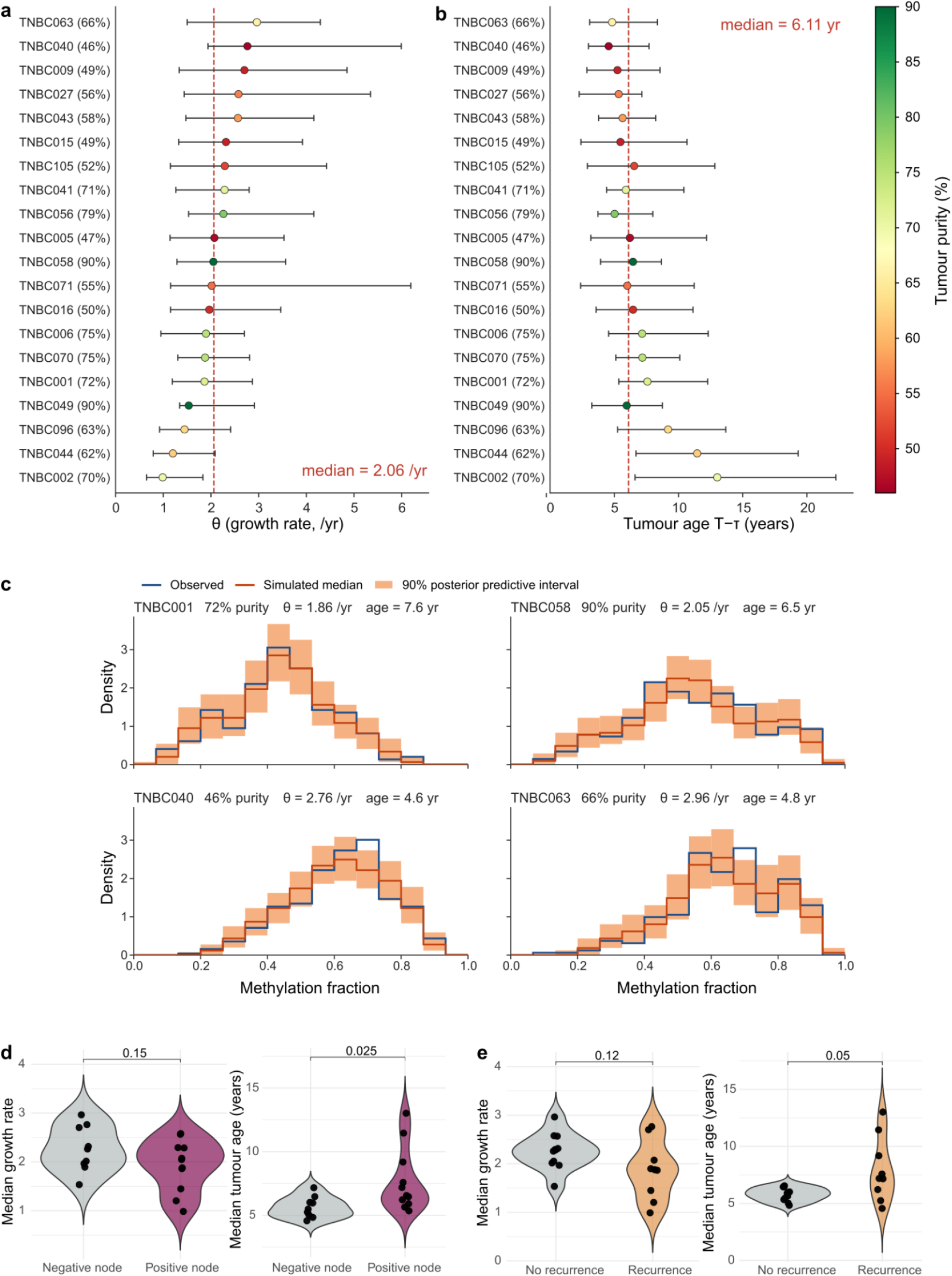
EVOFLUx inference of tumour growth rate and age in MODTNBC. (a) Estimated growth rates (θ) and (b) tumour ages (T−τ) for 20 FFPE tumours retaining ≥100 fluctuating CpGs (fCpGs) after filtering for balanced-diploid genomic segments. Points show posterior medians, whiskers indicate 90% credible intervals, and colours represent tumour purity. Tumours are ordered by decreasing growth rate; dashed lines indicate cohort medians (θ = 2.06 *yr*^−1^ ; age = 6.11 years). (c) Observed methylation distributions (blue) and posterior predictive simulations for four representative tumours (orange lines, simulated medians; shading, 90% predictive intervals from 1,000 simulations per tumour). Associations of growth rate and tumour age estimates by (d) lymph node and (e) recurrence status. Violin plots show distributions of tumour-level posterior medians, with black points representing individual tumours. Statistical significance between groups was evaluated using two-tailed t-tests.

**Extended Data Fig. 7.**
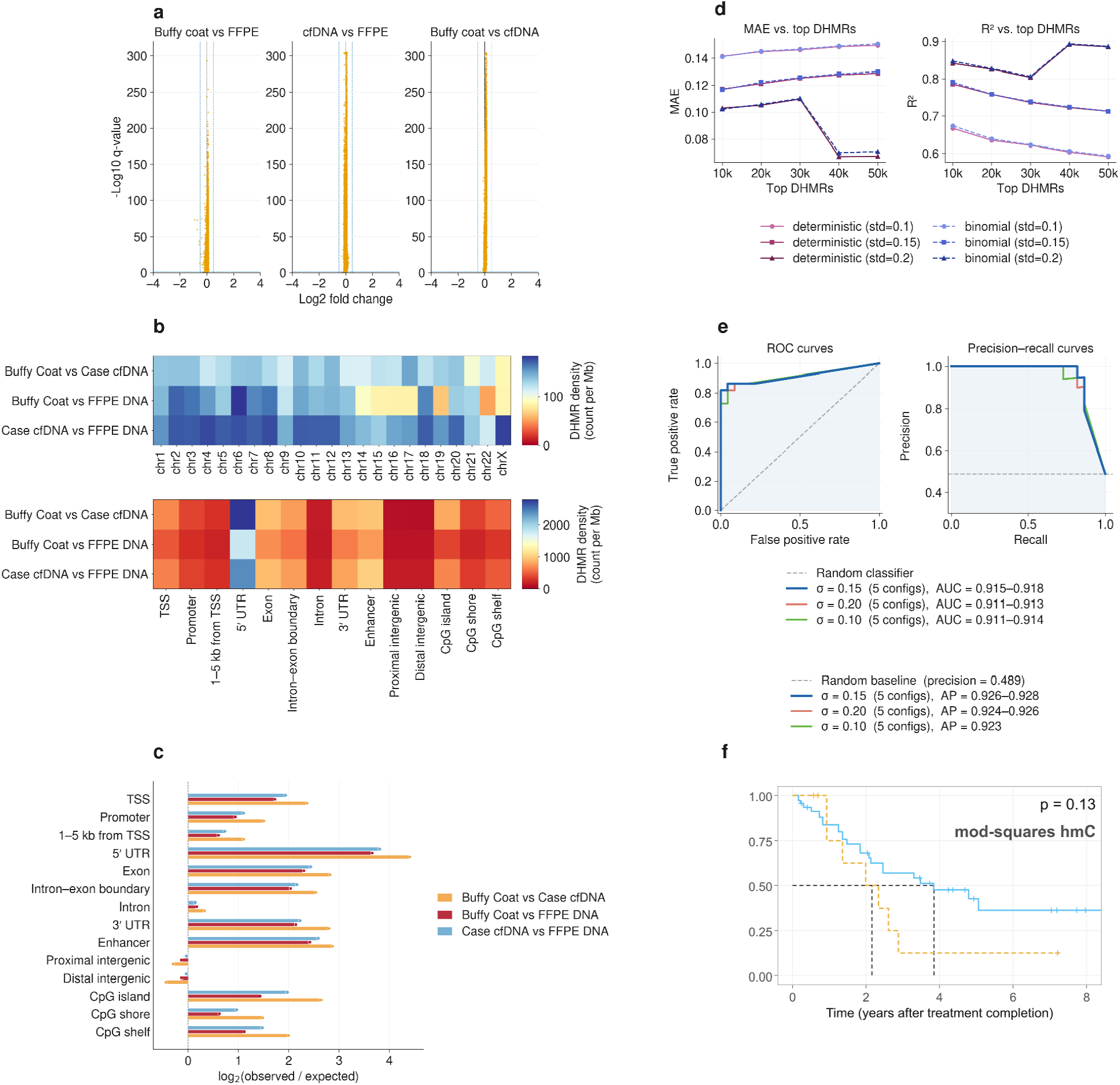
Genome-wide 5hmC landscapes and MOD-SQUARES performance. (a) Differential hydroxymethylation between buffy coat, FFPE tumour and cfDNA samples. (b) Density of significant DHMRs (q < 0.05) across chromosomes (top) and genomic annotations (bottom), expressed as count per Mb. (c) Genomic annotation enrichment of DHMRs, expressed as log₂(observed/expected). (d) Tumour-fraction estimation accuracy (MAE and R²) across DHMR counts, SD thresholds and in silico mixture methods. (e) ROC and precision–recall curves distinguishing healthy controls (n = 23) from recurrent/metastatic cases (n = 22). (f) Recurrence-free survival probability, faceted by ctDNA positive detection using MOD-SQUARES hmC (log-rank *p* = 0.13).

**Extended Data Fig. 8.**
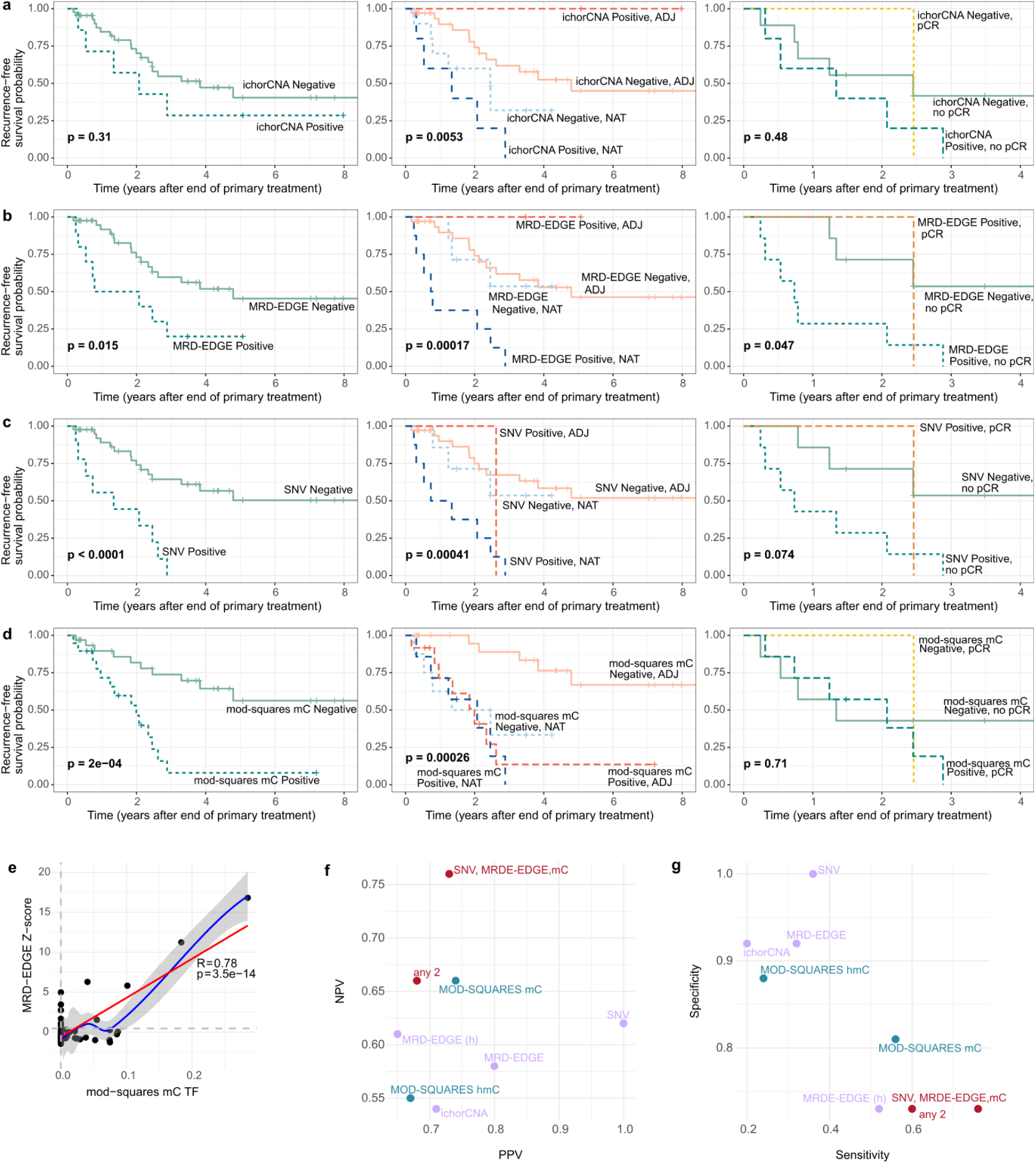
Comparison of ctDNA detection methods in matched ctDNA timepoints. Comparisons are based on ctDNA detection in plasma samples sequenced with both WGS and modC-WGS. Recurrence-free survival stratified by ctDNA detection using (a) ichorCNA, (b) MRD-EDGE^CNV^, (c) SNV-concordance and (d) MOD-SQUARES 5mC. For each method, survival is compared across the overall cohort (left), ADJ and NAT treatment groups (middle), and NAT participants stratified by pCR status (right). (e) Correlation between MRD-EDGE^CNV^ BAF Z-scores and MOD-SQUARES mC TF in plasma samples with matched WGS and modC-WGS. (f) Scatterplot of the negative predictive value and the positive predictive value of the different detection methods tested. (g) Residual disease detection sensitivity and specificity between ctDNA detection methods evaluated.

## Notes

### Author Declarations

The University of British Columbia / BC Cancer Research Ethics Board gave ethical approval for this work (approvals H15-01764 and H22-02061). All participants provided written informed consent, and all participant data and related clinical information were de-identified.

## References

1. Boyle, P. Triple-negative breast cancer: epidemiological considerations and recommendations. Ann. Oncol. 23 Suppl 6, vi7–12 (2012).

2. Zagami, P. & Carey, L. A. Triple negative breast cancer: Pitfalls and progress. NPJ Breast Cancer 8, 95 (2022).

3. Zviran, A. et al. Genome-wide cell-free DNA mutational integration enables ultra-sensitive cancer monitoring. Nat. Med. 26, 1114–1124 (2020).

4. Cancer Genome Atlas Network. Comprehensive molecular portraits of human breast tumours. Nature 490, 61–70 (2012).

5. Widman, A. J. et al. Ultrasensitive plasma-based monitoring of tumor burden using machine-learning-guided signal enrichment. Nat Med 30, 1655–1666 (2024).

6. Moss, J. et al. Comprehensive human cell-type methylation atlas reveals origins of circulating cell-free DNA in health and disease. Nat. Commun. 9, 5068 (2018).

7. Snyder, M. W., Kircher, M., Hill, A. J., Daza, R. M. & Shendure, J. Cell-free DNA comprises an in vivo nucleosome footprint that informs its tissues-of-origin. Cell 164, 57–68 (2016).

8. Sun, K. et al. Plasma DNA tissue mapping by genome-wide methylation sequencing for noninvasive prenatal, cancer, and transplantation assessments. Proc. Natl. Acad. Sci. U. S. A. 112, E5503–12 (2015).

9. Shen, S. Y. et al. Sensitive tumour detection and classification using plasma cell-free DNA methylomes. Nature 563, 579–583 (2018).

10. Song, D., Zhang, Z., Zheng, J., Zhang, W. & Cai, J. 5-Hydroxymethylcytosine modifications in circulating cell-free DNA: frontiers of cancer detection, monitoring, and prognostic evaluation. Biomark. Res. 13, 39 (2025).

11. Zeng, C., Stroup, E. K., Zhang, Z., Chiu, B. C.-H. & Zhang, W. Towards precision medicine: advances in 5-hydroxymethylcytosine cancer biomarker discovery in liquid biopsy. Cancer Commun. (Lond.) 39, 12 (2019).

12. Elliott, M. J. et al. Comprehensive tumor-agnostic evaluation of genomic and epigenomic-based approaches for the identification of circulating tumor DNA in early-stage breast cancer. ESMO Open 10, 105286 (2025).

13. Booth, M. J. et al. Oxidative bisulfite sequencing of 5-methylcytosine and 5-hydroxymethylcytosine. Nat. Protoc. 8, 1841–1851 (2013).

14. Olova, N. et al. Correction to: Comparison of whole-genome bisulfite sequencing library preparation strategies identifies sources of biases affecting DNA methylation data. Genome Biol. 20, 43 (2019).

15. Füllgrabe, J. et al. Simultaneous sequencing of genetic and epigenetic bases in DNA. Nat. Biotechnol. 41, 1457–1464 (2023).

16. Loyfer, N. et al. A DNA methylation atlas of normal human cell types. Nature 613, 355–364 (2023).

17. Qi, T. et al. Read-level DNA methylation deconvolution enhances circulating tumor DNA detection. Brief. Bioinform. 26, bbaf551 (2025).

18. Terry Fox Research Institute Marathon of Hope Cancer Centers Network. Electronic address: & Terry Fox Research Institute Marathon of Hope Cancer Centers Network. The Terry Fox Research Institute Marathon of Hope Cancer Centres Network: A pan-Canadian precision oncology initiative. Cancer Cell 43, 587–592 (2025).

19. Curtis, C. et al. The genomic and transcriptomic architecture of 2,000 breast tumours reveals novel subgroups. Nature 486, 346–352 (2012).

20. Shah, S. P. et al. The clonal and mutational evolution spectrum of primary triple-negative breast cancers. Nature 486, 395–399 (2012).

21. ICGC/TCGA Pan-Cancer Analysis of Whole Genomes, Consortium. Pan-cancer analysis of whole genomes. Nature 578, 82–93 (2020).

22. Pereira, B. et al. The somatic mutation profiles of 2,433 breast cancers refine their genomic and transcriptomic landscapes. Nat. Commun. 7, 1–16 (2016).

23. Staaf, J. et al. Whole-genome sequencing of triple-negative breast cancers in a population-based clinical study. Nat. Med. 25, 1526–1533 (2019).

24. Funnell, T. et al. Single-cell genomic variation induced by mutational processes in cancer. Nature 612, 106–115 (2022).

25. Ter Brugge, P., et al. Homologous recombination deficiency derived from whole-genome sequencing predicts platinum response in triple-negative breast cancers. Nat. Commun. 14, 1958 (2023).

26. Nguyen, L., W M Martens, J., Van Hoeck, A. & Cuppen, E. Pan-cancer landscape of homologous recombination deficiency. Nat. Commun. 11, 5584 (2020).

27. Adalsteinsson, V. A. et al. Scalable whole-exome sequencing of cell-free DNA reveals high concordance with metastatic tumors. Nat. Commun. 8, 1324 (2017).

28. He, B. et al. Tissue-specific 5-hydroxymethylcytosine landscape of the human genome. Nat. Commun. 12, 4249 (2021).

29. Nestor, C. E. et al. Tissue type is a major modifier of the 5-hydroxymethylcytosine content of human genes. Genome Res. 22, 467–477 (2012).

30. Branco, M. R., Ficz, G. & Reik, W. Uncovering the role of 5-hydroxymethylcytosine in the epigenome. Nat. Rev. Genet. 13, 7–13 (2011).

31. Batra, R. N. et al. DNA methylation landscapes of 1538 breast cancers reveal a replication-linked clock, epigenomic instability and cis-regulation. Nat. Commun. 12, 5406 (2021).

32. Gabbutt, C. et al. Fluctuating DNA methylation tracks cancer evolution at clinical scale. Nature 645, 764–773 (2025).

33. Schmid, P. et al. Overall Survival with Pembrolizumab in Early-Stage Triple-Negative Breast Cancer. N Engl J Med 391, 1981–1991 (2024).

34. Schmid, P. et al. Event-free Survival with Pembrolizumab in Early Triple-Negative Breast Cancer. N Engl J Med 386, 556–567 (2022).

35. Schmid, P. et al. Pembrolizumab for Early Triple-Negative Breast Cancer. N Engl J Med 382, 810–821 (2020).

36. Masuda, N. et al. Adjuvant capecitabine for breast cancer after preoperative chemotherapy. N. Engl. J. Med. 376, 2147–2159 (2017).

37. Turner, N. C. et al. Results of the c-TRAK TN trial: a clinical trial utilising ctDNA mutation tracking to detect molecular residual disease and trigger intervention in patients with moderate- and high-risk early-stage triple-negative breast cancer. Ann. Oncol. 34, 200–211 (2023).

38. Magbanua, M. J. M. et al. Circulating tumor DNA in neoadjuvant-treated breast cancer reflects response and survival. Ann. Oncol. 32, 229–239 (2021).

39. Magbanua, M. J. M. et al. Circulating tumor DNA refines risk stratification of neoadjuvant therapy-resistant breast tumors. Nat. Commun. 16, 9945 (2025).

40. Stutheit-Zhao, E. Y. et al. Early changes in tumor-naive cell-free methylomes and fragmentomes predict outcomes in pembrolizumab-treated solid tumors. Cancer Discov. 14, 1048–1063 (2024).

41. Eriksson, L. & Lakatos, E. Sensitive detection of copy number alterations in low-pass liquid biopsy sequencing data. Brief. Bioinform. 27, (2026).

42. Furth, N. et al. Epigenetic heterogeneity in breast tumours informs diagnosis and prognosis. Nature 10.1038/s41586-026-11230-y(2026) doi:10.1038/s41586-026-11230-y.

43. Main, S. C. et al. Circulating Cell-Free DNA Methylation Profiling Enables Detection, Distinction, and Estrogen Receptor Status Classification of Advanced Breast Cancer. Cancer Res 10.1158/0008-5472.CAN-26-0076(2026) doi:10.1158/0008-5472.CAN-26-0076.

44. Parikh, A. R. et al. Minimal residual disease detection using a plasma-only circulating tumor DNA assay in patients with colorectal cancer. Clin. Cancer Res. 27, 5586–5594 (2021).

45. Cristiano, S. et al. Genome-wide cell-free DNA fragmentation in patients with cancer. Nature 570, 385–389 (2019).

46. Mouliere, F. et al. Enhanced detection of circulating tumor DNA by fragment size analysis. Sci. Transl. Med. 10, (2018).

47. Noë, M. et al. DNA methylation and gene expression as determinants of genome-wide cell-free DNA fragmentation. Nat. Commun. 15, 6690 (2024).

48. Xu, L., et al. High-level tumour methylation of BRCA1 and RAD51C is required for homologous recombination deficiency in solid cancers. NAR Cancer 6, zcae033 (2024).

49. Polak, P. et al. A mutational signature reveals alterations underlying deficient homologous recombination repair in breast cancer. Nat. Genet. 49, 1476–1486 (2017).

50. Aine, M. et al. The DNA methylation landscape of primary triple-negative breast cancer. Nat. Commun. 16, 3041 (2025).

51. Loi, S. et al. Tumor-infiltrating lymphocytes and prognosis: A pooled individual patient analysis of early-stage triple-negative breast cancers. J. Clin. Oncol. 37, 559–569 (2019).

52. Dawson, S.-J. et al. Analysis of circulating tumor DNA to monitor metastatic breast cancer. N. Engl. J. Med. 368, 1199–1209 (2013).

53. Murtaza, M. et al. Non-invasive analysis of acquired resistance to cancer therapy by sequencing of plasma DNA. Nature 497, 108–112 (2013).

54. Merker, J. D. et al. Circulating Tumor DNA Analysis in Patients With Cancer: American Society of Clinical Oncology and College of American Pathologists Joint Review. J. Clin. Oncol. 36, 1631–1641 (2018).

55. Pascual, J. et al. ESMO recommendations on the use of circulating tumour DNA assays for patients with cancer: a report from the ESMO Precision Medicine Working Group. Ann. Oncol. 33, 750–768 (2022).

56. Zaikova, E. et al. Circulating tumour mutation detection in triple-negative breast cancer as an adjunct to tissue response assessment. NPJ Breast Cancer 10, 3 (2024).

57. Norton, S. E., Lechner, J. M., Williams, T. & Fernando, M. R. A stabilizing reagent prevents cell-free DNA contamination by cellular DNA in plasma during blood sample storage and shipping as determined by digital PCR. Clin. Biochem. 46, 1561–1565 (2013).

58. Giesen, C. et al. Highly multiplexed imaging of tumor tissues with subcellular resolution by mass cytometry. Nat Methods 11, 417–422 (2014).

59. Gupta, P. et al. Single-cell spatial atlas of the aging human breast. Nat Aging 6, 916–931 (2026).

60. Wu, S. et al. Single-cell spatial multi-omic characterization of the tumour microenvironment in transformed follicular lymphoma. bioRxiv 2026.08.11.743383 (2026) doi:10.64898/2026.08.11.743383.

61. Hsu, Y.-T. Spatially resolved proteomic profiling of recurrent triple-negative breast cancer. University of British Columbia 10.14288/1.0452540 (2026) doi:10.14288/1.0452540.

62. Li, H. Aligning sequence reads, clone sequences and assembly contigs with BWA-MEM. arXiv [q-bio.GN] (2013).

63. O’Connor, B. D. & van der Auwera, G. Genomics Analysis with Spark, Docker and Clouds. (O’Reilly Media, 2020).

64. DePristo, M. A. et al. A framework for variation discovery and genotyping using next-generation DNA sequencing data. Nat. Genet. 43, 491–498 (2011).

65. Benjamin, D. et al. Calling Somatic SNVs and Indels with Mutect2. bioRxiv (2019) doi:10.1101/861054.

66. Morales, J. et al. A joint NCBI and EMBL-EBI transcript set for clinical genomics and research. Nature 604, 310–315 (2022).

67. Favero, F. et al. Sequenza: allele-specific copy number and mutation profiles from tumor sequencing data. Ann Oncol 26, 64–70 (2015).

68. Van Loo, P. et al. Allele-specific copy number analysis of tumors. Proc Natl Acad Sci U S A 107, 16910–16915 (2010).

69. Amemiya, H. M., Kundaje, A. & Boyle, A. P. The ENCODE Blacklist: Identification of Problematic Regions of the Genome. Scientific Reports 9, 9354 (2019).

70. Layer, R. M., Chiang, C., Quinlan, A. R. & Hall, I. M. LUMPY: a probabilistic framework for structural variant discovery. Genome Biol 15, R84 (2014).

71. Chen, X. et al. Manta: rapid detection of structural variants and indels for germline and cancer sequencing applications. Bioinformatics 32, 1220–1222 (2016).

72. Cameron, D. L. et al. GRIDSS: sensitive and specific genomic rearrangement detection using positional de Bruijn graph assembly. Genome Res 27, 2050–2060 (2017).

73. Cameron, D. L. et al. GRIDSS2: comprehensive characterisation of somatic structural variation using single breakend variants and structural variant phasing. Genome Biol 22, 202 (2021).

74. Sugita, I., Matsuyama, S., Dobashi, H., Komura, D. & Ishikawa, S. Viola: a structural variant signature extractor with user-defined classifications. Bioinformatics 38, 540–542 (2022).

75. Jeffares, D. C. et al. Transient structural variations have strong effects on quantitative traits and reproductive isolation in fission yeast. Nature Communications vol. 8 Preprint at 10.1038/ncomms14061 (2017).

76. Ali, H. R. et al. Genome-driven integrated classification of breast cancer validated in over 7,500 samples. Genome Biol 15, 431 (2014).

77. Young, C. C. et al. Development and validation of a reliable DNA copy-number-based machine learning algorithm (CopyClust) for breast cancer integrative cluster classification. Sci Rep 14, 11861 (2024).

78. Islam, S. M. A. et al. Uncovering novel mutational signatures by de novo extraction with SigProfilerExtractor. Cell Genom. 2, None (2022).

79. Cortés-Ciriano, I. et al. Comprehensive analysis of chromothripsis in 2,658 human cancers using whole-genome sequencing. Nat Genet 52, 331–341 (2020).

80. Akalin, A., et al. methylKit: a comprehensive R package for the analysis of genome-wide DNA methylation profiles. Genome Biol. 13, R87 (2012).

