## Supplemental Figures and Notes for "Multimodal modC enabled plasma ctDNA detection of residual disease in early stage triple negative breast cancer"

### Supplementary Note 1: Clinical characteristics and tumour immune phenotypes

Clinical variables and tumour characteristics are important for both cancer progression and ctDNA shedding into the bloodstream. To account for these factors alongside sequencing, we first evaluated standard clinicopathological features across the cohort. Most (78%) of the MODTNBC participants were diagnosed with grade 3 cancer, and, while grade was not a significant predictor of recurrence-free survival in this small cohort, grade 3 trended toward a higher risk of recurrence than grade 2 (Figure 1d). Because guidelines at enrolment recommended ADJ in lower stage tumours, disease stages differed significantly between the two treatment contexts, with a higher proportion of ADJ tumours being diagnosed at Stage I than NAT and over a third of NAT cases diagnosed at Stage III. Stage I and III were associated with worse recurrence-free survival outcomes than Stage II (Figure 1d, Supplementary Figure 2b). Over a third of ADJ participants had observed or suspected lymphatic vascular invasion (LVI), contrasted with ~13% of NAT participants, and this difference was statistically significant ($p = 0.0025$, Supplementary Table 1). LVI positivity was associated with lower recurrence-free survival in the cohort (Figure 1d, Supplementary Figure 2d).

These baseline stage differences were reflected in systemic treatment regimens and subsequent pathologic responses. In alignment with standard of care, just one ADJ participant was treated with platinum-based therapy; in contrast, a quarter of NAT-treated individuals received platinum therapies (Figure 1c, Supplementary Table 1). Pathologic complete response (pCR) was assessed for NAT participants following the completion of primary treatments, and was strongly associated with improved recurrence-free survival (Supplementary Figure 2f). Treatment with adjuvant capecitabine of NAT participants without pCR was not associated with improved outcomes over participants not achieving a pCR who did not receive adjuvant capecitabine (Supplementary Table 1). Among the subset of participants receiving adjuvant capecitabine who underwent IHC subtyping, all 11 individuals exhibited a non-pCR, and comprised 7 basal and 4 non-basal tumour subtypes. Recurrence rates demonstrated variation between these groups, with disease recurrence observed in 5 of 7 basal tumours compared to 2 of 4 non-basal tumours. However, the small sample size precludes definitive conclusions regarding whether this variation reflects treatment efficacy or intrinsic tumour biology.

In addition to sequencing and collecting clinical covariate information, we used immunohistochemistry (IHC) to identify tumour subtypes and imaging mass cytometry (IMC) to characterize the tumour microenvironment cell composition phenotypes, where sufficient material from chemotherapy-naive tissue blocks was available (Figure 1b). Sixty tumours were classified as basal or likely-basal (Extended Figure 1), representing 74% of the tumours that could be classified and 57% of the total cohort, and is in line with reported rates for TNBC. Tumour classification as a basal subtype was not associated with recurrence-free outcomes, although individuals with non-basal tumours had overall better RFS rates (Supplementary Figure 2e). Further classification of tumours into IntClust subtypes revealed that most of the MODTNBC tumours grouped with the TNBC-enriched subtypes IntClust10 and IntClust4

(Extended Figure 1). No co-grouping of basal and IntClust10 subtypes was observed, as 30% of the basal tumours were classified as belonging to IntClust10.

Finally, to resolve the spatial organization of the tumour microenvironment, pre-treatment biopsies from 43 participants—16 with recurrence and 27 without—were analyzed using IMC to map the immune landscape and tumour proliferation markers, revealing a high degree of heterogeneity in immuno-epithelial engagement (Extended Figure 1, Supplementary Figure 3). Consequently, we classified tumours into “immune-hot” and “immune-cold phenotypes” based on a median split of the cohort-wide immune impact score. When stratified by molecular recurrence status, we found that 13 of 16 tumours with eventual recurrence examined were classified as immune-cold (Supplementary Figure 3). Indeed, classification into immune-hot and immune-cold status was strongly associated with recurrence-free survival (Figure 1e).

#### Supplementary Note 2: Mutational signatures in MODTNBC tumours

Tumour samples had a median of 5,767 short variants (range: 38-38,451, mean: 7,499) passing filters, with an average allele frequency of 25% (interquartile range [IQR]: 13-34%). Overall, tumour mutational burden (TMB) was low (mean 1.75), with only three participants having a TMB > 5, and 1 participant close to the typically employed TMB-high threshold of 10 (9.91; Extended Figure 2a). The most commonly observed SBS signature was SBS5 (clock-like), detected in 101/105 tumour samples (median non-zero exposure of 19%), followed by APOBEC signature SBS13 (55/105, median non-zero exposure of 8%), HRD SBS3 (52/105, 56% median non-zero exposure), and APOBEC signature SBS2 (49/105, 5% median non-zero exposure; Extended Figure 2c). The HRD signature SBS3 exhibited the highest non-zero median exposure across the cohort (55%, followed by SBS40a of unknown aetiology), displaying a clear bimodal distribution in which participants had either 0% exposure (53/105) or exposures ranging from 20% to 97% (52/105). For indel signatures, ID8, with an aetiology of double strand break repair by NHEJ (or TOP2 mutations), was the most commonly observed and had the highest non-zero median exposure across participants (present in 95/105 samples, median exposure of 52%), followed by unknown signature ID83E (57/105, 20%), and HRD signature ID6 (54/105, 38%; Extended Figure 2d).

In the non-recurrence cohort, HRD signature SBS3 had higher mean exposure (38% non-recurrence, 17% recurrence; Mann-Whitney U test, $p < 0.013$; Extended Figure 2e) and was detected more frequently in the participants (57% non-recurrence, 32% recurrence; proportion test $p < 0.04$; Extended Figure 2f). ID6, the indel HRD signature, showed a similar but less pronounced pattern to SBS3, with higher mean exposure in the non-recurrence cohort (22% non-recurrence, 15% recurrence) and detection in a slightly higher proportion of non-recurrence participants (54% non-recurrence, 45% recurrence). These two HRD signatures only showed a general agreement between the participants, with 39 having both, 15 with ID6 only, and 13 with SBS3 only, out of a total of 54 participants having detectable ID6, and 52 having detectable

SBS3. Disagreements were largely limited to participants with fewer variants assigned to either signature (mean number of variants when both present: 5,245 SBS3, 478 ID6; just SBS3 detected: mean 1,326 variants; just ID6 detected: mean 354 variants; Supplementary Figure 4a).

To resolve these single-signature discrepancies and obtain an integrated measure of HRD, we processed filtered SNVs, indels, and SVs using the CHORD algorithm. For the 105 samples with tumour tissue available, CHORD identified 87 samples as HRD (83%), with 46 being identified as BRCA1-type, 40 BRCA2-type, and 1 uncertain (< 30 SVs present; Supplementary Figure 4b). There were 13 samples labelled as HR-proficient, and five samples where HR status could not be determined (one sample predicted to have microsatellite instability with >14,000 indels in repeat regions and HRD probability < 0.5, and four with < 100 indels with HRD probability > 0.5). In contrast to the HRD SBS signature (SBS3), a difference was not observed in the proportion of HRD between recurrence and non-recurrence samples (recurrence group: 24 HRD, 3 HR-proficient; non-recurrence group: 63 HRD, 10 HR-proficient; Fisher's exact test, $p > 0.05$). Generally, samples confidently called HRD by CHORD (i.e., 95% CIs did not cross the threshold of 0.5 CHORD probability) had detectable levels of SBS3, and/or ID6 (62/85 tumours with confidently called HRD), though that was not always the case (Supplementary Figure 4c).

Beyond point mutations and small indels, we next evaluated large-scale chromosomal instability, beginning with copy number alterations (CNAs). Tumours that later recurred showed a moderate but significant increase in total CNAs at diagnosis compared to non-recurring tumours ($p = 0.043$; Supplementary Figure 5a). The mean cosine similarity between CN mutations in the cohort and reconstructed profiles using COSMIC signatures alone was 0.68 across the cohort (Supplementary Figure 5). We therefore extracted CN signatures de novo, and an NMF solution with five signatures was selected (Supplementary Figure 5b). One of these signatures, CNV48C could successfully be decomposed into the known chromothripsis signatures CN5 and CN6 (Supplementary Figure 5c). While no de novo extracted signatures were entirely exclusive to either outcome group, copy number signature analysis revealed distinct genomic trends between them (Supplementary Figure 5). The HRD-associated signature CN17 occurred in only one tumour, which belonged to the recurrence group (Extended Figure 1), and recurrence samples appeared enriched for signature CNV48D, characterized by 100 kb–1 Mb heterozygous gains across high copy states without homozygous deletions or large segments. Conversely, non-recurrence tumours tended to feature higher prevalence and activity of CNV48B (stable, low-level copy-neutral or copy-gain heterozygous segments) and CNV48E (100 kb–1 Mb LOH segments at high copy states and short homozygous deletions). Chromothripsis-associated signatures CN5 and CN6 were more broadly distributed, appearing in half of all analyzed tumours (Supplementary Figure 5).

We examined SVs across the cohort and found that total SV burden did not differ significantly between recurrence and non-recurrence cases ($p = 0.64$, Supplementary Figure 6a). Unlike copy number profiles, most mutational profiles aligned closely with known COSMIC SV signatures, with a mean cosine similarity of 0.95 (Supplementary Figure 6c). The most widespread signature was SV2 (characterized by non-clustered simple translocations), which was active in 101 of 105 tumours. The aetiologies of the remaining signatures remain unknown, including SV5 (characterized by very short, <1 kb non-clustered deletions; active in 36 tumours) and the pan-cancer signature SV7 (featuring 10 kb–1 Mb non-clustered deletions; detected in 26 tumours). The HRD-associated signature, SV3, was detected in roughly one-third of the cohort (Supplementary Figure 6b); notably, all but one of these SV3-positive tumours showed independent evidence of HRD via CHORD classification, a pathogenic germline BRCA mutation, or an alternative HRD mutational signature (Extended Figure 1), reinforcing the pervasive role of HRD across multiple variant classes in this cohort

#### Supplementary Note 3: Performance of modC-WGS on MODTNBC samples

Analysis of spike-in controls revealed that all samples had very high lambda DNA genetic accuracy (>99.9%), indicating accurate sequencing and base calling for all samples. Unmodified and methylated spike-in controls were also used to establish the specificity and sensitivity of mC and 5hmC detection. The mean 5mC specificity across all samples was 99.8%, with high specificity across all sample types, and a mean of 99.8% for plasma and tumour and 99.9% for buffy coat samples (Supplementary Table 3). Manufacturer guidelines set high specificity at 99.5%. Modification sensitivity detection was 96.5%, with buffy coat 5mC sensitivity being 96.5%, plasma 96.3% and tumour 96.8%. The modC sensitivity was higher, at 98%, with 98.3% for tumour, 98.1% for buffy coat and 97.8% for plasma samples (Supplementary Table 3).

Having confirmed high sequencing and base-calling accuracy across sample types, we next examined genome-wide 5hmC landscapes across buffy coat, cfDNA, and tumour samples. Significant 5hmC differences (DHMR, $q < 0.05$) were widely distributed across the genome, contrasting with the more chromosome-restricted pattern of DMRs (Extended Figure 7b). While buffy coat versus cfDNA showed relatively even autosomal density (97–148 DHMRs per Mb), tumour comparisons showed higher density particularly on chr2, chr3, chr4, chr6, chr7, chr8 and chr18 (151–182 DHMRs per Mb in buffy coat versus tumour and 170–176 DHMRs per Mb in cfDNA versus tumour). cfDNA versus tumour also showed broadly elevated DHMR density (163 DHMRs per Mb genome-wide). In buffy coat versus tumour, lower DHMR density was most observed on chr19, chr22, chr14–17 and chrX. Across genomic features, DHMR density and enrichment concentrated in gene-associated and regulatory regions (Extended Figure 7c). DHMRs showed positive log2 observed/expected enrichment at TSSs (1.72–2.36), promoters (0.94–1.51), 5′ UTRs (3.66–4.40), exons (2.30–2.82), intron–exon boundaries (2.04–2.54), 3′ UTRs (2.14–2.80) and enhancers (2.42–2.87), with peak enrichment at 5′ UTRs reaching approximately +4.5, while intergenic regions were depleted. Unlike DMRs, which were depleted from CpG islands in buffy coat versus tumour, DHMRs were positively enriched at CpG islands across all three comparisons. Together, these findings indicate that 5mC and 5hmC differences occupy overlapping yet distinct genomic contexts across sample types.

### Supplementary Figures

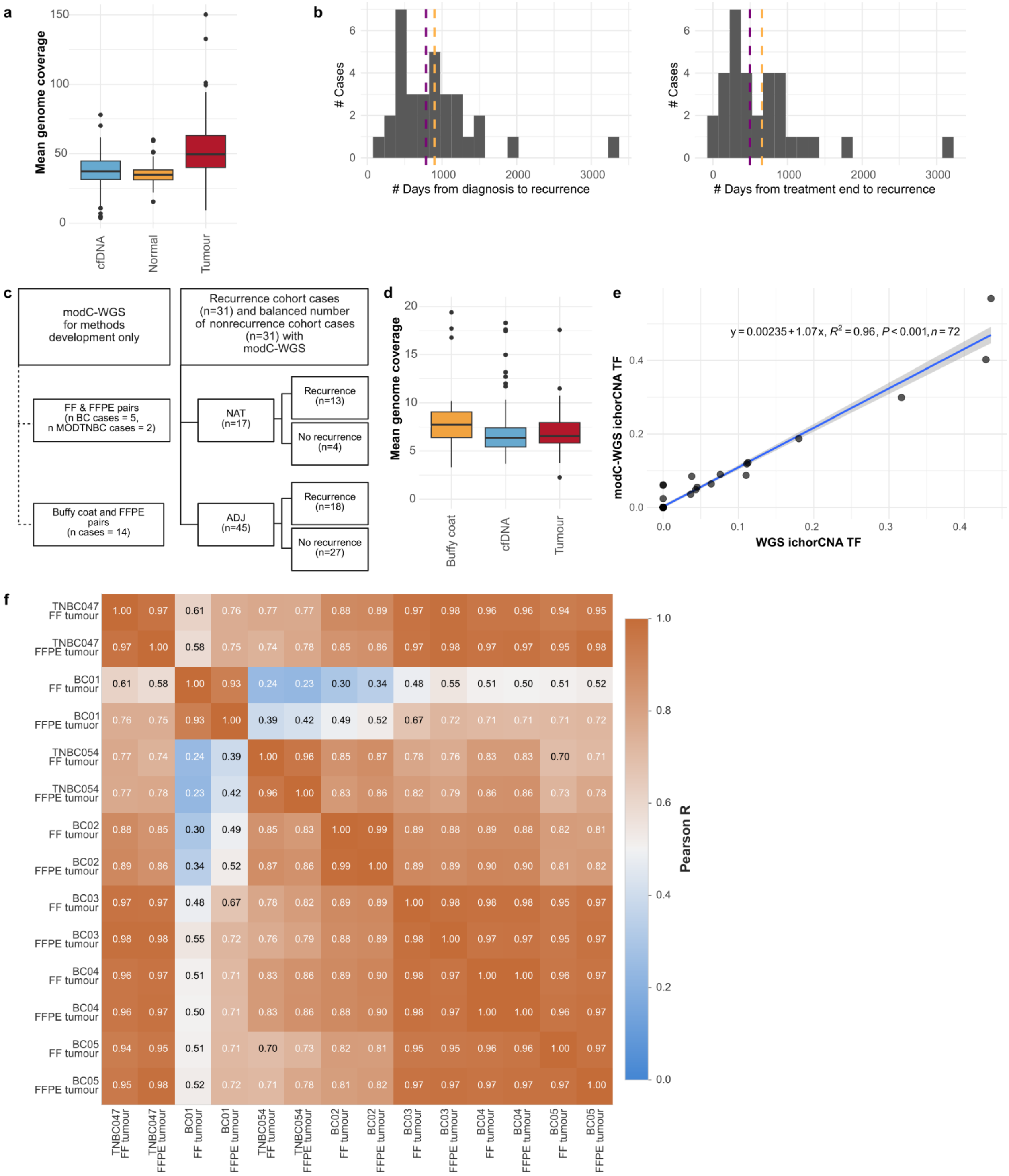



**Supplementary Fig. 1. Sequencing coverage and intervals of clinical events relevant to MRD detection.** (a) Mean genome coverage of whole genome sequencing data by sample type. (b) Interval in days between diagnosis and local or distant recurrence diagnosis and primary treatment completion and local or distant disease recurrence for participants with recurrence (n=32). The purple dashed line indicates the median and the yellow dashed line indicates the mean. (c) modC-WGS sequencing schematic for cohort and reference only samples. (d) Mean genome coverage of modC-WGS data across sample types. (e) Correlation between ichorCNA-estimated tumour fractions from 72 matched plasma samples sequenced with modC-WGS and WGS. (f) Pairwise Pearson correlation matrix of genome-wide 5mC profiles from seven participant-matched fresh-frozen (FF) and formalin-fixed paraffin-embedded (FFPE) tumour samples. Rows and columns represent individual samples, with colours and annotated values indicating Pearson correlation coefficients (r). Matched FF and FFPE samples showed high concordance (median $r = 0.97$, range: 0.93–1.00).

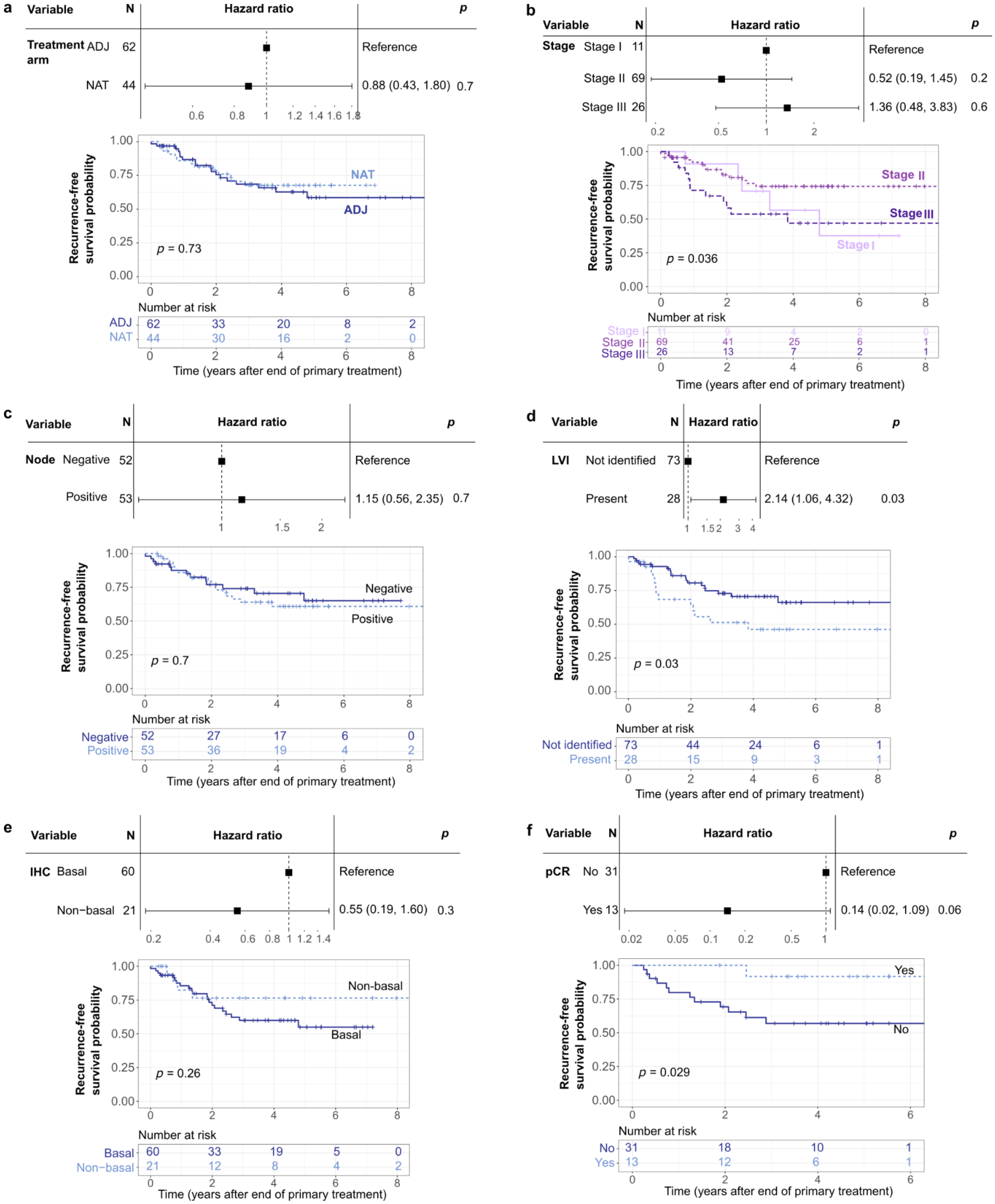



**Supplementary Fig. 2**. Recurrence-free survival and variable effect on recurrence or death risk of participants in the cohort based on clinical and primary tumour characteristics, including (a) ADJ or NAT treatment arm, (b) tumour stage at time of diagnosis, (c) lymph node status, (d) presence of lymphovascular invasion, (e) tumour subtype, as detected by IHC, (f) pathologic complete response for NAT participants.

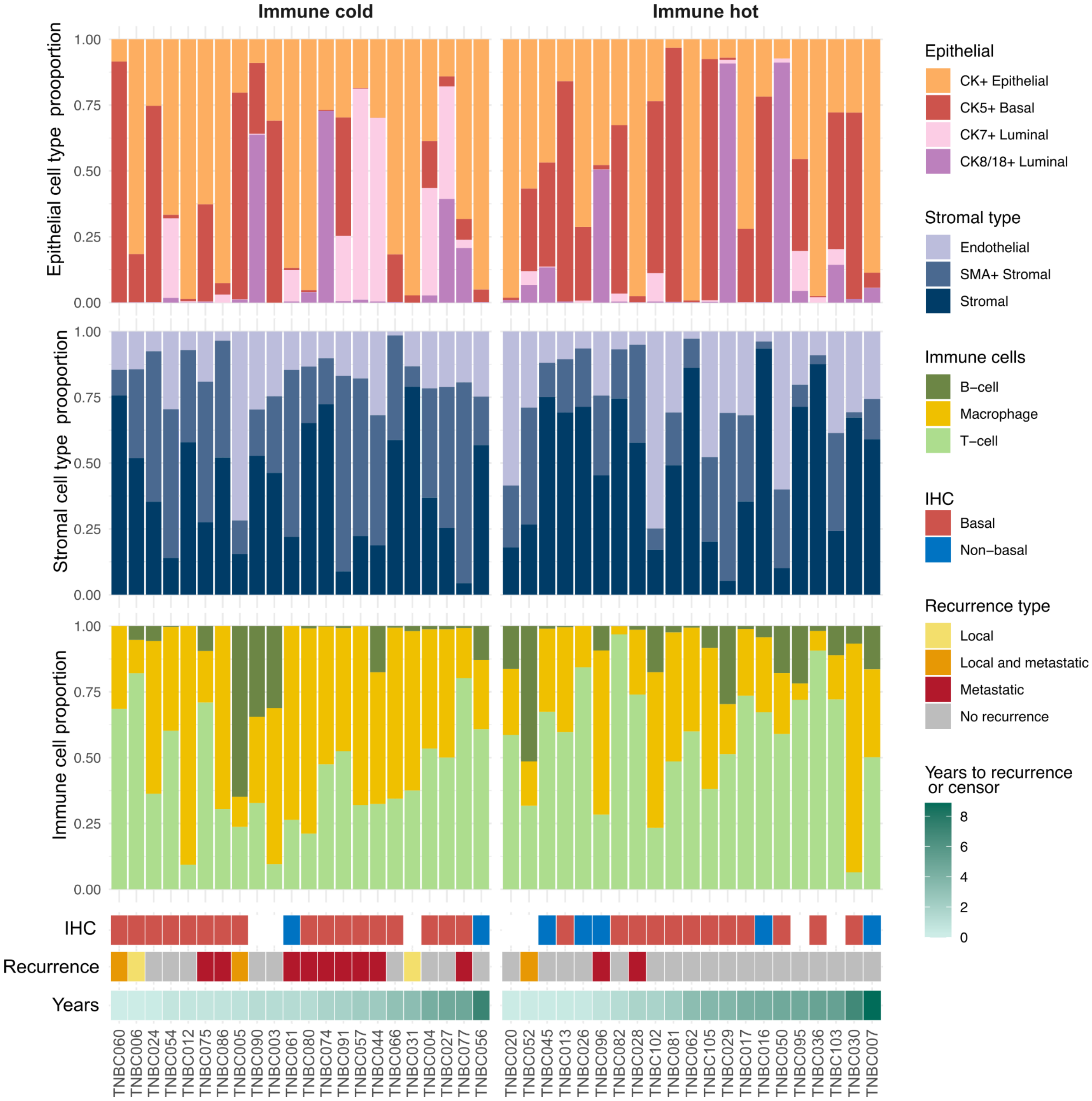


**Supplementary Fig. 3**. Composition of cell types in TME of chemo-naive TNBC tumours. Relative distribution of (a) epithelial cell types, (b) stromal cell types, and (c) immune cell types. (d) Primary tumour IHC subtype, recurrence status and interval in years from diagnosis to recurrence, death or last known clinical oncological visit.

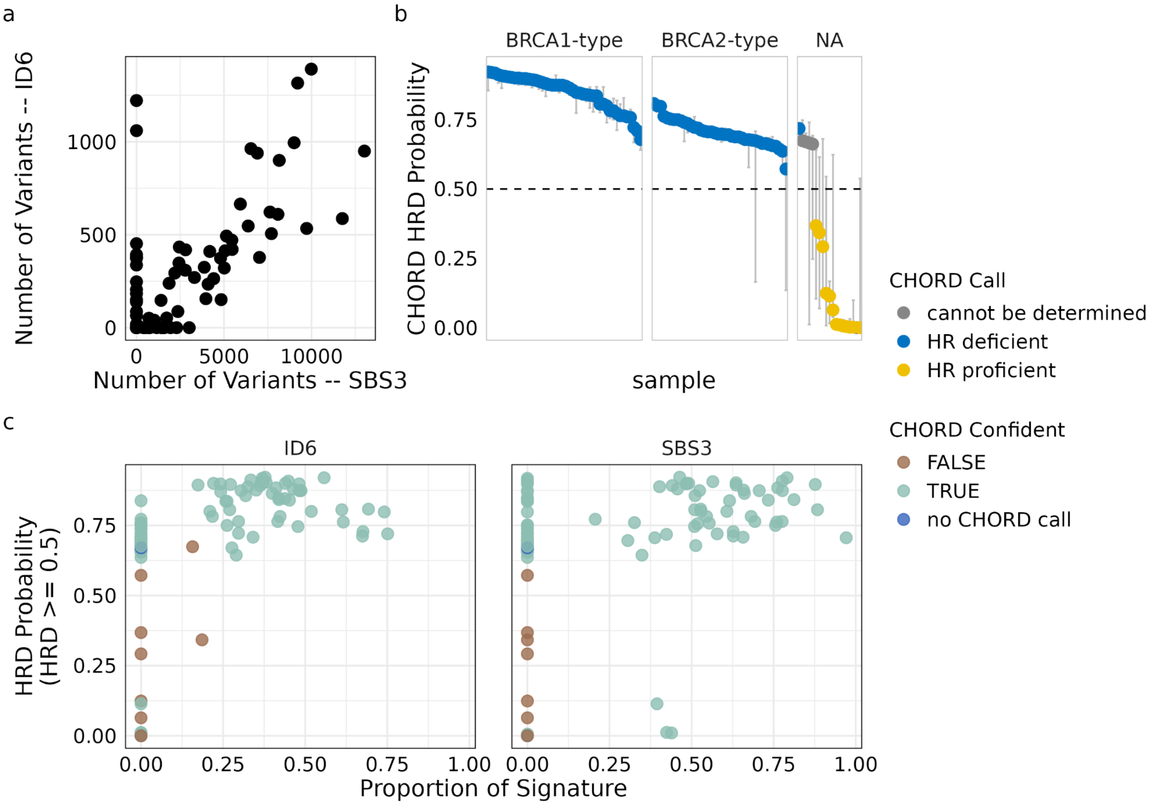



**Supplementary Fig. 4**. **Homologous recombination deficiency status of MODTNBC tumours.** (a) The number of variants assigned to HRD signatures, SBS3 and ID6. (b) Distribution of CHORD probabilities and HRD classification. (c) Comparison of CHORD probabilities with proportional signature exposures of the HRD-associated COSMIC SBS and ID mutational signatures in MODTNBC samples.

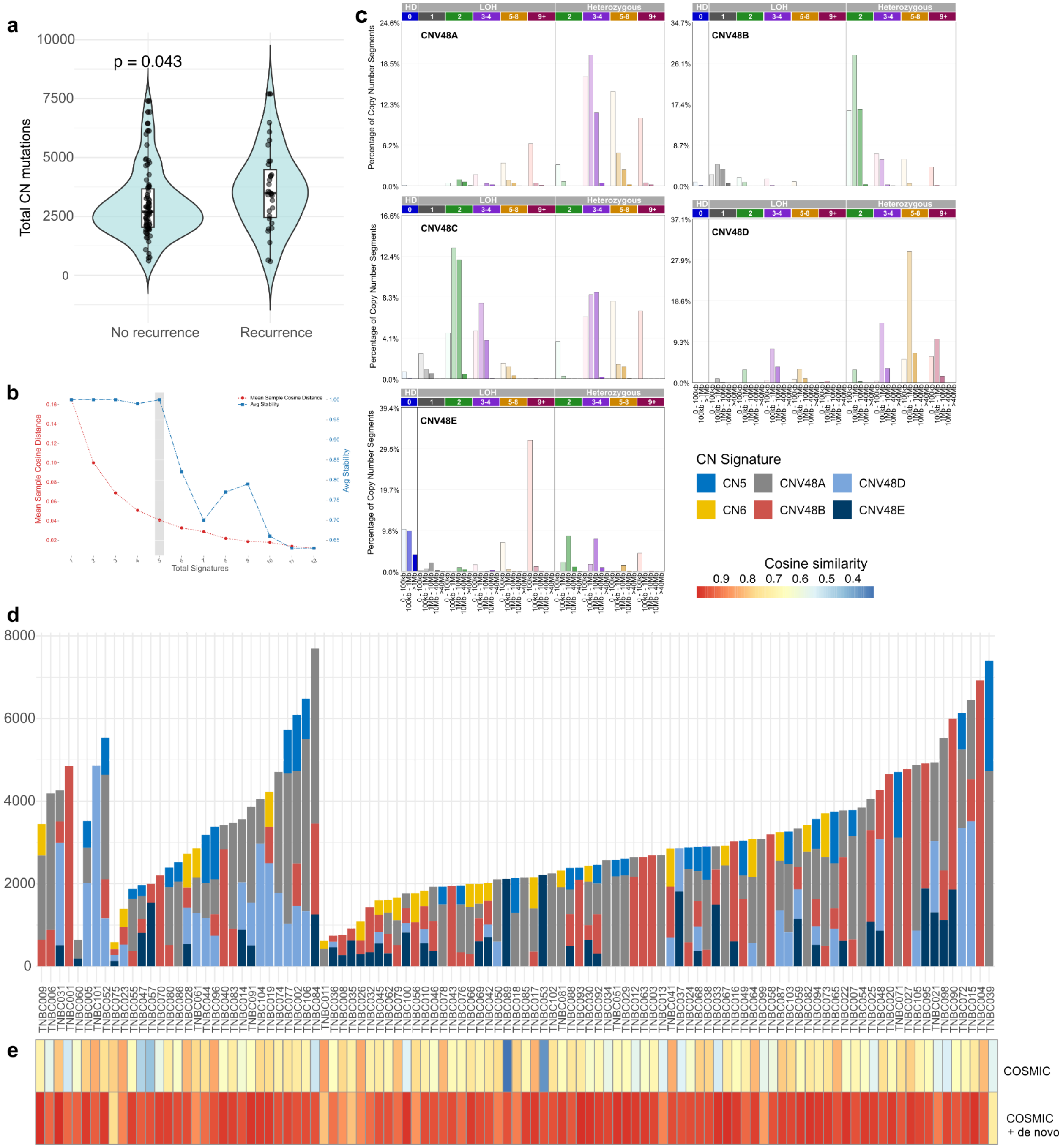


**Supplementary Fig. 5**. **Copy number changes and COSMIC CNA mutational signature distribution in cohort.** (a) Distribution of somatic CN counts in the TNBC cohort, faceted by cancer recurrence. Group CNA burden differences were evaluated for statistical significance using the Wilcoxon rank-sum test ($p = 0.043$). (b) NMF stability plot showing the chosen solution for signature extraction. (c) Composition of de novo-extracted CNA signatures using NMF. (d) Absolute CNA mutation counts in participant tumour and relative contributions of de novo and COSMIC signatures. (e) Heatmap showing how closely the tumour CNA matrix matches the matrix built from COSMIC CN signature (top) and COSMIC + de novo signatures (bottom) using cosine similarity.

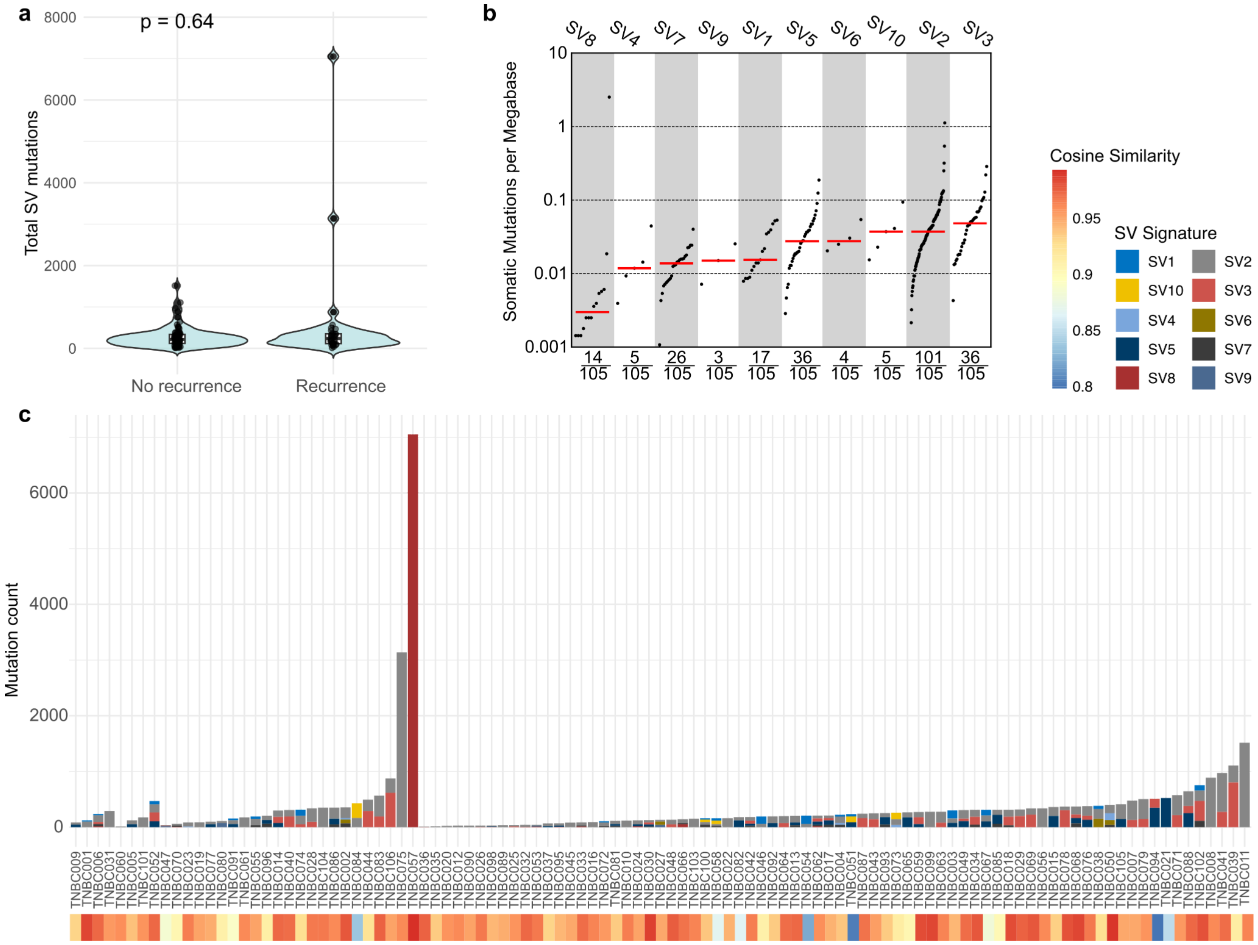



**Supplementary Fig. 6**. Distribution of SV events and signatures in cohort. (a) Distribution of somatic SV counts in the TNBC cohort, faceted by cancer recurrence. (b) Prevalence and SV mutation density of COSMIC SV mutational signatures in the cohort. (c) Absolute SV mutation counts in participant tumour. The heatmap below participant IDs shows how closely the tumour SV matrix matches the matrix built from COSMIC SV signature contributions using cosine similarity.

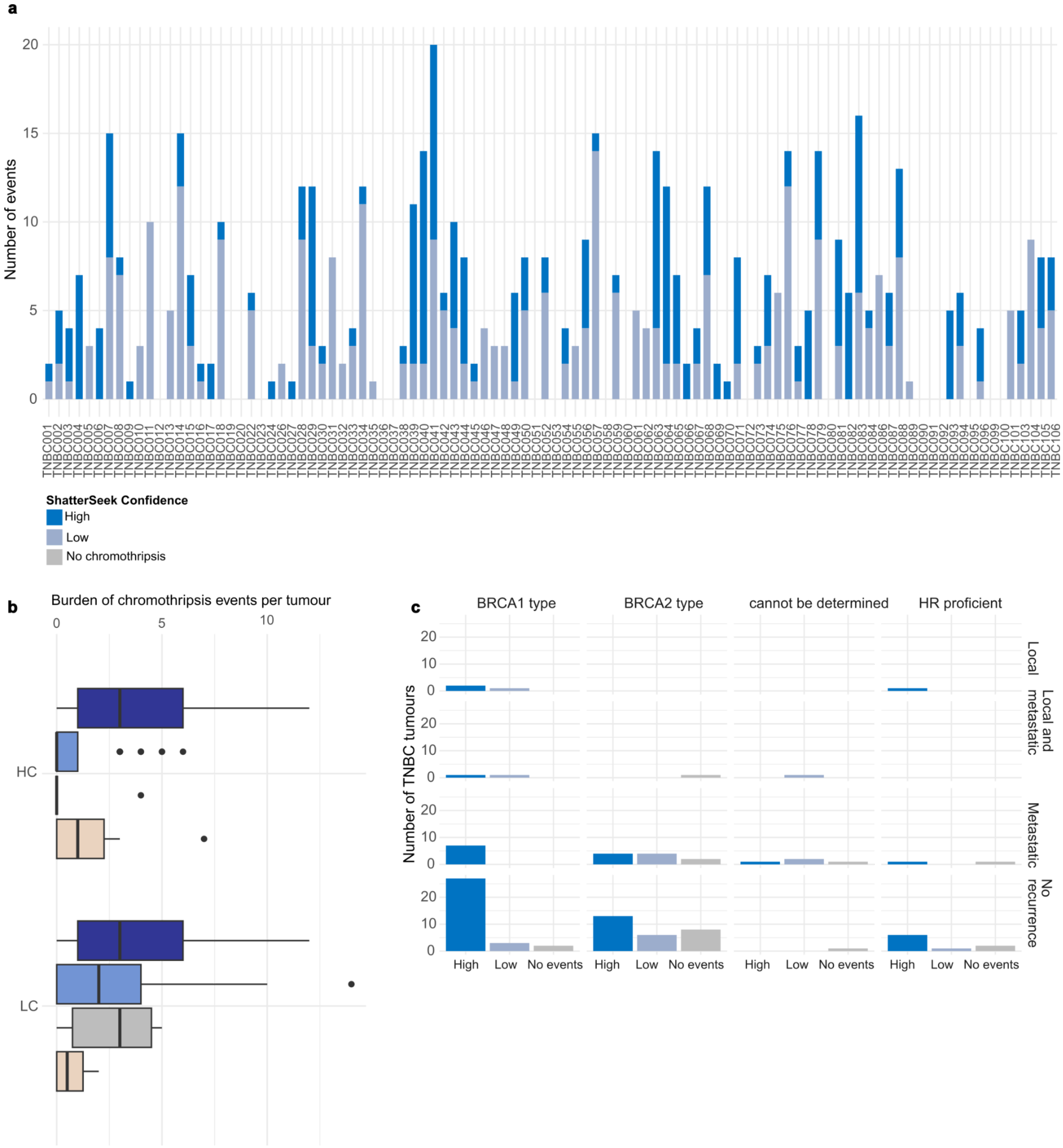


**Supplementary Fig. 7. Distribution of chromothripsis events in MODTNBC tumours.** (a) Chromothripsis burden, represented by the number of chromothripsis events, and equivalent to the number of chromosomes affected, as detected using ShatterSeek in WGS-sequenced tumour samples. (b) High confidence and low confidence events are differentially distributed between different HRD groups. (c) Distribution of detected chromothripsis events across tumours from different CHORD groups and recurrence types; ‘High’ encompasses tumours containing high and/or low confidence chromothripsis events, ‘Low’ indicates tumours containing only low confidence chromothripsis events.

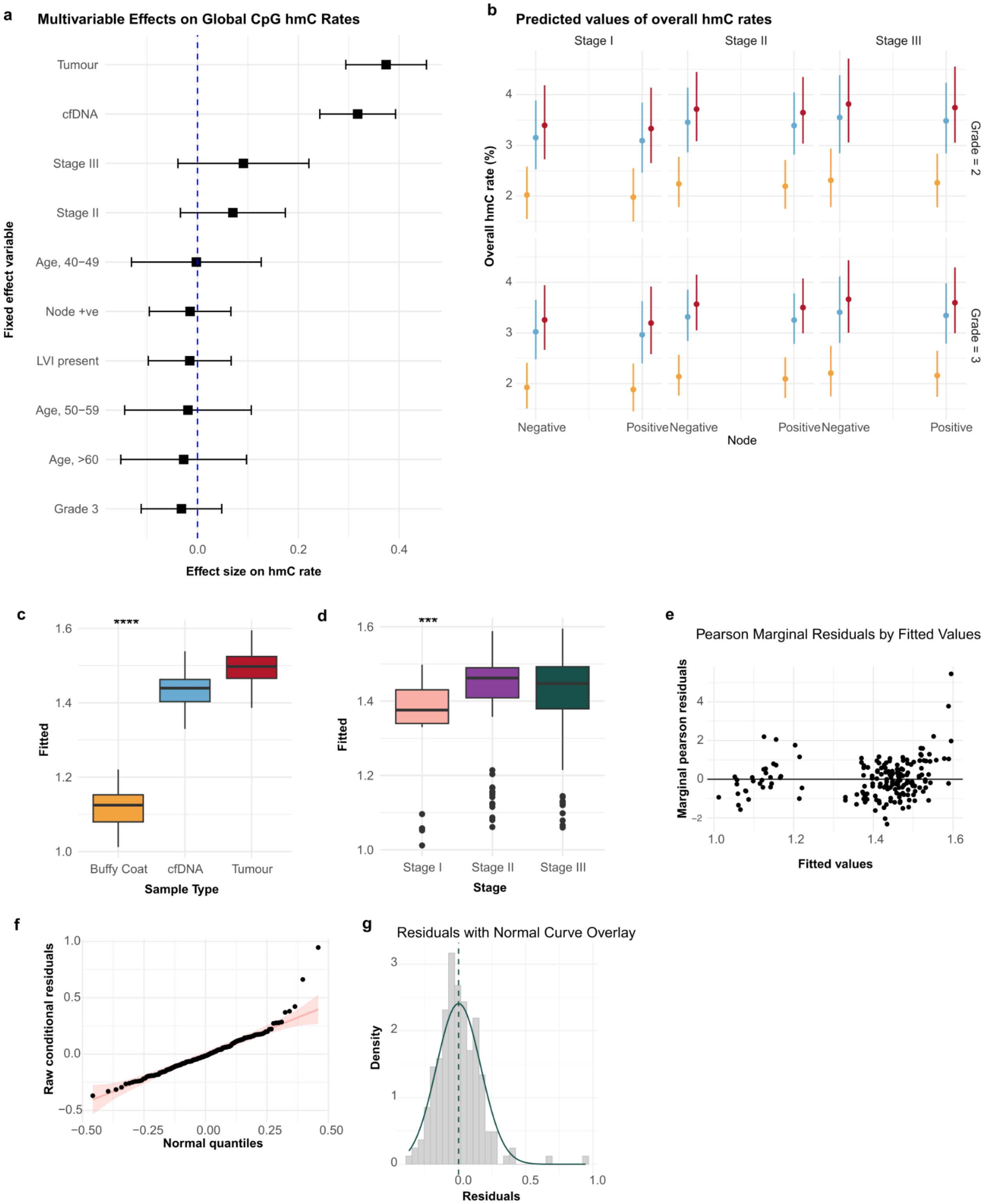


**Supplementary Fig. 8. Log-transformed overall autosomal 5hmC linear mixed effects model.** (a) Fixed effects of clinical variables on global 5hmC rates, derived from a binomial LMM. Central markers indicate point estimates, while whiskers represent the 95% confidence intervals. The vertical dashed line at effect size of 0 represents no effect, and whiskers that do not cross this line are statistically significant. (b) Model-predicted 5hmC rate by tumour stage, grade and node status. Points represent the marginal predicted values on the response scale calculated from the LMM, and are colour-coded by sample type. Error bars illustrate the 95% confidence intervals. The underlying model accounts for random intercepts clustered by subject. (c) Fitted hmC rate is significantly different between sample types. (d) Fitted hmC rate by tumour stage at time of diagnosis. Group differences were evaluated using the non-parametric Kruskal-Wallis test. (e) Model goodness-of-fit was assessed via plotting Pearson marginal residuals against fitted values. (f) The normality assumption for the conditional residuals was assessed using a normal quantile-quantile (Q-Q) plot. (g) The assumption of normality was visually inspected using a residual density histogram overlaid with a normal distribution curve.

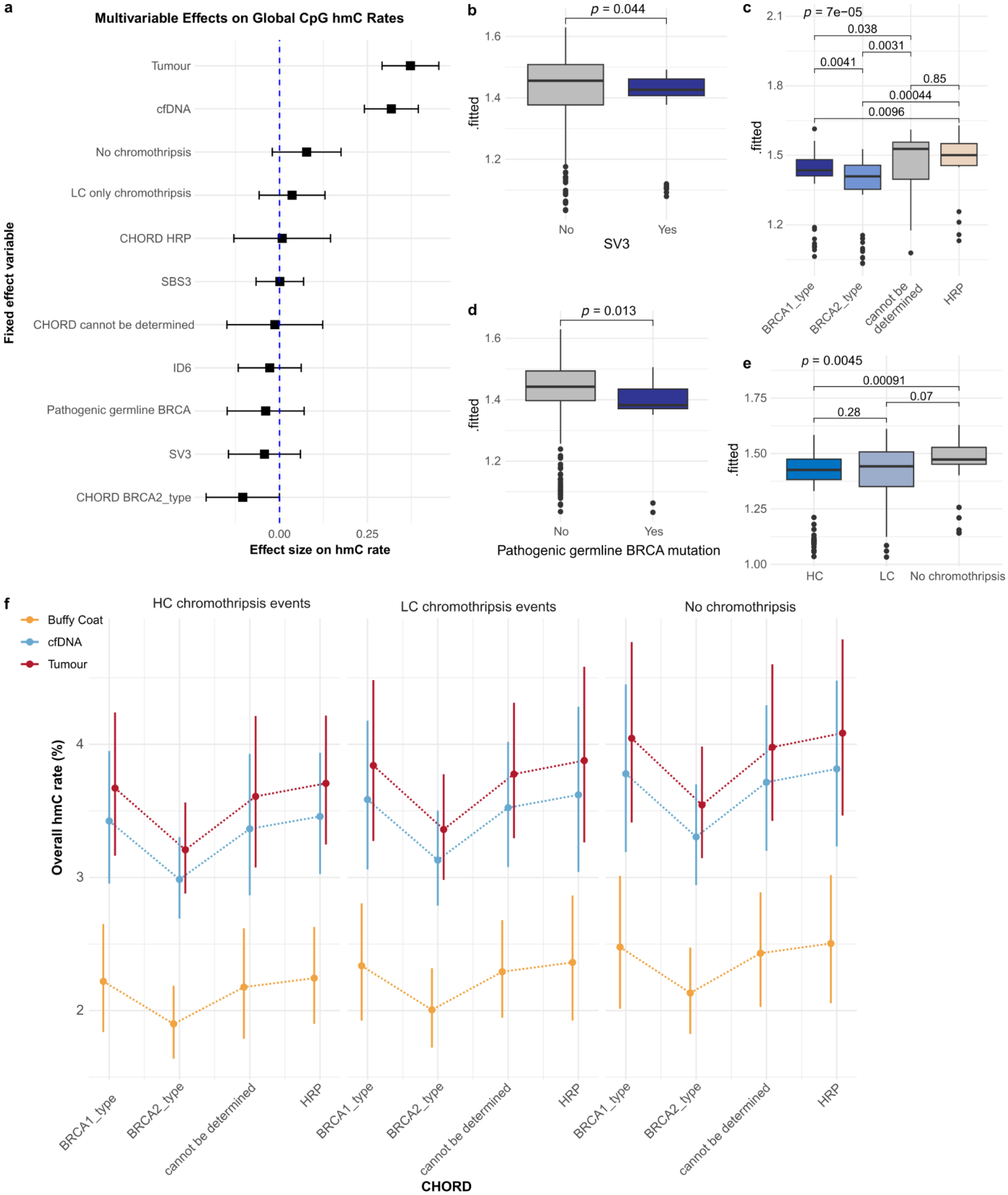


**Supplementary Fig. 9. Effects of tumour genomic subtypes on global 5hmC rates across sample types.** (a) Fixed effects of genomic and HRD-associated variables on global 5hmC rates, derived from a binomial LMM. Fitted hmC rate by (b) activity of SV3 in tumour sample, (c) CHORD classification, (d) presence of pathogenic germline BRCA mutation, and (e) chromothripsis presence and confidence. The global *p*-value was calculated using a Kruskal-Wallis test, and pairwise comparisons between were performed using Wilcoxon rank-sum tests, with exact $p$-values displayed above the brackets. (f) Model-fitted hmC rates in the three sample types across different HRD and chromothripsis tumour groups.

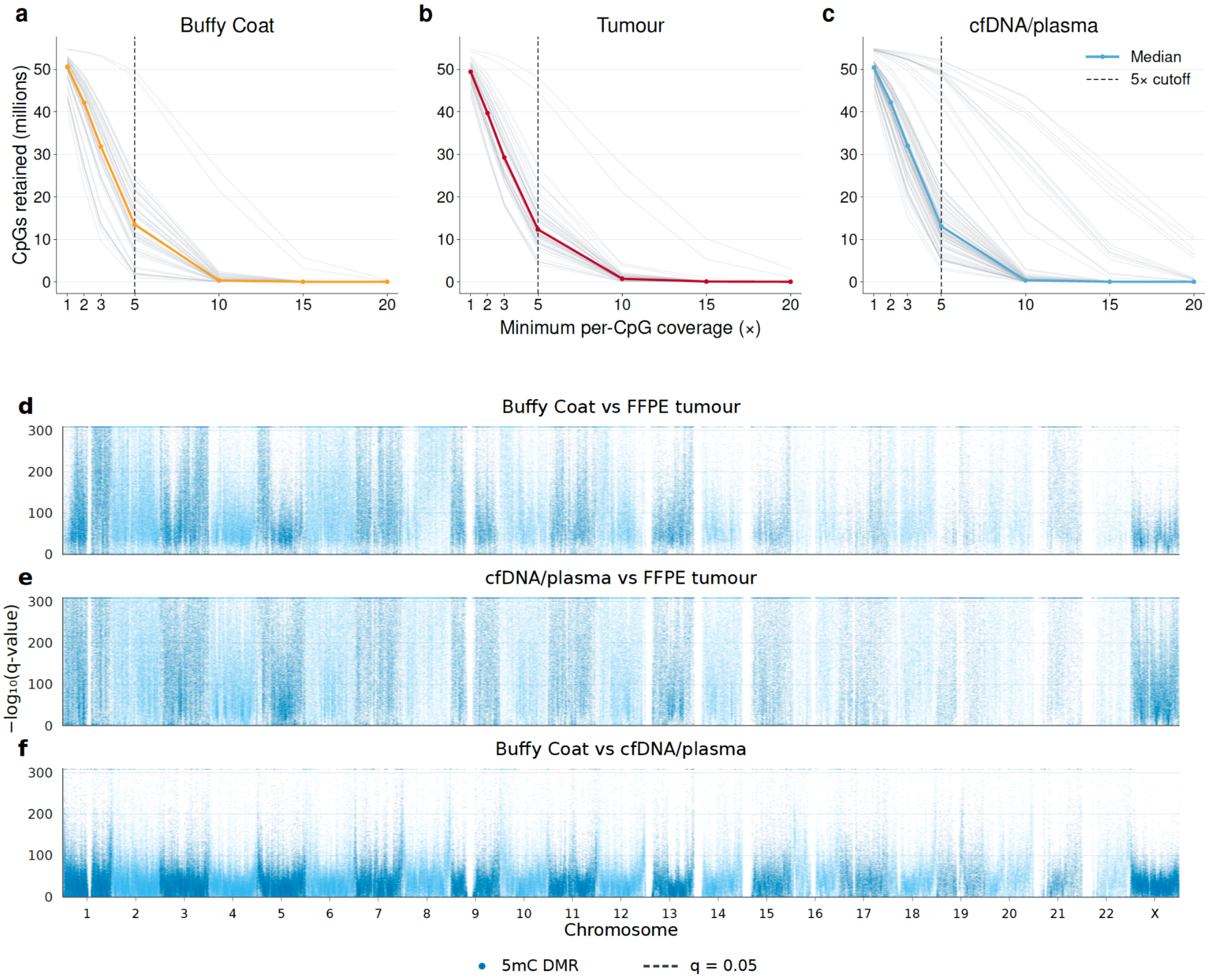


**Supplementary Fig. 10. CpG retention across sequencing coverage thresholds and genome-wide differential 5mC.** Number of CpGs retained at increasing minimum per-CpG coverage thresholds in (a) buffy coat, (b) FFPE tumour, and (c) plasma samples. Grey lines represent individual samples, and coloured lines indicate the median for each sample type. The vertical dashed line marks the 5× minimum per-CpG coverage cutoff used for downstream analysis. (d–f) Manhattan plots showing genome-wide differentially methylated regions (DMRs) across chromosomes 1–22 and X for (d) buffy coat versus FFPE tumour (447,299 DMRs), (e) plasma versus FFPE tumour (637,259 DMRs), and (f) buffy coat versus plasma (615,641 DMRs). Each point represents a DMR positioned at its genomic midpoint, with chromosomes displayed at equal widths along the x-axis. The y-axis shows $-\log_{10}$(q-value), with identical limits across panels. Alternating shades of blue distinguish successive chromosomes. The horizontal dashed line indicates $q = 0.05$ and appears near the baseline due to the shared y-axis scale. Extremely small q-values reach the numerical precision limit, resulting in a dense band of points at the upper boundary of the plots.

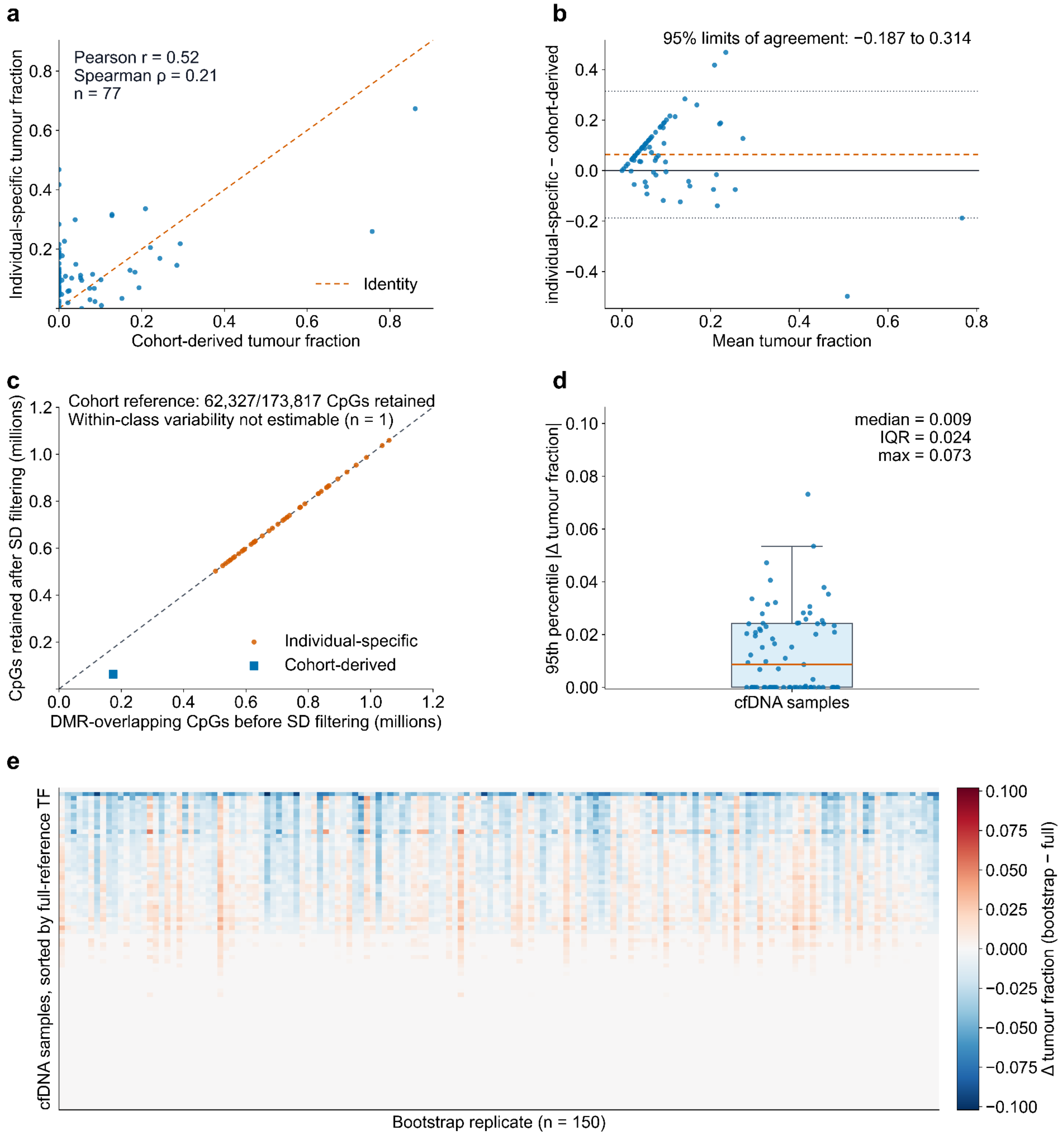


**Supplementary Fig. 11. Comparison of individual-specific and cohort-derived MOD-SQUARES reference strategies.** (a) Comparison of tumour-fraction estimates across 77 matched cfDNA samples. (b) Bland–Altman comparison showing the mean difference and 95% limits of agreement. (c) DMR-overlapping CpGs retained after SD $< 0.20$ filtering; within-class variability cannot be estimated for individual-specific references containing one specimen per class. (d) Distribution of the 95th-percentile absolute change in tumour fraction across 150 bootstrap-resampled cohort references for 77 cfDNA samples. Points represent individual samples. (e) Heatmap of tumour-fraction changes across 150 bootstrap-resampled references for

77 cfDNA samples, sorted by full-reference tumour fraction. Colours indicate the magnitude and direction of change.

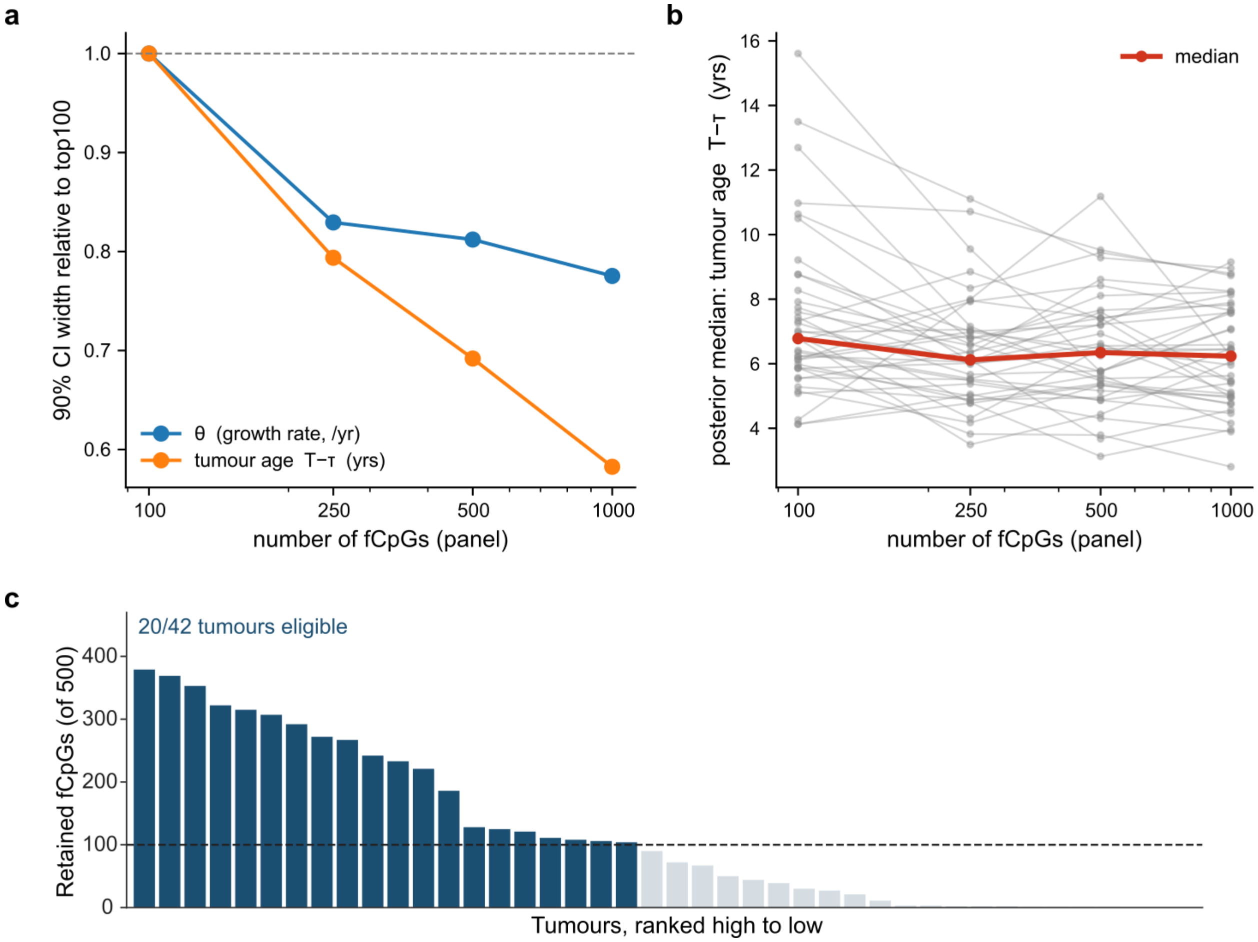



**Supplementary Fig. 12. Effect of fCpG panel size on EVOFLUx posterior precision and inferred tumour age.** Nested panels of 100, 250, 500 and 1,000 fCpGs were evaluated in TNBC tumours with completed inference at all panel sizes. Analyses preceded tumour-specific balanced-diploid filtering. (a) Median 90% posterior credible-interval width (5th–95th percentiles) for growth rate ($\theta$) and tumour age, normalized to the corresponding median width at 100 fCpGs (dashed line). (b) Posterior median tumour-age estimates for individual tumours (grey lines) and the cohort median (red line), which ranged from 6.1 to 6.8 years across panel sizes. (c) Number of fCpGs retained from the initial 500-site panel after balanced-diploid filtering in 42 high-purity tumours. Dark blue indicates the 20 included tumours ($\geq 100$ fCpGs; dashed threshold).
